# A Multimodal MRI Foundation Model Unifies Lifespan Brain Charts and Maps Clinical Deviations

**DOI:** 10.64898/2026.12.02.26369278

**Authors:** Ruiying Liu, Yaotian Wang, Dingyi Zhang, Xinliu Zhong, Jialu Liu, Adam E. Goldman-Yassen, Amy R. Mehollin-Ray, Emily S. Nichols, Emma G. Duerden, Fang-Cheng Yeh, Chuan Huang, Jonathan D. Posner, Ying Guo, Yun Wang

## Abstract

Structural and diffusion MRI capture complementary information about the brain, yet their lifespan charts remain separate. Using 97,236 scans from 34,641 participants across 71 datasets spanning 19 gestational weeks to 100 years, we developed NeuroLS, a self-supervised multimodal foundation model for harmonized segmentation of T1-weighted, T2-weighted and diffusion-derived images. NeuroLS extends diffusion charting into fetal life, mapping regional volumes, fractional anisotropy (FA) and mean diffusivity (MD) onto comparable age- and sex-specific trajectories. Prenatally, the white matter volume (WMV) and MD landmarks were temporally indistinguishable and preceded the FA minimum by 3.3 weeks. Postnatally, a robust WMV-FA-MD sequence spanned 26.7 years. From fetal malformations to Alzheimer’s disease, multimodal profiles varied by anatomy, direction and domain. Four of ten multimodal cohorts showed significant diffusion-derived deviation despite nonsignificant global volume deviation; combined structural-diffusion indices were significant in all ten. NeuroLS provides a fetal-to-aging reference revealing where and how brains diverge from expected trajectories.

## Introduction

Human brain development and aging unfold along continuous, nonlinear trajectories from gestation through late life. Structural magnetic resonance imaging (MRI) quantifies macrostructural anatomy, whereas diffusion MRI provides complementary measurement sensitive to tissue properties in vivo^1^. Normative modeling translates these measurements into age- and sex-specific centile scores, positioning each scan relative to a healthy reference distribution. For characterizing clinical variation, however, these scores are most informative when read as multimodal profiles that show where deviations occur, in which direction, whether they involve structural measures, diffusion-derived measures, or both, and, when longitudinal data are available, how they evolve over time.

Existing brain charts can answer only some of these questions. Landmark lifespan charts defined reference trajectories for global and regional morphometry and quantified atypical structure across clinical cohorts^2-5^. Recent white matter brain charts extended this paradigm to tract-specific microstructural and macrostructural features, largely from birth to late adulthood^6-9^. Multimodal normative studies have also combined structural and diffusion measurements, but within selected cohorts and age ranges^10,11^. Because these resources use different anatomical units and processing pipelines, their outputs are difficult to interpret as components of a common measurement system. Prenatal coverage is also uneven: morphometric charts include fetal observations, and fetal-specific studies provide regional references^12^, but diffusion references rarely connect fetal measurements into postnatal trajectories. A large-scale framework linking fetal and postnatal MRI while placing structural and diffusion measurements on comparable lifespan centile scales therefore remains lacking.

Building such a framework requires consistent measurements despite marked variations in brain size, anatomy, and MRI contrast across life. Most segmentation pipelines are tailored to specific life stages or image contrasts and cannot provide a harmonized measurement protocol from fetal and neonatal imaging through childhood, adulthood, and aging^13-23^. Variation among scanners, sites, and acquisition protocols introduces further heterogeneity. Application to small clinical cohorts poses a further challenge: study-specific alignment of existing brain charts has been validated mainly in datasets exceeding 100 scans^2^, a scale often unavailable for fetal, neonatal, and other uncommon conditions. Self-supervised multimodal foundation models offer a route to shared representations across these sources of heterogeneity^24-26^, but whether they can generate sufficiently consistent measurements to support a common fetal-to-aging reference remains unknown.

Here, we developed NeuroLS (**Neuro**imaging multimodal **L**ife**S**pan), a self-supervised multimodal foundation model for lifespan brain MRI and used it to construct a normative multimodal framework spanning 19 gestational weeks to 100 years. The study included 97,236 quality-controlled MRI acquisitions from 34,641 participants across 72 datasets, integrating T1-weighted, T2-weighted, fractional anisotropy (FA), and mean diffusivity (MD) images. Following supervised adaptation, NeuroLS applies a harmonized regional segmentation protocol, enabling corresponding macrostructural and diffusion-derived measurements within a shared anatomical space. We integrated recalibrated macrostructural brain charts with directly modeled diffusion trajectories on comparable age- and sex-specific centile scales. This common reference revealed distinct prenatal and postnatal relationships among structural and diffusion landmarks and showed that clinical deviation profiles varied in anatomical distribution, direction, and measurement domain across cohorts spanning fetal malformations to Alzheimer’s disease. Exploratory longitudinal profiles and normative deviation indices provided complementary temporal and aggregate summaries of these deviations. Together, NeuroLS unifies separate brain references into one fetal-to-aging multimodal framework for mapping where and how individual brains diverge from expected trajectories and, with longitudinal data, how those deviations change over time.

## Results

### A Multimodal Brain MRI Foundation Model Spans the Lifespan

We assembled a large-scale multimodal brain MRI resource from **34**,**641** participants across **71** multisite datasets worldwide, yielding **97**,**236** quality-controlled T1-weighted, T2-weighted and diffusion-weighted images, spanning the full lifespan from fetal development to late adulthood (19 gestational weeks to 100 years of age; ***Fig. 1a***). Data were acquired on General Electric, Philips and Siemens scanners, with field strengths ranging from 1.5 T to 3.0 T. Uniquely, this dataset includes **1**,**667** fetal participants from six independent cohorts, with **356** fetal diffusion-weighted scans — to our knowledge, the largest rigorously quality-controlled multimodal fetal MRI dataset to date. More detailed information on the datasets can be found in ***Methods 1*** and ***Table S1***.

**Fig. 1.**
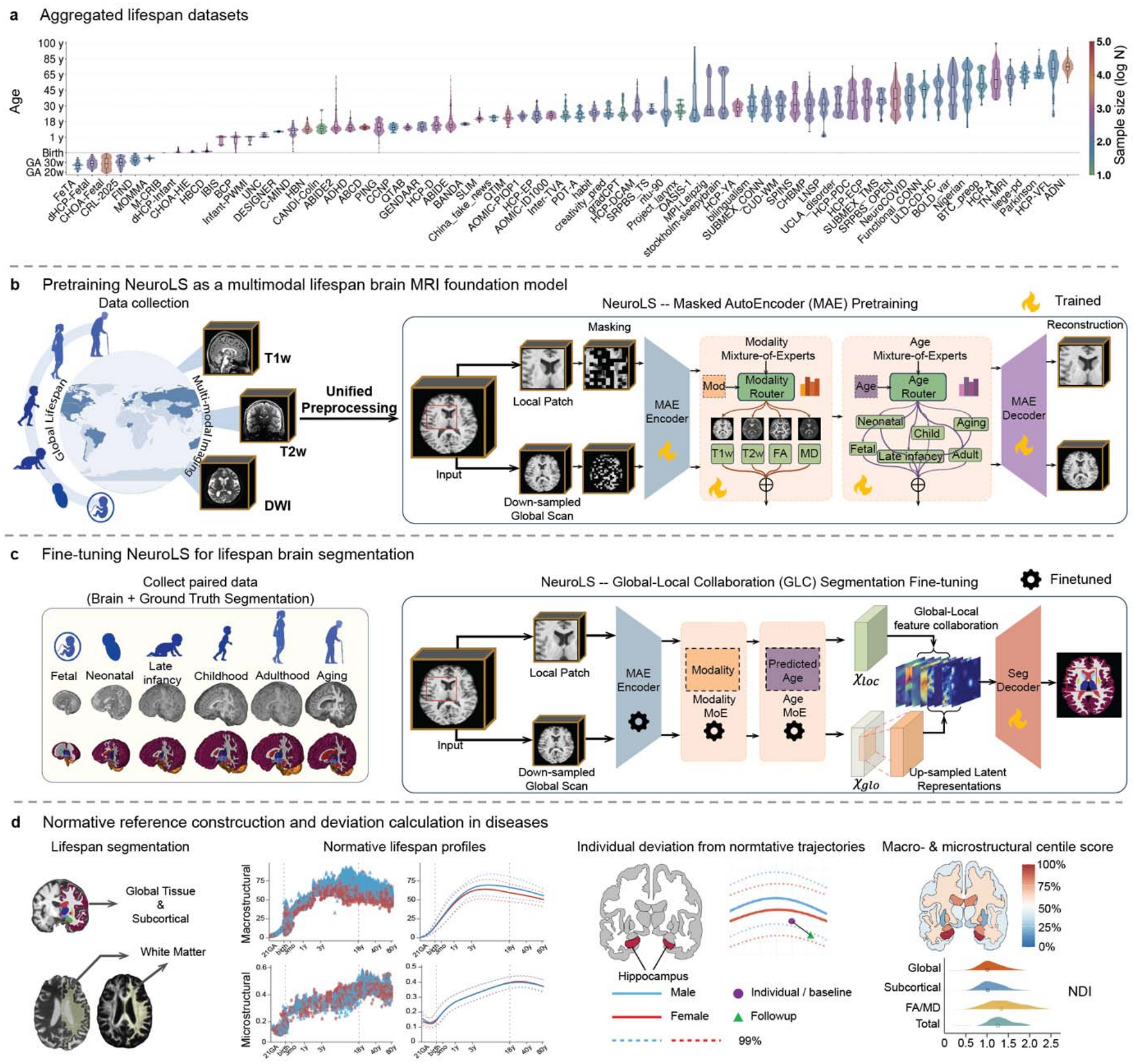
Generating macro- and microstructural brain charts across the human lifespan.□. **a)** T1-weighted, T2-weighted, and diffusion MRI data were aggregated from 71 multisite datasets, comprising 97,236 quality-controlled scans from 34,641 participants spanning 19 gestational weeks to 100 years of age. Box–violin plots show the age distribution within each study, with the vertical extent reflecting the study’s age range and the violin width indicating the density of observations across ages. Boxplots show the interquartile range, median, and minimum-to-maximum range. Color indicates relative study sample size, scaled using the natural logarithm for visualization. Dataset demographics are provided in ***Table S1*. b**,**c)** Overview of the NeuroLS training framework as a multimodal lifespan brain MRI foundation model. **b)** NeuroLS was pretrained on a subset of 81,852 multimodal scans from the full set of 97,236 quality-controlled scans (***Table S2***) using a unified preprocessing pipeline and masked autoencoding, as detailed in ***Methods 2*** and ***3***. Pretraining used local high-resolution and global downsampled masked views to jointly learn regional tissue detail and whole-brain organization. Modality- and age-specific branches accounted for contrast differences among T1-weighted, T2-weighted, and diffusion MRI and for anatomical variation across fetal, neonatal (<3 months), late-infancy (3 months–2 years), childhood (2–18 years), adulthood (18–65 years), and aging (>65 years) stages. **c)** For downstream segmentation, the pretrained NeuroLS backbone was fine-tuned on paired MRI and annotation data harmonized to a 14-label anatomical framework spanning fetal development to aging, as summarized in ***Table S3***, including cortical gray matter, cerebral white matter, ventricles, cerebellar cortex, cerebellar white matter, brainstem, ventral diencephalon (ventral DC), amygdala, hippocampus, caudate, putamen, pallidum, thalamus, and accumbens. The same preprocessing pipeline was used for pretraining and fine-tuning, while the MAE-pretrained encoder and age- and modality-aware components were retained to support variation across lifespan stages and MRI contrasts. A global–local collaboration module integrated whole-brain context with fine-scale anatomical features during segmentation, as described in ***Method 3***. **d)** NeuroLS-derived segmentations were used to quantify macrostructural brain volumes and diffusion-derived microstructural measures in healthy reference datasets listed in ***Table S4***, forming normative multimodal lifespan brain charts. Individual clinical scans, including repeated longitudinal scans, were then processed to characterize subject- and study-specific patterns relative to the normative references; these cohorts are summarized in ***Table S5***. Age- and sex-specific centile scores were subsequently estimated and integrated across measures to generate an individualized multimodal normative deviation index (NDI). More detailed demographic information is provided in ***Supplementary Data I***.

To learn a lifespan-generalizable representation of human brain MRI, we developed **NeuroLS**, a foundation model for multimodal N**euro**imaging across the human **L**ife**S**pan, based on a masked autoencoder^27^ (MAE) self-supervised objective. NeuroLS was pretrained on a subset of **81**,**852** multimodal scans from the **97**,**236** quality-controlled scans, including T1-weighted, T2-weighted, and diffusion MRI profiles (***Fig. 1b*** and ***Table S2***). Before pretraining, all raw scans underwent a unified preprocessing workflow (see ***Methods 2*** for details) to reduce non-biological variability across datasets and standardize spatial resolution, orientation and intensity characteristics across modalities.

During this MAE pretraining phase, the model received partially masked 3D neuroanatomical volumes and was optimized to reconstruct the missing anatomical information. To capture brain features across multiple spatial scales, we used two complementary masking strategies: a localized patch-level masking scheme designed to learn fine-scale anatomical and tissue-contrast features, and a downsampled global-view masking scheme optimized to preserve whole-brain macrostructural context^18^. To accommodate variation in MRI modalities and age-dependent brain anatomy, the model incorporated modality-specific and age-stratified pathways^28^. The modality-specific modules adapted the representation to distinct tissue contrasts across T1-weighted, T2-weighted, and diffusion-derived signals, whereas the age-stratified modules were explicitly optimized to accommodate the unique anatomical phenotypes characteristic of the fetal, neonatal, infant, pediatric, adult, and older-adult brain based on chronological age. By separating contrast-related and age-related sources of variation, the resulting encoder provides a common representation space for subsequent segmentation (***Fig. 1c***), normative brain charting, and clinical deviation analysis (***Fig. 1d***). Details of the model architecture and experimental settings are provided in ***Methods 3, Table S6***, and ***SI S2***.

### NeuroLS Provides Accurate Segmentation and Consistent Regional Measurement Across Ages, Modalities, and Sites

We next used brain segmentation as an anatomical benchmark to evaluate whether our pretrained multimodal lifespan model could provide consistent regional measurements across development and aging, as well as across MRI modalities. Because subsequent normative charts depend on reliable regional measurements, segmentation performance provided a direct test of whether the model could support a shared anatomical measurement space. We therefore adapted the pretrained model for supervised segmentation and evaluated its performance across life stages, imaging modalities, and acquisition sites.

We adapted the pretrained model for supervised segmentation using curated manual anatomical labels spanning six developmental and aging stages, together with additional unlabeled scans for self-supervised adaptation. A total of **366** labeled scans were divided into supervised fine-tuning, validation, and held-out evaluation sets with no subject-level overlap, while additional independent cohorts were reserved for external testing where available. These annotations were harmonized into a unified 14-label segmentation protocol covering major tissue compartments and subcortical structures, including cortical gray matter, cerebral white matter, ventricles, cerebellar cortex, cerebellar white matter, brainstem, ventral diencephalon (ventral DC), amygdala, hippocampus, caudate, putamen, pallidum, thalamus, and accumbens. All scans followed the same unified preprocessing workflow used during pretraining, ensuring consistency between self-supervised representation learning and supervised segmentation fine-tuning. The segmentation adaptation retained the MAE-pretrained encoder as the shared feature backbone and incorporated age- and modality-aware components to accommodate anatomical variation and image contrast across the lifespan. Details of annotated datasets, manual correction procedures, label harmonization, and training-validation-test splits are provided in ***Methods 1*** and ***Table S3***. Model architecture and training settings are summarized in ***Methods 3, Extended Data Fig. 1, Fig. S1, Tables S6-S9***, and ***SI. S2-S3***.

To evaluate segmentation performance, we compared NeuroLS against five state-of-the-art (SOTA) methods including FreeSurfer^16,17^, FastSurfer^14,15^, SynthSeg^19,20^, BrainParc^13^ and nnU-Net^22,29^, using the held-out test sets spanning six developmental stages. Each method was assessed within its applicable input domain, and outputs were mapped to the common 14-label protocol when possible. Representative native-space segmentations from one held-out test subject at each developmental stage are shown in ***Fig. 2a*** and ***Figs. S2-S7***, with results summarized across anatomical structures in ***Fig. 2b, Extended Data Fig. 2***, and ***Tables S10***. External testing on CRL-2025, M-CRIB, and ADNI supported stable out-of-domain performance (***Extended Data Fig. 3***; ***Figs. S8-S10***; ***Tables S11***). Across the evaluated benchmarks, NeuroLS achieved the highest overall mean Dice and NSD values, reaching 0.89 and 0.94, respectively. While FastSurfer, BrainParc, and nnU-Net demonstrated competitive accuracy in mature adult data, their architectural generalizability was constrained by age-related anatomical boundaries; specifically, FastSurfer was not applicable to fetal and infant cohorts, and BrainParc was not applicable to fetal MRI. Conversely, tools with broader domain applicability, such as SynthSeg and FreeSurfer, exhibited lower overall fidelity when subjected to the extreme contrast and structural variations characterizing the youngest and oldest cohorts.

**Fig. 2.**
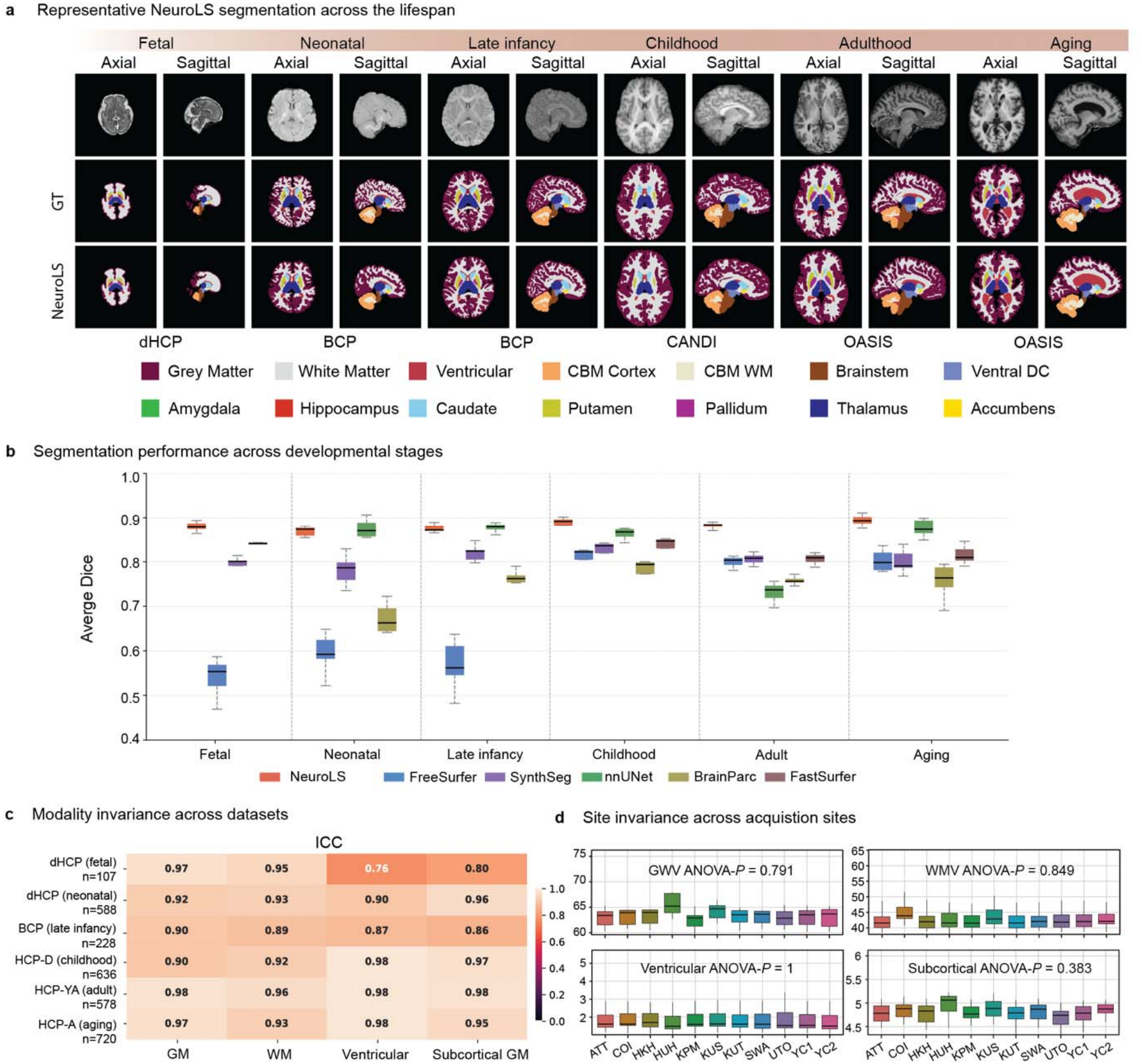
Benchmarking NeuroLS segmentation accuracy, cross-modality consistency, and cross-site reliability across the lifespan. **a)** Visualization of in-domain NeuroLS segmentation performance across fetal, neonatal, late-infancy, childhood, adult and aging stages. Representative native-space axial and sagittal views from one held-out test subject at each stage show the input MRI, ground-truth annotation and corresponding NeuroLS prediction using the harmonized 14-label anatomical protocol defined in ***Fig. 1c***. Additional representative results are provided in ***Figs. S2–S7*. b)** In-domain segmentation performance of NeuroLS compared with FreeSurfer, FastSurfer, SynthSeg, BrainParc and nnU-Net using the testing split for each developmental stage. Each method was evaluated within its applicable input domain, and outputs were mapped to the common 14-label protocol when possible. FastSurfer was not evaluated in the fetal, neonatal or late-infancy cohorts, and BrainParc was not evaluated in the fetal cohort because these methods were not applicable to those developmental stages. Box plots summarize Dice scores across anatomical labels for each method and cohort. Detailed quantitative results, including Dice and normalized surface Dice scores, are reported in ***Extend Data Fig. 2*** and ***Table S10*. c)** Cross-modality consistency was evaluated using a two-way random-effects intraclass correlation coefficient (ICC), with subjects and modalities treated as random effects, across the unregistered T1-weighted, T2-weighted, FA, and MD images, which were processed independently, for cortical gray matter, cerebral white matter, ventricular volume, and total subcortical gray matter. Analyses included fetal dHCP, neonatal dHCP (<3 months), late-infancy BCP (3 months–2 years), childhood HCP-D (2–18 years), adulthood HCP-YA (18–65 years), and aging HCP-A (>65 years) cohorts. ICC values below 0.50, 0.50–0.75, 0.75–0.90, and above 0.90 indicate poor, moderate, good, and excellent reliability, respectively. **d)** Cross-site reliability was evaluated using the SRPBS-TS traveling-subject dataset, which included nine participants and 97 scans acquired across 11 imaging site-scanners. Box plots show NeuroLS-derived gray matter, white matter, ventricular and total subcortical gray matter volumes across sites, and ANOVA tested for site effects in each measure. No significant site and scanner effects were detected for the four evaluated compartments (all *P* > 0.05).

We next assessed cross-modality agreement using independently processed, unregistered T1-weighted, T2-weighted, FA, and MD acquisitions from six multimodal cohorts (***Fig. 2c***). Agreement for cortical gray matter, cerebral white matter, ventricular, and total subcortical gray matter measurements was quantified using ICC(2,1), a two-way random-effects, absolute-agreement, single-measure intraclass correlation coefficient. The mean compartment-level ICCs were 0.87, 0.93, 0.88, 0.94, 0.97, and 0.96 across the fetal, neonatal, late-infancy, childhood, adulthood, and aging stages, respectively. Following the reliability thresholds of Koo and Li^30^, cross-modality agreement was generally high, although fetal ventricular and subcortical estimates were lower (0.76 [95% CI, 0.68 - 0.83] and 0.80 [0.63 - 0.89]), indicating moderate-to-good reliability when uncertainty was considered.

Finally, we evaluated agreement across sites and scanners using 97 unique participant-site observations from nine SRPBS-TS participants across 11 site-scanner configurations, encompassing 3T systems from three manufacturers and seven scanner models (***Fig. 2d***). We assessed NeuroLS-derived volumes of cortical gray matter, cerebral white matter, ventricles, and total subcortical gray matter. Single-measure absolute-agreement ICCs from crossed random-effects models ranged from 0.891 to 0.994, while median within-participant coefficients of variation ranged from 1.4% to 3.7%. These findings support the reproducibility of NeuroLS-derived measurements across heterogeneous scanner configurations.

Together, held-out, external, cross-modality, and traveling-subject benchmarks supported a shared anatomical measurement space across the evaluated life stages, modalities, and sites, with lower agreement in fetal diffusion MRI defining the current boundary of performance. This space underpins the matched regional volume, FA, and MD measurements used in the subsequent normative and clinical analyses.

### A Common Lifespan Reference Reveals Distinct Structural and Diffusion Timelines

Using **82**,**044** T1-weighted, T2-weighted, and diffusion MRI scans from **26**,**618** healthy participants, we constructed age- and sex-specific normative lifespan profiles from mid-gestation through late adulthood (***Table S4; Fig. 3; Extended Data Figs 4***,***5***). NeuroLS-derived 14 structural measures were placed in a common reference by recalibrating established charts where available and by directly fitting reference trajectories for measures without published curves; white matter FA and MD trajectories were modeled directly with acquisition site included (***Methods 4***). For timing comparisons, the separately fitted median curves were evaluated on a common postconceptional-age axis. Female and male curves were averaged pointwise for descriptive summaries.

**Fig. 3.**
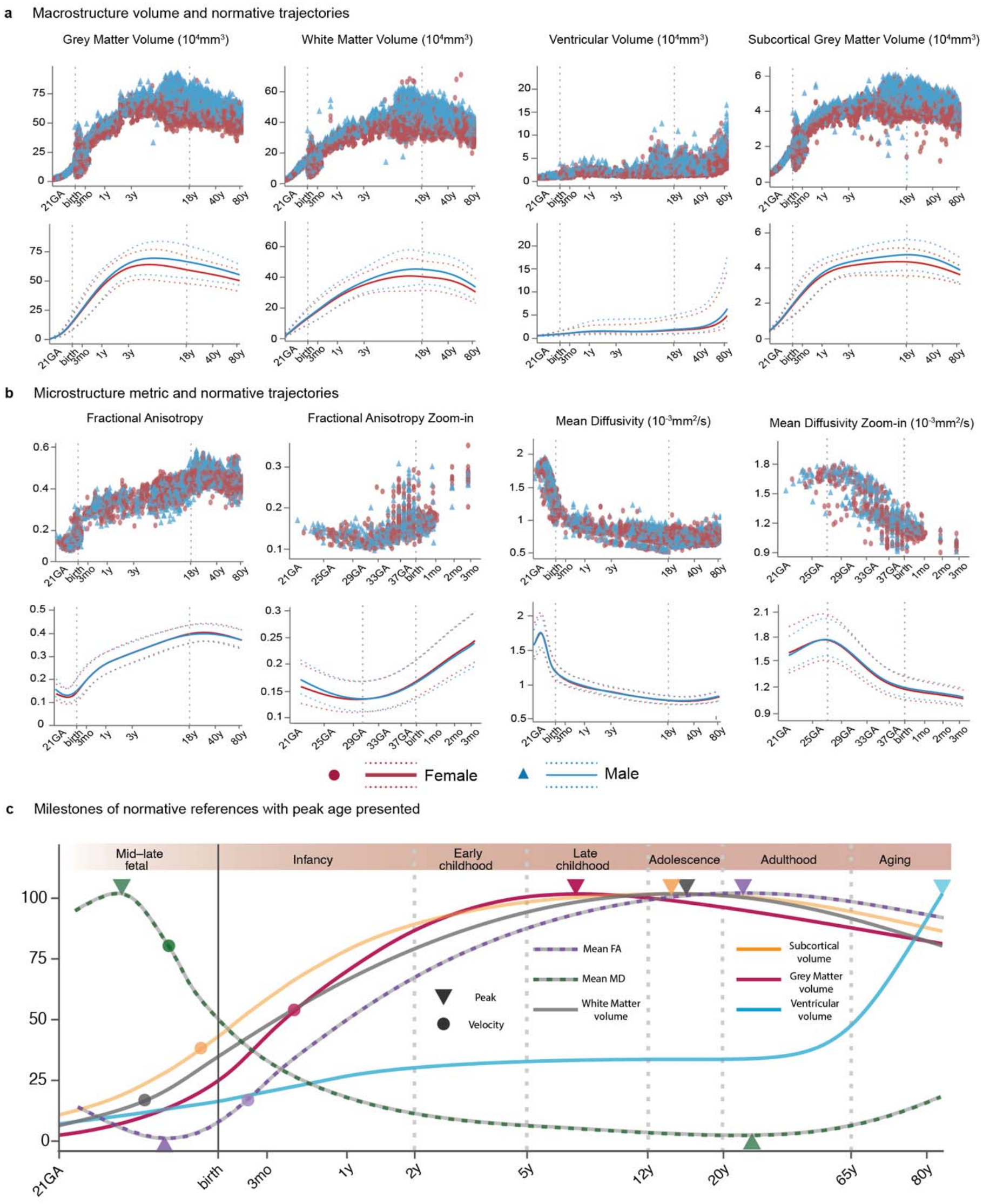
Normative references of brain macrostructural and microstructural measures and their lifespan milestones. Normative trajectories were constructed using 82,044 scans from 26,618 healthy participants. **a**,**b)** Raw observations and normative trajectories from the healthy reference datasets (***Table S4***) illustrate the lifespan distributions of macrostructural brain volumes and diffusion-derived microstructural measures, with females shown in red and males in blue. **a)** Macrostructural measures include cortical gray matter volume, cerebral white matter volume, ventricular volume and total subcortical gray matter volume. **b)** Microstructural measures include mean white matter FA and MD. Insets enlarge the fetal and early postnatal period up to 3 months of age to highlight rapid microstructural changes during early development. Normative trajectories were estimated using generalized additive models for location, scale and shape (GAMLSS) with location–scale calibration in ***Method 4***; solid lines indicate the median trajectories and dotted lines the 1st and 99th centiles. The resulting median trajectories, together with the 50% and 99% centile bands, are provided in ***Extended Data Fig. 4*. c)** Graphical summary of lifespan milestones derived from the median trajectories of global macrostructural and microstructural measures, including cortical gray matter, cerebral white matter, total subcortical gray matter and ventricular volumes, together with mean white matter FA and MD. Peak age was defined as the age at which each median trajectory reached its maximum or minimum value. Triangles indicate fitted maxima or minima, and circles indicate the age of maximum (peak) growth rate, defined as the maximum of the first derivative of the median trajectory. Age was log-transformed for visualization. Ventricular volume did not exhibit an interior maximum within the modeled age range; its end-of-range value should not be interpreted as a biological peak. Region-specific lifespan milestones are shown in ***Extended Data Fig. 5***.

The structural trajectories reproduced the broad developmental sequence reported by previous lifespan charts^2-5^. In the pointwise average of the female and male curves, gray matter volume reached its fitted maximum at 6.5 years, followed by white matter volume (WMV) at 14.08 years; the WMV maximum occurred earlier in females than males (12.7 versus 15.3 years). Subcortical developmental landmarks were asynchronous, with fitted maxima ranging from 5.65 years for the caudate to 30.73 years for the hippocampus. Ventricular volume showed no clear maximum and continued to increase into late life. Peak growth rates occurred prenatally for WMV and during early infancy for most other global volumes (***Fig.3a,c and SI S5.1***).

Mean white matter FA and MD followed nonlinear trajectories with distinct fetal and adult turning points. During fetal development, MD reached a maximum at 26.83 gestational weeks, followed by an FA minimum at 30.09 weeks. Following these fetal turning points, FA increased to an adult maximum at 28.55 years then declined, whereas MD decreased to an adult minimum at 40.82 years and then increased (***Fig. 3b,c and SI S5.2)***. These patterns were broadly consistent with previous fetal diffusion observations and postnatal lifespan charts^6,8^, but were captured here within a single reference spanning mid-gestation to late adulthood.

Aligning structural and diffusion trajectories on a common age axis allowed direct comparison of their landmark timing. Across 1,000 stratified participant-cluster bootstrap replicates, the sex-averaged WMV log postconception-age-slope maximum occurred at 26.79 gestational weeks (95% CI [25.56, 28.05]), close to the MD maximum at 26.83 weeks. No clear temporal separation was detected between the two landmarks (95% CI [−1.49, 1.22] weeks). The FA minimum followed at 30.09 weeks, 3.30 weeks after the WMV landmark (95% CI [1.93, 4.58] weeks), and 3.27 weeks after the MD maximum (95% CI [2.47, 4.02] weeks). Postnatally, the WMV maximum preceded the FA maximum by 14.46 years (95% CI [12.81, 17.05] years), which preceded the MD minimum by a further 12.28 years (95% CI [4.45, 17.05]); the total WMV-to-MD interval was 26.74 years (95% CI [18.53, 31.39] years). The fetal MD-FA and postnatal WMV-FA-MD orderings were retained in all 1,000 replicates for the female, male and pointwise sex-averaged trajectories. Thus, by placing structural and diffusion trajectories on a common lifespan axis, NeuroLS reveals a developmental shift in their relative timing: **WMV, MD and FA landmarks cluster within a narrow fetal window, whereas their postnatal extrema unfold sequentially across more than two decades**.

### Clinical Cohorts Show Distinct Multimodal Deviation Profiles

To determine where clinical deviations were concentrated across the clinical spectrum, we projected scans onto age- and sex-specific trajectories (***Fig. 4a; Table S5***). NeuroLS-derived volumes were mapped directly, whereas FA and MD were adjusted for site effects before mapping (***Fig. 4b,c***). Each measurement was expressed as a centile score, with 0.5 denoting the normative median for a given age and sex; values approaching 0 or 1 indicated increasingly extreme deviations. Unless otherwise specified, the paired values below are female/male cohort-median centile scores, not two values from the same scan. Cohorts not stratified by sex are reported as a single pooled median. Details of the centile score calculation are provided in ***Methods 5***, and full subject-level projections are shown in ***Supplementary Data IV*** and ***Figs. S11-S20***.

**Fig. 4.**
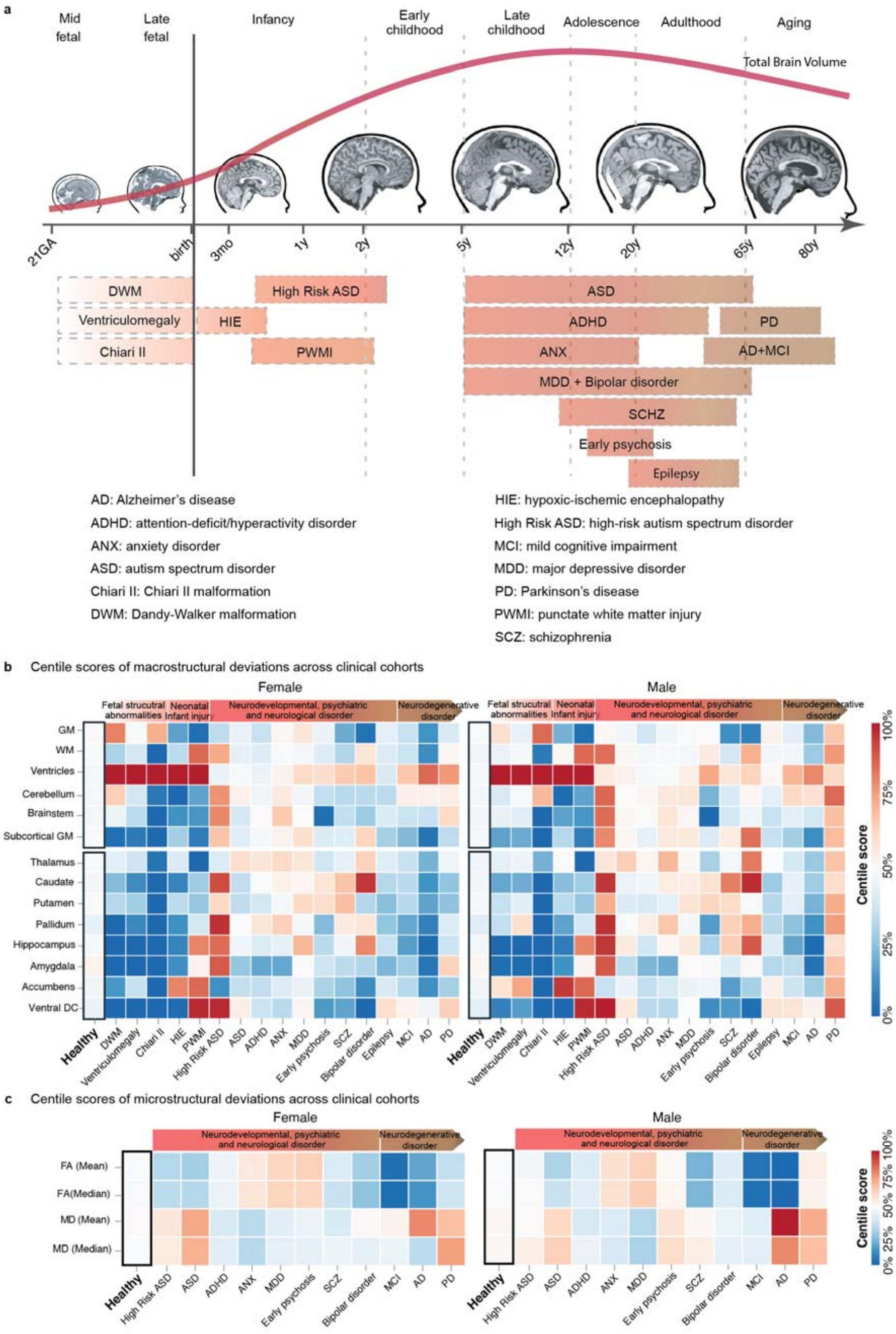
Mapping clinical brain deviations onto normative multimodal lifespan charts. **a)** Lifespan distribution of the clinical cohorts evaluated in this study. The upper panel shows the expected trajectory of total brain volume from mid-fetal life to aging, alongside representative brain images across developmental stages. The lower panel indicates the approximate age ranges covered by each clinical cohort, including fetal structural abnormalities (DWM, ventriculomegaly and Chiari II), neonatal and infant brain injury (HIE and PWMI), neurodevelopmental and psychiatric disorders (high-risk ASD, ASD, ADHD, ANX, MDD, EP, SCZ and bipolar disorder), neurological disorders (epilepsy), and neurodegenerative disorders (MCI, AD and PD). **b)** Macrostructural deviations were summarized as centile scores across clinical cohorts, including global tissue compartments and regional volumes: cortical gray matter, cerebral white matter, ventricles, cerebellum, brainstem, total subcortical gray matter, thalamus, caudate, putamen, pallidum, hippocampus, amygdala, accumbens and ventral diencephalon. **c)** Microstructural deviations were summarized as centile scores across clinical cohorts, including mean and median white matter FA and MD. For each clinical scan, age- and sex-specific centile scores were derived to quantify macrostructural and microstructural deviations from the healthy lifespan references. For **b**,**c**, each heatmap cell represents the cohort-median age- and sex-specific centile score, computed relative to the expected normative reference. Female and male medians are shown separately where available; cohorts not stratified by sex are represented by a single pooled median. Centiles are displayed on a 0–100% scale. The healthy control reference is indicated by the black boxed column. Color intensity reflects the magnitude and direction of deviation from the normative median centile, with white indicating values near the 50^th^ centile, blue indicating lower centile values and red indicating higher centile values. Full subject-level projections are provided in ***Figs. S11–S20*** and ***Supplementary Data IV***. Abbreviations: DWM, Dandy–Walker malformation; HIE, hypoxic–ischemic encephalopathy; PWMI, periventricular white matter injury; ASD, autism spectrum disorder; ADHD, attention-deficit/hyperactivity disorder; ANX, anxiety disorder; MDD, major depressive disorder; SCZ, schizophrenia; MCI, mild cognitive impairment; AD, Alzheimer’s disease; PD, Parkinson’s disease.

Fetal malformations showed broad profiles that extended beyond their defining anatomical abnormalities. Ventricular centiles reached the upper bound in ventriculomegaly, Dandy-Walker malformation, and Chiari II (0.995/0.995 in each cohort). Beyond this shared ventricular shift, ventriculomegaly showed lower total subcortical gray matter centiles (0.057/0.183), with the strongest regional deviations in the hippocampus, amygdala, and ventral diencephalon. Dandy-Walker malformation showed heterogeneous cerebellar centiles (0.653/0.400) and lower subcortical gray matter, particularly in females (0.027/0.163). Chiari II showed the most distributed fetal profile: brainstem and total subcortical centiles reached the lower bound (0.005/0.005), whereas cerebellar medians diverged by sex (0.050/0.705). Together, fetal malformations centered on the ventricular or posterior-fossa compartments^31,32^, were accompanied by deviations across additional brain systems.

Neonatal brain injuries were also multi-compartment but differed in direction. Hypoxic-ischemic encephalopathy (HIE) combined upper-bound ventricular centiles (0.995/0.995) with remarkably lower cerebellar centiles (0.005/0.016) and broader reductions across cortical and subcortical regions^33^. Punctate white matter injury (PWMI) showed a different configuration: ventricular and cerebral white matter centiles were high (0.995 and 0.861, respectively), whereas cortical gray matter and thalamic centiles were low (0.024 and 0.005). Thus, HIE and PWMI both involved multiple compartments but differed in both anatomical distribution and direction.

Neurodevelopmental cohorts generally showed less extreme and more measurement-specific profiles. High-risk Autism Spectrum Disorder (ASD) showed higher subcortical, cerebral white matter, and cerebellar centile scores (0.676/0.804, 0.737/0.853, and 0.784/0.864, respectively), consistent with altered early-life volumetric development reported in infants at high familial risk for ASD^34^. Diagnosed ASD showed a different pattern: global volumes remained near the normative median, whereas FA was lower (0.284/0.303) and MD was higher (0.743/0.632), in the direction reported in ASD diffusion meta-analyses^35^. Attention-Deficit/Hyperactivity Disorder (ADHD) similarly showed little global displacement, with the clearest regional deviation in the amygdala (0.170/0.213)^36^. These findings distinguish broad early-life volume elevations in high-risk ASD from the more selective diffusion or regional signals observed in diagnosed ASD and ADHD.

Psychiatric and neurological cohorts also differed in the anatomical level carrying the clearest deviation. Anxiety and major depressive disorder (MDD) showed no marked global volume shift, although anxiety showed lower amygdala centiles (0.175/0.185). Early psychosis was characterized by lower hippocampal centile scores (0.328/0.302), whereas schizophrenia and bipolar disorder showed lower cortical gray matter centile scores, consistent in direction with large-scale imaging studies^37-39^. Temporal lobe epilepsy showed only mild global displacement but lower amygdala centile scores (0.210/0.318), which should be interpreted as a feature of this temporal lobe epilepsy cohort rather than a uniform epilepsy signature.

Neurodegenerative disorders showed the most widespread late-life deviation profiles. Alzheimer’s disease (AD) showed lower gray matter, white matter, total subcortical gray matter and FA centile scores, together with higher ventricular volume (0.862/0.803) and MD centiles. The hippocampus and amygdala showed the strongest regional deviations, consistent with established medial-temporal and white matter vulnerability^40,41^. Across macrostructural measures, female participants with AD showed comparable or greater deviation than male participants in the same direction (one-sided permutation test, *P* < 0.001). Mild cognitive impairment (MCI) showed a similar but milder macrostructural pattern, although its FA centiles remained markedly low (0.019/0.033) and were not significantly less extreme than those observed in AD. Parkinson’s disease (PD) showed more modest ventricular and MD elevations (0.773/0.625 and 0.691/0.734), but interpretation was limited by the smaller structural and diffusion samples (n = 32 and 27, respectively).

Together, these results extend clinical brain charting by providing directional, measurement-resolved deviation profiles within a common fetal-to-late-adulthood multimodal framework. The centile-score maps showed **which measurements are shifted, which anatomical systems are involved, and whether the shift is above or below age- and sex-specific expectations**.

### Exploratory Longitudinal Profiles Suggest Candidate Temporal Patterns

Cross-sectional cohort summaries identify deviations at a given time point, but do not show how those deviations change over time. We therefore performed an exploratory analysis of longitudinal centile scores in high-risk ASD, MCI, and AD. Given the cohort sizes and variation in the number and timing of follow-up scans, this analysis was descriptive. ***Fig. 5*** illustrates selected temporal profiles in high-risk ASD, and ***Extended Data Fig. 6*** shows profiles in MCI and AD; no clustering algorithm or statistical subgroup classification was applied.

**Fig. 5.**
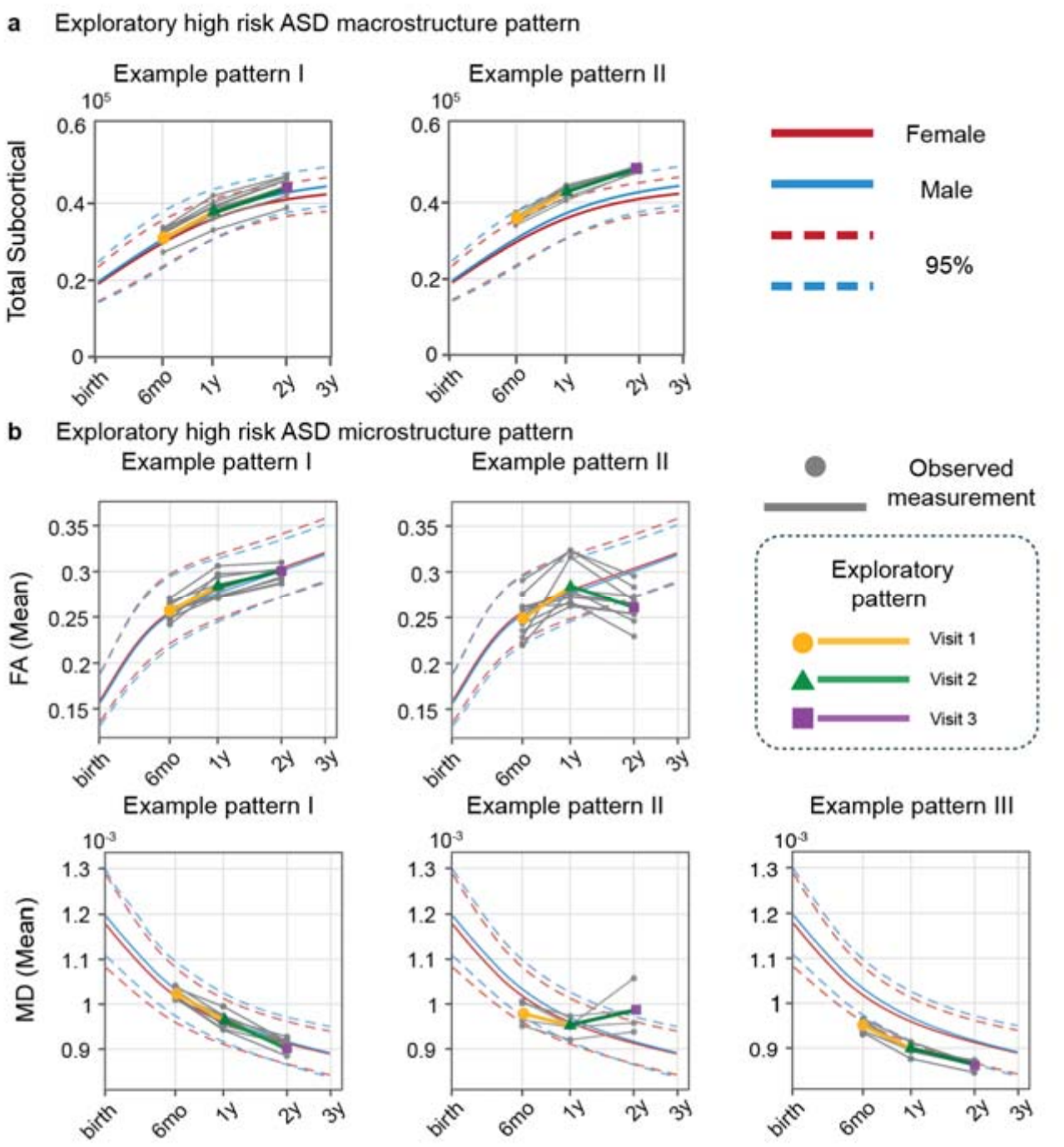
Exploratory longitudinal macrostructural and diffusion-derived profiles in high-risk ASD relative to normative lifespan trajectories. Longitudinal MRI measurements from the high-risk ASD cohort at approximately 6 months, 1 year, and 2 years are shown relative to age- and sex-specific normative trajectories. **a)** Total subcortical gray matter volume illustrates two example courses: one broadly following the normative trajectory and another following a broadly parallel course at consistently higher values. **b)** Mean white matter FA illustrates one course broadly following the expected age-related increase and another increasing to 1 year before declining by 2 years. MD illustrates three courses: a normative-like decline; a minimal decline to 1 year followed by an increase at 2 years; and a declining course that remained within the lower portion of the normative distribution. These profiles are descriptive examples; no clustering algorithm or statistical subgroup classification was applied. Gray points and connecting lines show observed subject-level longitudinal measurements. Colored lines highlight the selected profiles; orange circles, green triangles, and purple squares denote visits 1-3, respectively. Solid red and blue lines show female and male median normative trajectories, respectively, and dashed lines show the corresponding 95% normative intervals. Macrostructural and diffusion-derived analyses included 165 and 160 participants, respectively.

Repeated imaging of high-risk ASD at 6 months, 1 year, and 2 years illustrated differences in how individual measurements changed relative to the normative trajectories. For total subcortical gray matter (n = 165; ***Fig. 5a***), both example patterns showed the expected age-related increase. Example pattern I remained comparatively close to the normative trajectory, whereas pattern II followed a broadly parallel course at consistently higher values. Comparable elevated courses were observed for ventricular and cerebellar volumes (***Fig. S21*** and ***Supplementary Data V***). Diffusion-derived trajectories were more heterogeneous (n = 160; ***Fig. 5b***). FA pattern I broadly followed the expected age-related increase, whereas pattern II increased between 6 months and 1 year but subsequently decreased by 2 years, departing from the expected continued increase. For MD, pattern I broadly followed the expected age-related decline. Pattern II showed only a minimal decrease between 6 months and 1 year, failing to follow the expected developmental decline, and subsequently increased between 1 and 2 years, reversing the direction of the normative trajectory. Pattern III continued to decline but remained consistently within the lower portion of the normative distribution across visits. These illustrative longitudinal profiles are cohort-specific observations requiring independent replication. They do not define subgroups but highlight potential within-cohort variation across macrostructural and microstructural measurements.

Longitudinal profiles in MCI and AD showed similar but differently paced courses (***Extended Data Fig. 6***). In both cohorts, pattern I remained relatively close to the reference trajectory, whereas pattern II showed progressive reductions in hippocampal volume and FA together with increasing MD (hippocampus: MCI, n = 39; AD, n = 29; diffusion: MCI, n = 60; AD, n = 21). The selected AD trajectories followed the same overall pattern but appeared to show steeper hippocampal and FA declines over a shorter interval than those in MCI. This combination is consistent with neurodegenerative progression, although these examples are descriptive and do not establish subgroup structure or formal differences between cohorts.

Together, these profiles illustrate normative-like, persistently shifted, nonmonotonic and progressively diverging longitudinal courses across macrostructural and diffusion-derived measurements. They do not establish clinical subgroups or distinct disease trajectories, nor do they indicate how frequently such courses occur. Rather, they provide testable hypotheses for larger longitudinal studies examining the reproducibility, clinical relevance, and potential biological basis of these courses.

### Normative Deviation Indices Summarize Deviations Within and Across Measurement Domains

Measure-specific centile-score maps preserve the direction and anatomical localization of clinical deviations but do not provide a compact subject-level summary across measurements. We therefore calculated a normative deviation index (NDI) as the root-mean-square of inverse-normal-transformed centile scores (***Fig. 6a***). Separate NDIs summarized global volume, subcortical volume, and diffusion-derived measurement sets, whereas a combined NDI integrated all measurements included for each participant. Because standardized deviations are squared before averaging, departures towards either tail increase NDI rather than cancel. Higher NDI values indicate greater aggregate departure from the age- and sex-specific normative distribution, with values near 1 expected in healthy reference participants. NDI is therefore unsigned and complements, rather than replaces, the directional centile maps. The calculation does not require fitting or inverting an additional covariance matrix (see ***Method 5*** and ***Supplementary Data IV)***.

**Fig. 6.**
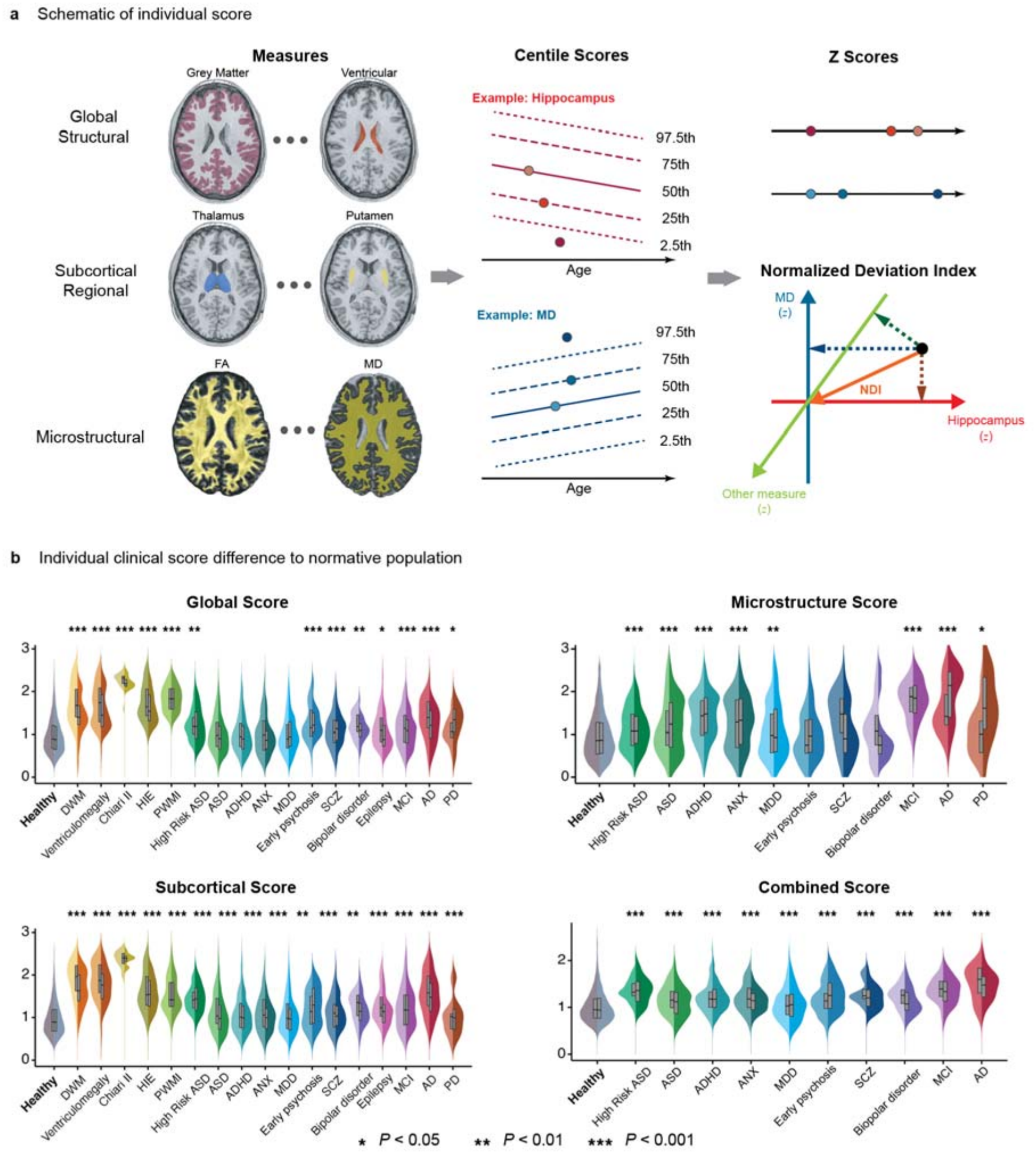
Normative deviation index scores quantify clinical divergence from normative lifespan brain charts. **a)** Schematic overview of the normative deviation index (NDI) framework. NeuroLS-derived measures were organized into global structural, subcortical regional, and microstructural domains. For each measure, individual observations were mapped onto the corresponding age- and sex-specific normative trajectory to obtain centile scores. The red and blue points provide illustrative examples of different subjects, with color indicating the direction and magnitude of deviation from the median (50th-centile) trajectory. Centile scores were then transformed into standardized *z* scores, preserving both the direction and extent of deviation. The resulting *z* scores across selected measures were combined as the root-mean-square deviation in Eq. (29). NDI is therefore unsigned: deviations toward either tail increase the index rather than cancel. Higher values indicate greater aggregate deviation, with values near 1 expected in healthy reference participants. The detailed derivation of the NDI is provided in ***Methods 5*. b)** Distributions of NDI scores are shown across clinical cohorts for global, subcortical, microstructural and total domains, with the first group corresponding to cognitively/clinically normal controls (CN; healthy reference group). Each violin plot is split by sex, with females shown on the left side in lighter color and males shown on the right side in darker color; embedded box plots indicate the median and interquartile range. Global NDI scores were derived from centile scores across cortical gray matter, cerebral white matter, ventricular, cerebellar, brainstem, and total subcortical gray matter volumes. Subcortical NDI scores were derived from regional centile scores across the thalamus, caudate, putamen, pallidum, hippocampus, amygdala, and accumbens. Microstructural NDI scores were evaluated using mean and median white matter FA and MD. Total NDI scores integrated all measurements included for each participant. Pairwise group differences were tested relative to the CN distribution, with asterisks indicating significant differences. Asterisks denote statistical significance: \**P* < 0.05, \*\**P* < 0.01 and \*\*\**P* < 0.001.

Global volume NDI was elevated selectively across the clinical spectrum (***Fig. 6b***). All five perinatal cohorts (Chiari II, PWMI, HIE, ventriculomegaly and Dandy-Walker malformation) showed higher global volume NDI than age-matched healthy participants (all *P* < 0.001), matching the extensive macrostructural departures identified in their measure-specific centile-score profiles. Among neurodevelopmental cohorts, global volume NDI was elevated in high-risk ASD (*P* = 0.006), but not in diagnosed ASD or ADHD (*P* = 0.17 and *P* = 0.09). Among psychiatric cohorts, it was elevated in early psychosis, schizophrenia, and bipolar disorder (*P* < 0.001, *P* < 0.001, and *P* = 0.002), but not in anxiety or MDD (*P* = 0.25 and *P* = 0.15). Global volume NDI was also elevated in epilepsy (P = 0.01), MCI and AD (both P < 0.001), and PD (P = 0.02). The psychosis-related elevations converged with distributed structural alterations reported in large multicenter studies^38,39,42^. The nonsignificant global volume NDI in anxiety is compatible with evidence that structural brain differences in generalized anxiety disorder are small^43^, although direct comparison depends on the diagnostic composition of the present cohort. Likewise, the MDD result should not be interpreted as evidence for an absence of structural alteration: prior multicenter work ^44^ has identified small, age- and region-dependent cortical effects that may not produce a significant aggregate global volume index.

Domain-specific NDIs identified signals that were not apparent in the global volume summary. Subcortical volume NDI was elevated in 16 of the 17 cohorts included in that analysis, with PD as the sole exception (all significant comparisons *P* < 0.01). More notably, diffusion-derived NDI was elevated in diagnosed ASD, ADHD, anxiety, and MDD despite nonsignificant global volume NDI in these four cohorts (all *P* < 0.01). Because these were separate case-control comparisons, they demonstrate differential detectability, not a formal domain-by-diagnosis interaction. The mismatch between global volume and diffusion-derived detectability is consistent with previous multimodal normative studies reporting limited correspondence between structural and diffusion deviations and diagnosis-dependent macrostructural, microstructural, or mixed profiles^6,45^. ASD and MDD findings also converged with previous white matter studies^46,47^. Evidence in ADHD remains heterogeneous and sensitive to developmental and analytical context^48^, whereas evidence in anxiety is strongest in diagnosis-specific cohorts^49^; the ADHD and anxiety signals should therefore be considered candidate findings requiring independent replication.

Among the ten cohorts included in the combined NDI analysis, all showed higher combined NDI than age-matched healthy participants (all *P* < 0.001). AD showed the highest combined NDI, followed by MCI and high-risk ASD. The prominence of AD and MCI converged with earlier morphometric and white matter brain charts^2,6^, providing external validation that NDI recovers an established aggregate signal. This ordering reflects deviation within the measurements included in the index and should not be interpreted as a ranking of clinical severity.

Together, the NDI analyses provide two complementary readouts. The combined NDI summarizes overall unsigned deviation, whereas domain-specific NDIs identify whether that deviation is expressed primarily in global volume, subcortical volume, or diffusion-derived measurements. This distinction revealed diffusion-derived deviation in diagnosed ASD and MDD, with parallel candidate signals in ADHD and anxiety, despite nonsignificant global volume NDI; such information would be missed by a global volume index and would not be localized by a single combined index.

## Discussion

Our work establishes NeuroLS as a multimodal lifespan framework that places structural and diffusion-derived measures onto comparable age- and sex-specific centile scales from fetal development through aging. Its main contribution lies not simply in the breadth of ages and MRI contrasts covered, but in bringing measurements that have largely been charted separately into a common anatomical and normative framework. Prenatally, the WMV maximum-slope landmark and MD maximum were temporally indistinguishable and preceded the FA minimum; postnatally, the WMV maximum preceded the FA maximum, which preceded the MD minimum. It also enabled clinical deviations to be quantified by anatomical location, direction, and measurement domain. Exploratory longitudinal profiles and NDIs provided complementary temporal and aggregate views of these deviations.

NeuroLS creates a shared anatomical measurement space by combining self-supervised multimodal representation learning, age- and modality-aware pathways, and a harmonized 14-label segmentation protocol. This capability is particularly important in fetal and neonatal MRI, where rapidly changing anatomy and tissue contrast challenge conventional pipelines. Cross-modality and cross-site benchmarks supported consistent regional measurement across the evaluated life stages, modalities, and sites. Together with dense fetal and early-life sampling, this framework enabled unified normative charts of regional macrostructure and diffusion-derived tissue properties from fetal development through aging.

The structural and diffusion trajectories were broadly consistent with previous lifespan charts^2,4,6^, but their integration within one reference shifted the emphasis from the age of each landmark to the temporal relationships among landmarks. During fetal development, the maximum slope of the fitted white matter volume trajectory on the log postconception-age axis occurred near the MD maximum (∼26.8 weeks), whereas the FA minimum followed approximately three weeks later. Postnatally, the white matter volume maximum preceded the FA maximum, which preceded the MD minimum. This ordering remained stable across participant resampling, sensitivity analysis, and leave-one-dataset-out analyses, although broad adult extrema limited precise localization of their ages. Structural and diffusion landmarks were therefore separated only by weeks during fetal development but unfolded over more than two decades after birth.

Cross-sectional centile mapping showed that clinical deviations vary in anatomical extent and measurement domain rather than appearing as uniform global shifts. Fetal malformations and neonatal injuries involved their expected disease-defining compartments but often extended into additional brain systems. In later cohorts, global volumes often remained near expected values while more selective signals emerged, including lower amygdala centile scores in ADHD and anxiety, lower hippocampal centile scores in early psychosis, and lower FA with higher MD in diagnosed ASD. These patterns were broadly consistent with prior structural and diffusion MRI findings^50-62^. MCI and AD showed more distributed multimodal involvement across medial-temporal and limbic volumes, ventricles, and white matter diffusion, consistent with previous evidence^63-65^. Thus, clinically informative signals could be region-specific, concentrated within a single measurement domain, or distributed across multiple anatomical and measurement domains. Proximity to the normative median in one set of measurements did not imply absence of deviation at another. These cross-sectional profiles should nevertheless be interpreted as cohort-associated configurations rather than diagnostic signatures.

Furthermore, longitudinal profiles and NDI extended the cross-sectional characterization of clinical deviation to its temporal course and aggregate magnitude. Across high-risk ASD, MCI, and AD, illustrative courses varied across macrostructural and diffusion-derived measures, underscoring that cross-sectional maps cannot determine whether deviations persist, change direction, or diverge further over time. Given the small high-risk ASD, MCI and AD samples and uneven follow-up, these patterns remain exploratory. NDI introduced a different trade-off: all indices discard direction to provide compact summaries; domain-specific indices retain the measurement family carrying aggregate deviation, whereas the combined index does not. Diffusion-derived but not global-volume NDI was elevated in diagnosed ASD, ADHD, anxiety and MDD, showing that detectability depended on the measurements summarized. Combined NDI was elevated in all ten multimodal cohorts, but its ordering does not rank clinical severity. Thus, centile maps show where deviations occur and in which direction, longitudinal profiles suggest how they evolve, and NDI summarizes their unsigned magnitude.

Several limitations should be considered. Fetal and infant diffusion MRI is vulnerable to motion, potentially reducing the stability of early FA and MD estimates ^66,67^. Fetal clinical cohorts with diffusion MRI were also unavailable, limiting evaluation of disease-related microstructural deviations in prenatal disorders. Larger, harmonized fetal diffusion datasets related to clinical conditions are therefore needed. The clinical analyses also inherit limitations from the available phenotypes and study designs. Diagnostic labels encompass symptom variation, comorbidity, disease subtypes, and mixed etiologies that were not explicitly modeled here^68,69^. The longitudinal analyses described centile-profile patterns rather than disease-specific rates of change; raw-measurement slopes and prospective cohorts are needed to test their clinical relevance. Because NDI collapses direction and anatomical localization, it should be interpreted alongside measure-specific maps. Finally, information on pregnancy^70^, menopause, hormone exposure, and other female-specific reproductive states was not consistently available.

Future work should validate our framework prospectively in larger, harmonized clinical cohorts, expand fetal and neonatal diffusion MRI resources, and link centile profiles to developmental, cognitive, symptom-level, and treatment-response outcomes. Extending the framework to additional modalities will require comparable validation across age, modality and site. By placing structural and diffusion-derived measurements within one fetal-to-aging reference, our work provides a common basis for charting typical brain change and heterogeneous patterns of deviation observed across clinical conditions.

## Method

### 1. Datasets and participants

This work was supported by the Eunice Kennedy Shriver National Institute of Child Health and Human Development (R00HD103912 and R01HD121683), National Institute of Mental Health (R01MH133313), National Institute of Mental Health (R01MH105561), Brain Canada, the Canadian Institutes of Health Research, the Molly Towell Perinatal Research Foundation, and the Canada First Research Excellence Fund.

We assembled a large-scale multimodal MRI scan from **34**,**641** participants across **71** datasets in **22** countries, including **37**,**664** T1-weighted, **25**,**262** T2-weighted, and **34**,**310** diffusion-weighted imaging acquisitions, spanning 19 gestational weeks to 100 years. The dataset integrated publicly available lifespan neuroimaging cohorts with additional datasets accessed through approved data-use agreements and granted-access collaborations. Across studies, the resource included both healthy individuals and participants from diverse clinical cohorts, encompassing perinatal conditions, neurodevelopmental and psychiatric disorders, neurological diseases, neurodegenerative disorders, and other brain disorders represented in the source datasets. These heterogeneous data supported model development across broad variation in anatomy, age, disease status, and imaging contrast, whereas normative lifespan trajectories were estimated from healthy reference populations and then used to quantify individualized deviations in clinical cohorts. For self-supervised MAE pretraining, we selected **81**,**852** scans from **27**,**139** participants, comprising **31**,**387** T1-weighted, **20**,**804** T2-weighted, and **29**,**661** diffusion-weighted imaging acquisitions. All MRI were acquired at clinical field strengths of 1.5 T or 3 T; ultra-high-field and low-field data were not included. Participant demographics and acquisition characteristics for the full resource are summarized in ***Table S1***, and details of the pretraining subset are provided in ***Table S2***.

For supervised segmentation training and evaluation, anatomical labels were compiled from Developing Human Connectome Project (dHCP) V1.0.2 data release^71^, Baby Connectome Project (BCP)^72^, Melbourne Children’s Regional Infant Brain atlas (M-CRIB)^73^, Child and Adolescent NeuroDevelopment Initiative (CANDI)^74^, Colin27 Brain Atlas (Colin27)^75^, Open Access Series of Imaging Studies (OASIS)^76^, Alzheimers Disease Neuroimaging Initiative (ADNI)^77^, and the CRL-2025 fetal brain atlas (CRL-2025)^78^, comprising **205** subjects and **366** scans in total. Label sources differed by cohort and developmental stage. For dHCP, initial segmentations generated by the dHCP processing pipeline^79^ were manually corrected, with emphasis on subcortical deep gray matter structures, ventral diencephalon, cerebellum, and cerebral white matter. CRL-2025 labels were obtained from the Harvard fetal brain atlas^78^. BCP labels included manual annotations^72^, while labels from CANDI, Colin27, OASIS, and ADNI were based on manual anatomical labeling following the Neuromorphometrics protocol^80^. All annotations were harmonized into a unified segmentation protocol covering major tissue compartments and subcortical structures across the lifespan. In addition, **1**,**960** unlabeled target-domain scans from CRL-2025 T2w data, dHCP, BCP, fetal cohorts from Children’s Healthcare of Atlanta (CHOA), Adolescent Brain Cognitive Development Study (ABCD)^81^, and Human Connectome Project (HCP)^82,83^ were included for self-supervised learning and target-domain adaptation. **299** labeled scans from dHCP, BCP, CANDI, Colin27, and OASIS were divided into approximately 80% for supervised training and 20% for held-out testing, with no subject-level overlap between the two sets. Independent out-of-domain evaluation was conducted using 17 fetal subjects from the CRL atlas, 10 infant subjects from M-CRIB, and 29 aging subjects from ADNI, enabling assessment of generalization across developmental stages, imaging contrasts, anatomical appearances, and external labeling sources. Participant demographics are summarized in ***Table S3***.

To evaluate modality-invariant performance, we further tested NeuroLS on multimodal scans from 695 dHCP^79^ neonatal/infant subjects, 228 BCP^84^ infant subjects, and 1,934 participants from Human Connectome Project in Development (HCP-D)^85^, HCP Young-Adult (HCP-YA)^83^, and Human Connectome Project in Aging (HCP-A)^82^, for whom T1-weighted, T2-weighted, and diffusion-weighted imaging modalities were available. This analysis assessed whether the model produced consistent anatomical segmentations across imaging contrasts and modalities within comparable developmental stages. To evaluate site and scanner invariant performance, we used the SRPBS traveling-subject dataset^86^, which included 9 participants scanned across 11 site-scanners, comprising 97 T1-weighted scans in total.

For normative modeling, we selected **26**,**618** healthy participants from the full imaging resource, comprising **29**,**847** T1-weighted, **21**,**802** T2-weighted, and **30**,**395** diffusion-weighted imaging acquisitions. These data were used to construct age- and sex-specific normative lifespan profiles spanning mid-gestation through late adulthood. Participant demographics and acquisition characteristics of the normative reference sample are summarized in ***Table S4***.

To evaluate clinical deviations from the normative lifespan references, we included cohorts spanning fetal structural abnormalities, neonatal and infant brain injury, neurodevelopmental and psychiatric conditions, neurological disorders, and neurodegenerative diseases. These cohorts included Dandy–Walker malformation (DWM; n=64), ventriculomegaly (n=344), Chiari II malformation (n=26), hypoxic–ischemic encephalopathy (HIE; n=151), punctate white matter injury (PWMI; n=68), high-risk autism spectrum disorder (high-risk ASD; n=225), ASD (n=1,173), attention-deficit/hyperactivity disorder (ADHD; n=1,072), anxiety disorder (ANX; n=277), major depressive disorder (MDD; n=379), early psychosis (n=105), schizophrenia (SCZ; n=94), bipolar disorder (n=49), epilepsy (n=141), mild cognitive impairment (MCI; n=511), Alzheimer’s disease (AD; n=98), and Parkinson’s disease (PD; n=59). Each clinical scan was projected onto the corresponding age- and sex-specific normative trajectory to quantify deviations across macrostructural and microstructural brain measures. Detailed demographic and clinical characteristics of the clinical cohorts are provided in ***Table S5*** and ***Supplementary Data I***.

### 2. Data preprocessing pipeline

We established a unified preprocessing pipeline to standardize structural MRI data across cohorts and age groups.

For structural MRI, raw DICOM images were first converted to NIfTI format (Python v.3.10). T1- and T2-weighted scans then underwent N4 bias field correction implemented in SimpleITK to reduce low-frequency intensity inhomogeneity. Brain extraction and skull stripping were performed before segmentation to ensure consistent removal of non-brain tissue. For pediatric, adult, and aging cohorts, skull stripping was performed using SynthStrip^87^, which provided a unified approach across a broad age range and variable image contrasts. For fetal MRI, brain extraction was performed using Fetal-BET^88^, given the marked age-related variation in fetal brain morphology and tissue contrast, which can challenge conventional skull-stripping methods such as FMRIB software libarary (FSL)^89^, advanced normalization tools (ANTs)^90^, and iBEAT V2.0^91^. All scans were subsequently resampled to isotropic 1 × 1 × 1 mm^3^ voxels using linear interpolation. Intensities were then clipped at the 99.5th percentile, with the top 0.5% of voxel intensities set to 1 to reduce the influence of outlier hyperintense voxels commonly observed in MRI, followed by intensity normalization to the range of 0–1.

Diffusion MRI data were preprocessed using DSI Studio^92^, a software platform for diffusion MRI reconstruction and tractography. For neonatal and infant diffusion MRI, QSIPrep^93^ was first used to reduce motion-related artifacts before subsequent reconstruction in DSI Studio. Standard DSI Studio preprocessing included susceptibility distortion correction with FSL TOPUP when reverse phase-encoded b0 images were available, followed by eddy current and motion correction using FSL EDDY (FMRIB, Oxford)^94^ or applytopup routine. DSI Studio was further used for automated phase-encoding detection and b-table orientation verification. Fractional anisotropy and mean diffusivity maps were then generated using generalized q-sampling imaging (GQI)^95^ reconstruction in DSI Studio, using diffusion-weighted volumes with b-values <1,500 s/mm^2^ for tensor-based estimation of scalar diffusion measures^96^. Because fetal diffusion MRI remains highly susceptible to motion and robust automated fetal diffusion correction is still challenging, fetal scans underwent manual quality control before inclusion.

### 3. Framework architecture and implementation details

To learn a lifespan-generalizable foundation representation for human brain MRI and enable unified downstream segmentation, NeuroLS was implemented as an age- and modality-prior-guided framework for T1-weighted, T2-weighted, and diffusion-weighted imaging. The framework consisted of five main components: (1) a 3D masked multi-scale autoencoder for self-supervised pre-training and anatomical representation learning; (2) a mixture-of-experts module that incorporates age and modality priors for adaptive expert routing; (3) an age prediction module that estimates developmental stage and provides an age prior; (4) a 3D masked pseudo-labeling module for domain-adaptive self-training; (5) a global-local feature collaboration module; and (6) a cross-modality consistency regularization for integrating complementary contextual information in the final segmentation task. As shown in ***Fig. 1b***, NeuroLS was first pretrained using a masked autoencoder *g* together with the mixture-of-experts module Ψ_*MoE*_ to learn anatomical representations from large-scale multimodal lifespan MRI data. During pretraining, modality information *K* was used to guide modality-specific expert pathways, while chronological age was used to define six developmental stages—fetal, neonatal, infant, childhood, adulthood, and aging—which provided age-stage priors *A* for age-specific expert routing. The pretrained encoder *g* and mixture-of-experts module Ψ_*MoE*_ were then transferred to the downstream segmentation framework shown in ***Fig. 1c***, to extract anatomical features from a 3D MRI volume *X ∈* ℝ ^*H×W×D*^ and predict its corresponding segmentation map *Y ∈* ℝ ^*H×W×D*^. Unlike the pretraining stage, where age-stage priors were assigned using chronological age, the segmentation framework used an age-prediction branch *g*_*age*_ to estimate the developmental stage of each scan and generate a predicted biological age prior *A*, together with the modality prior *K*, guides expert selection in a mixture-of-experts module Ψ_*MoE*_. For unlabeled target-domain scans, Pseudo-label-driven adaptation was applied during fine-tuning to support unsupervised domain adaptation and reduce dataset-specific appearance bias. The adapted representation was then passed through the Global–local feature collaboration module, which integrated whole-brain contextual features with local boundary information to improve anatomical consistency and regional delineation. The refined features were decoded by the segmentation decoder *h* to generate the predicted segmentation map *Ŷ*. Finally, Cross-modality consistency regularization was imposed to encourage anatomically corresponding T1-weighted, T2-weighted, and diffusion-derived inputs to produce consistent segmentation outputs. By modulating latent features through age- and modality-specific expert branches and enforcing cross-modality consistency, NeuroLS supported structure-aware segmentation across populations with substantial anatomical and contrast variation. The segmentation process was formulated as

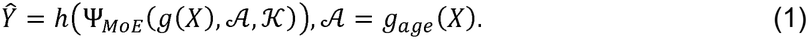

For supervised segmentation, we adopted a hybrid cross-entropy and Dice loss as the basic component of the training objective:

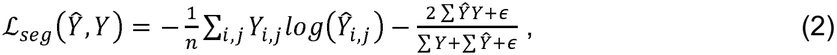

where *n* denotes the number of voxels, *Y*_*i,j*_ and *Ŷ*_*i,j*_ denotes the ground-truth annotation and predicted probability, respectively, for voxel *i* belonging to class *j*, and *ε* is a small constant introduced to avoid division by zero.

#### 3.1 Multi-Scale Masked Autoencoder (MAE)

To establish a unified foundation model architecture, we adapted masked autoencoding^27^ to 3D medical imaging using a CNN backbone composed of residual blocks. Following MAPSeg^18^, we adopted a global-local collaborative pretraining strategy in which the encoder was trained on both randomly sampled local 96^3^ subvolumes and globally downsampled 96^3^volumes. Patch sizes were set to 8^3^ for local inputs and 4^3^ for global inputs. In both branches, 70% of patches were masked, and the model was optimized to reconstruct the missing content using a mean squared error loss:

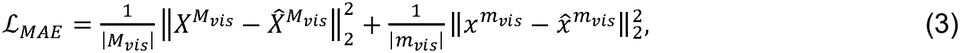

where *X* and *x* denote the downsampled global and local input volumes, respectively, 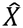 and 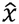 denote their reconstructions, and *M*_*vis*_ and *m*_*vis*_ denote the visible patches retained after masking in the two branches, respectively.

The resulting 3D MAE models provide a unified yet flexible representation backbone that can be readily incorporated into diverse downstream architectures. Pretraining on a comprehensive lifespan neuroimaging dataset spanning fetal to elderly populations enabled the model to learn generalizable anatomical features that support segmentation, synthesis and age prediction, even when paired data or manual annotations are limited.

#### 3.2 Mixture-of-Experts (MoE)

To accommodate marked heterogeneity in image contrast across modalities and anatomical variation across the lifespan, we incorporated a hierarchical mixture-of-experts (MoE) module^97^ into the segmentation framework. Rather than using a single routing stage, our design performs expert selection in two steps. The first MoE routes encoded features according to imaging modality, enabling modality-specific specialization for T1-weighted, T2-weighted and diffusion MRI. The second MoE further refines the routed representation according to developmental stage, allowing age-specific adaptation from fetal to elderly populations. This hierarchical design enables progressive specialization of latent anatomical features according to both image appearance and lifespan-related anatomical variation.

Formally, given encoded image features *g*(*X*), modality prior *K* and age prior *A* , the hierarchical MoE representation is defined as:

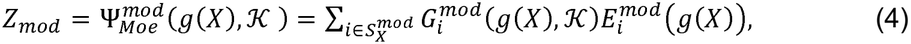

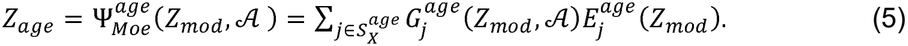

Where 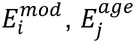denote the modality-specific and age-specific expert branches, respectively, 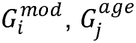 denote the corresponding normalized gating weights, and 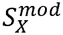 and 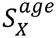 denote the sets of selected experts at the modality and age stages. The final MoE block is then obtained by:

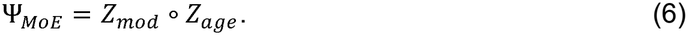

#### 3.3 Age prediction

To provide developmental context for segmentation across the lifespan, we incorporated an age prediction module that estimated the age stage of each input scan^98^ during inference in ***Extended Data Fig. 1a***. Because the MRI data varied substantially in spatial resolution, from 0.5 mm to 2 mm, and in intensity distribution, all scans were first resampled to an isotropic resolution of 1 × 1 × 1 *mm*^3^ and intensity normalized to reduce inter-dataset heterogeneity. Each volume was then padded or cropped to a fixed size of 256 × 256 × 256, and subsequently resized to 96 × 96 × 96 as input to the age prediction network. Rather than predicting chronological age directly, the module classified each scan into one of six age stages spanning the human lifespan: fetal, neonatal to younger than 3 months, infant to younger than 2 years, child to younger than 18 years, adult to younger than 65 years, and elderly aged 65 years or older. Given an input volume *X*, the age prediction branch *g*_*age*_ generated an age prior *A*,

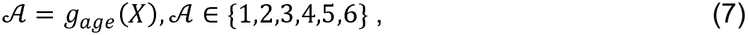

which was then used to guide feature routing in the downstream mixture-of-experts module.

#### 3.4 Masked Pseudo-Labeling (MPL)

We further employed a 3D masked pseudo-labeling (MPL) strategy based on a teacher--student framework^18,21^ in ***Extended Data Fig. 1b***, a widely used paradigm in semi-supervised and self-supervised learning for generating stable pseudo-labels on unlabeled target data. The segmentation backbone consisted of the pretrained MAE encoder *g*, the mixture-of-experts module Ψ_*MoE*_ , and a lightweight 3D decoder *h* adapted from DeepLabV3^99^, yielding the segmentation network:

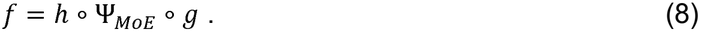

The decoder incorporated a 3D Atrous Spatial Pyramid Pooling (ASPP) module with multi-scale dilated convolutions to enlarge the effective receptive field. During training, the teacher model *f*_*θ*_ generated pseudo-labels for unlabeled target images, whereas the student model *f*_*ϕ*_ learned jointly from labeled source data and unlabeled target data.

To improve generalization, the student model received masked source and target volumes using the same masking strategy as in MAE pretraining, thereby encouraging the network to rely on broader anatomical context rather than local intensity patterns alone. Given a source-domain image *x*_*s*_ with label *x*_*s*_ and an unlabeled target-domain image *x*_t_, the teacher model *f*_*θ*_ produced pseudo-labels for *x*_*t*_, while the student model *f*_*ϕ*_ was optimized using masked inputs 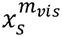 and 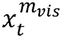 according to

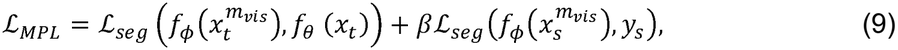

where *ℒ*_*seg*_ denotes the segmentation loss, defined as the sum of cross-entropy and Dice losses^21^, and *β* controls the relative contribution of the supervised source-domain term. This formulation provides a label-efficient mechanism for domain adaptation while reducing the propagation of noisy pseudo-labels.

The teacher parameters *θ* were updated as an exponential moving average (EMA)^100^ of the student parameters *ϕ*:

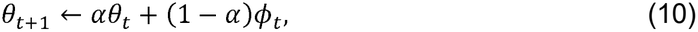

where *t* denotes the training iteration and *α* is the EMA decay factor. For models initialized from large-scale MAE pretraining, we used *α* = 0.999 during the first 1000 iterations and *α* = 0.9999 thereafter. For models pretrained only on small-scale source and target datasets, we used *α* = 0.99 during the first 1000 iterations, *α* = 0.999 during the subsequent 2000 iterations, and *α* = 0.9999 for the remainder of training. The teacher model *f*_*θ*_ was initialized from the student parameters *ϕ* after a warm-up stage on the source domain.

#### 3.5 Global-Local Collaboration (GLC)

To improve pseudo-label stability under substantial domain shift, we incorporated a global-local collaboration (GLC) module following MAPSeg^18^ in ***Fig. 1c***. The GLC module combines high-resolution local information with global context extracted by the visual encoder and regularizes their agreement during training. Specifically, for each scan, we sampled a local patch *x* and paired it with a downsampled global volume *X*. The encoder and mixture-of-experts pathway, Ψ_*MoE*_ ∘ *g* then generated local and global feature representations,

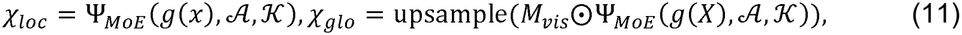

where *M*_*vis*_ is a binary mask and ⊙ denotes spatial cropping followed by interpolation to match the resolution of the local feature map. The two streams were fused by channel-wise concatenation, denoted by ⊕, such that *f =h*(*χ* _*loc*_*⊕χ* _*glo*_). To preserve global supervision, the model was also trained on the downsampled global view using *ℒ*_*seg*_(*f*(*X*),*Y*), in which the global latent feature representation is deplicated before decoding:

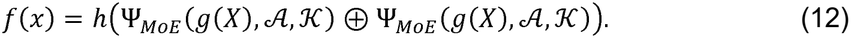

This design prevents the model from relying solely on local semantic information and encourages the encoder to learn meaningful representations at both local and global scales. To enforce consistency between local and global representations, we introduced a cosine-similarity regularization term,

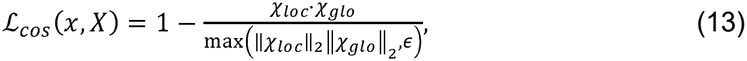

where *ε* is a small constant for numerical stability. The GLC loss for labeled source data was defined as

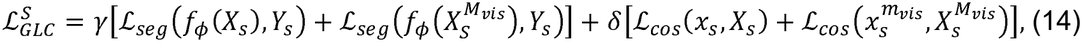

whereas for unlabeled target data it was defined as

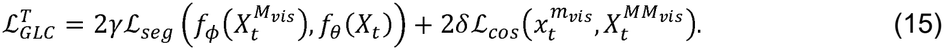

The overall GLC objective was then

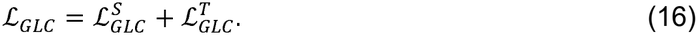

During training, randomly sampled local patches of size 96×96×96 were used to preserve fine-scale detail, whereas the global branch maintained coarse anatomical context. At inference, full-volume prediction was performed using a sliding-window strategy with stride 80. Together with the supervised segmentation loss:

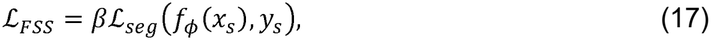

and the masked pseudo-labeling loss *ℒ*_*MPL*_, and the cross-modality consistency loss introduced below, the full training objective of the visual branch was defined after all regularization terms were specified.

#### 3.6 Cross-modality consistency regularization

To further support segmentation of modalities with limited or unavailable manual annotations, we introduced a cross-modality consistency regularization term for subjects with registered multi-modal MRI in ***Extended Data Fig. 1c***. Because T1-weighted, T2-weighted and diffusion-derived images from the same subject are spatially aligned, they are expected to share the same anatomical segmentation map despite differences in image contrast. This property enables unlabeled modalities, such as FA and MD, to contribute to model optimization through prediction-level consistency. For an unlabeled subject with a set of registered *K* modalities,

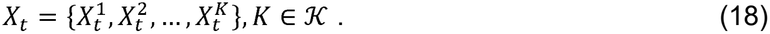

We randomly sampled two modalities 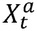 and 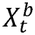 at each iteration. The student network generated segmentation probability maps for both modalities, and their agreement was encouraged by minimizing a symmetric consistency loss:

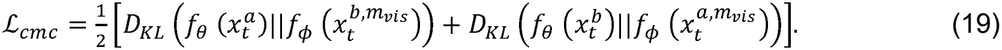

Here, *D*_*KL*_ denotes the Kullback–Leibler divergence. The teacher prediction was detached from gradient computation, so the consistency loss updated only the student network. This formulation encourages the student to recover the same anatomical segmentation from masked single-modality inputs while using the teacher’s unmasked multi-modality predictions as a more stable target. The final training objective was defined as:

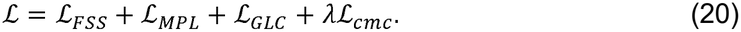

where λ controls the contribution of cross-modality consistency regularization.

### 4. Normative trajectory construction

To construct normative lifespan trajectories corresponding to multiple centiles (e.g., the median, 0.5th, and 99.5th centiles), we used generalized additive models for location, scale, and shape (GAMLSS)^101^, a flexible framework widely used in brain charting studies^2^ to model non-linear age-related variations across brain measures. Because NeuroLS-derived macrostructural measurements were robust to site effects, we used existing GAMLSS-based normative brain charts as a large-scale reference, recalibrating their trajectories. Based on prior benchmarking, structural trajectories were modeled without an explicit site term. Compatible published GAMLSS-based brain charts were recalibrated to the NeuroLS measurement space, whereas measures without a compatible published reference were fitted directly using GAMLSS and then calibrated. This calibration aligned the reference trajectories to the NeuroLS measurement space by locally recalibrating two key distributional characteristics of the measurements, location and scale, and yielded age- and sex-specific centiles for each scan that serve as the basis for the downstream clinical deviation analyses. Because FA and MD remain sensitive to acquisition- and site-related variability despite being summarized within NeuroLS-defined white matter, their trajectories were modeled directly using GAMLSS with an explicit site term in the location model. The structural calibration and diffusion modeling procedures are detailed in ***Methods 4.1*** and ***4.2***, respectively; landmark and uncertainty analyses are described in ***Methods 4.3***.

#### 4.1 Location–scale calibration for macrostructural measurements

Here, we illustrate our procedure for constructing normative lifespan trajectories for macrostructural measurements. As shown in the benchmarking analyses, NeuroLS-derived macrostructural measurements were site-insensitive, enabling us to construct their normative lifespan trajectories by recalibrating established trajectories from a large-scale reference brain chart^2^. Our calibration leverages both the large sample size of the reference chart and the dense fetal and early-life sampling in our aggregated lifespan resource to strengthen normative brain charting. In particular, this provides a robust foundation for characterizing rapid brain changes during the early stages. Specifically, we developed a location–scale calibration method to align the large-scale reference trajectories to the NeuroLS measurement space and derive the adjusted normative trajectories. The method locally recalibrates two key distributional characteristics of the measurements, location and scale.

Let *A* and *S* denote age (postconception days) and sex, respectively, where *S= F* for females and *S = M* for males. We use *Ã =* log *(A)* to denote the log-transformed age. For a given measure, such as gray matter volume, we let 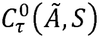 denote the large-scale reference normative trajectory at centile level *τ* for age Ã and sex *S*. Here, *τ* belongs to a prespecified set of centile candidates, such as {0.5,2.5,25,50,75,97.5,99.5} , which were used for Results, “Normative Multimodal Brain Trajectories from Fetal Development to Late Adulthood.” Specifically, 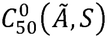 denotes the reference median trajectory.

To estimate the age- and sex-specific location discrepancy between the reference trajectories and the NeuroLS-derived measurements from healthy individuals, we divided the age range into bins 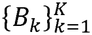 with bin centers *m*_*k*_. For any scan *i*, let *Y*^*i*^ be the observed NeuroLS-derived measurement, *Ã*^*i*^ the corresponding age on the log scale, and *S*^*i*^ the corresponding sex. Within each sex *S* and age bin *B*_*k*_, we estimated the empirical location shift between the reference trajectory and our measurements as

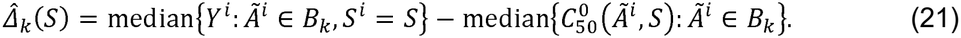

We also estimated the age- and sex-specific scale adjustment using the ratio between the empirical interquartile range of the NeuroLS-derived measurements and the interquartile range of the reference trajectories:

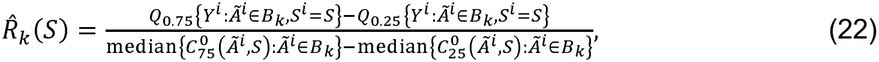

where *Q*_*p*_ represents the quantile at probability level *p*. Age bins were constructed to ensure that each bin contained a sufficient number of scans for estimating empirical quantiles, so that 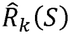 was well defined. We used the interquartile range to obtain robust and stable 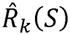 estimates.

We then smoothed the discrete bin-level estimates 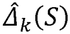 and 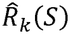across age using smoothing splines. Specifically, for each sex *S ∈*{*F,M*}, we fitted smoothing splines to the pairs 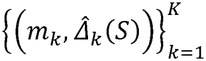 and 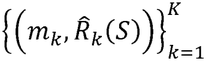, yielding continuous age- and sex-dependent location and scale adjustment functions 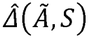 and 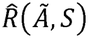

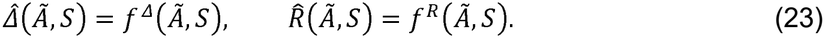

Here, *f*^Δ^ (*Ã,S*) and *f*^*R*^(*Ã ,S*) denote nonlinear functions representing the age- and sex-dependent location discrepancy and scale ratio, respectively. These functions were modeled using cubic smoothing splines. The calibrated centile trajectories were obtained by applying these adjustments to the reference median:

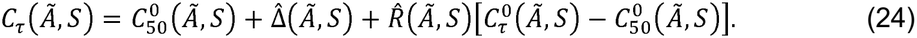

Eq. (24) shifts the reference median to the NeuroLS-derived measurement space while rescaling the spread of the centile trajectories according to the empirical variability in our aggregated lifespan resource. The resulting calibrated trajectories *C*_*τ*_ (*Ã,S*) provide age- and sex-specific normative centiles for each macrostructural measure and were used as reference trajectories to compute individual centile scores for downstream clinical deviation analyses.

In implementation, we estimated *f* ^Δ^ (*Ã,S*) and *f*^*R*^(*Ã ,S*) using cubic smoothing splines implemented with the. function in R. The degrees of freedom were chosen based on the coverage rate of our NeuroLS-derived measurements from healthy participants within the calibrated normative band between *C*_*0.5*_ (*Ã,S*) and *C*_*99.5*_ (*Ã,S*), as well as the smoothness of the trajectories.

For structural measures without compatible published trajectories—brain-stem and total subcortical volumes, accumbens, thalamus and ventral DC—we fitted generalized-gamma GAMLSS models directly to the reference data before applying the same location–scale calibration. Location and scale were modeled using sex and fractional-polynomial functions of log postconceptional age, with a constant shape parameter. Fractional-polynomial orders for brain-stem and total subcortical volume were selected from orders 1–3 using BIC; fixed location/scale orders of 3/1 were used for accumbens and thalamus, and 2/3 for ventral DC.

#### 4.2 GAMLSS for microstructural measurements

Whole-white-matter mean and median FA and MD trajectories were fitted directly using GAMLSS. Although these measures were summarized within NeuroLS-defined white matter, FA and MD remain sensitive to acquisition- and site-related variability. Existing diffusion references also provide limited coverage of gestation and the early postnatal period. We therefore fitted age- and sex-specific diffusion-derived trajectories from fetal development to late adulthood with site included in the location model.

The GAMLSS models were fitted using microstructural measurements from healthy cohorts and healthy controls from clinical cohorts. Let 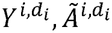 and 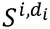 denote the microstructural measurement, log-transformed age, and sex of scan *i* , respectively, where *d*_*i*_ denotes the site of scan *i*. Because FA and MD are positive-valued measurements with asymmetric distributions, we used a log-normal family to provide a stable distributional model for their conditional centiles. Specifically, we assume

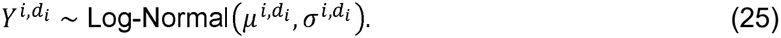

The location parameter 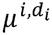 and the scale parameter 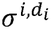 in Eq. (25) were modeled as

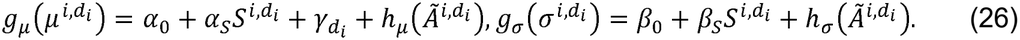

Here, *h*_*µ*_ (·) and *h*_*σ*_(·) denote nonlinear age-dependent functions represented using penalized splines, and 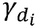 denotes the site effect for scan *i*. Site was included as a fixed effect in the location model to estimate control-derived site-specific median shifts and facilitate adjustment of disease scans for downstream clinical deviation analyses. For centile level *τ* such as {0.5,2.5,25,50,75,97.5,99.5}, we first defined the site-specific fitted centile trajectory as

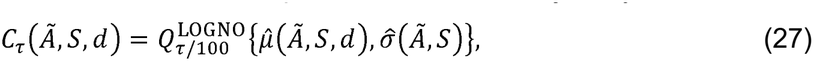

where 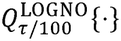 denotes the τ/100 quantile function of the fitted log-normal distribution with parameters 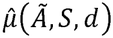 and 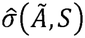. To make the site-specific centile trajectories comparable across sites, we designated one site as the reference and aligned the trajectories from all other sites to it. Specifically, we selected the dHCP fetal dataset as the reference site, *d*^*ref*^ , and defined *C*_*τ*_ (*Ã,S,d*^*ref*^) as the normative centile trajectory.

To align measurements from other sites to the reference site, each scan was adjusted by subtracting its fitted site-specific median and adding the corresponding fitted reference-site median at the same age and sex:

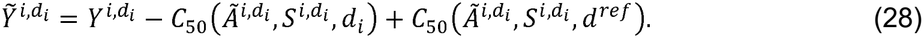

The same control-derived site adjustment was applied to disease scans using their corresponding site labels before centile scoring and downstream clinical deviation analyses.

In implementation, GAMLSS models were fitted using the function from the R package , with the family set to. In the primary analysis, penalized log-age splines used 20 degrees of freedom for the location parameter and 3 for the scale parameter; location degrees of freedom of 16 and 18 were evaluated as model-specification sensitivities. Model-derived centile curves were subsequently smoothed for ages beyond 360 postconceptional days using cubic smoothing splines with 12 degrees of freedom, with a smooth blending transition centered at 390 postconceptional days over a ±0.05 log-day interval; values of 10 and 14 degrees of freedom were assessed in sensitivity analyses. The smoothed trajectories were then location–scale calibrated using 7 degrees of freedom and the weighting convention described above; values of 5 and 9 were examined in sensitivity analyses.

Diffusion calibration bins were initialized on log age, iteratively merged when they contained fewer than 10 observations, split when they contained more than 150 observations toward a target size of 30, and merged if narrower than 0.01 log-day units. The diffusion calibration breaks were recomputed within each participant-cluster bootstrap and leave-one-dataset-family-out refit.

#### 4.3 Trajectory landmarks, cross-domain ordering, and uncertainty

We quantified relative timing using analysis-defined landmarks extracted from the final fitted and calibrated structural and diffusion median curves. The separately modeled curves were restricted to their shared postconceptional-age support and evaluated using natural cubic splines at 4,096 log-age-spaced points. Female and male curves were evaluated separately, and their pointwise arithmetic mean was analyzed as an additional summary rather than being fitted as a pooled-data model. For the developmental WMV landmark, each calibrated median curve was differentiated analytically with respect to log postconceptional age, and the maximum fitted slope was identified from the common lower support through 40 postnatal years. Female and male derivative curves were averaged pointwise before extracting the summary landmark; the two landmark ages themselves were not averaged. This estimand represents the maximum fitted slope on the log-age axis, not maximum volumetric change per week. Other search windows extended from the common lower support to birth for the fetal MD maximum and FA minimum, from birth to 40 postnatal years for early postnatal structural maxima, and from 5 to 60 postnatal years for the adult FA maximum and MD minimum. The 40-year cutoff was operational, not biological. A full-support WMV derivative was retained only as a diagnostic because structural calibration was discontinuous beyond its upper fitted support. For standard extrema, descriptive near-extremum intervals were defined as the contiguous ages within 0.1% of the within-window dynamic range; for the WMV derivative, the near-maximum interval used 0.1% of the absolute maximum slope. Paired fetal contrasts compared the timing of the WMV slope maximum with the timing of the MD maximum and FA minimum.

Sampling uncertainty was assessed using 1,000 replicates of a stratified nonparametric participant-cluster bootstrap. Canonical participant identifiers were defined within dataset families, and sampling with replacement was stratified by dataset family, sex and modality availability. A selected participant’s multiplicity was applied across all available structural, FA and MD observations, and all repeated acquisitions were retained. The 29 canonical identifiers with discordant structural and diffusion sex metadata were retained in the point estimates and represented as separate structural and diffusion bootstrap clusters. The published external structural reference was held fixed, whereas WMV calibration, the FA and MD GAMLSS models, diffusion post-fit smoothing and diffusion calibration were re-estimated in every replicate. Bootstrap landmarks were evaluated on the locked full-data common-support grid. For the developmental WMV-slope analysis, the same deterministic 1,000 participant draws were used; WMV calibration was re-estimated, and the resulting WMV landmark was paired within each replicate with the corresponding FA and MD landmarks. Two-sided 95% percentile bootstrap confidence intervals were calculated from these within-replicate landmark differences and are conditional on the fixed external structural reference, observed dataset and site composition, and selected model specifications. Ordering proportions were interpreted as resampling-stability summaries rather than *P* values or probabilities that an ordering is true.

For the standard-extremum timing analysis, six alternative procedural settings examined the full common support, linear rather than natural-spline interpolation, 2,048- and 8,192-point grids, an adult window of 10–50 years with a WMV window of 0–30 years, and an adult window of 10–70 years with a WMV window of 0–60 years. Twelve alternative model specifications varied structural calibration degrees of freedom (3, 4, 5, 6 and 9), diffusion post-fit smoothing degrees of freedom (10 and 14), diffusion calibration degrees of freedom (5 and 9), diffusion location-spline degrees of freedom (16 and 18), and the handling of the 29 sex-metadata conflicts.

WMV-slope sensitivity analyses used 2,048- and 8,192-point grids; upper search limits of 1, 2, 5 and 60 postnatal years; WMV-only lower support; structural calibration degrees of freedom of 5 and 9; and a symmetric finite-difference derivative. A derivative with respect to chronological week was evaluated as a scale diagnostic. The full-support diagnostic was not interpreted as a lifespan maximum.

To assess whether the fetal MD–FA and postnatal WMV–FA–MD orderings depended on any single dataset family, we repeated the point-estimation analysis 48 times, each time omitting one family simultaneously from all available structural, FA and MD data. In each refit, we re-estimated the WMV calibration and the FA and MD models together with their post-fit smoothing and calibration, recomputed the common age support, and retained the same landmark definitions and search windows. We recorded failed or unsupported refits, whether the ordering was preserved, and changes in landmark ages and lags relative to the full-data estimates. These leave-one-dataset-family-out results quantify the influence of individual dataset families; they are not confidence intervals and do not replace the participant-cluster bootstrap.

### 5. Clinical deviation analyses

In this section, we present the analytical framework we developed for rigorous clinical deviation analyses based on the constructed normative trajectories for macrostructural and microstructural measurements. The framework integrates procedures for quantifying individual clinical deviations, summarizing overall deviation across measurements, and comparing participant groups.

#### 5.1 Individual centile scoring

For each clinical scan, we derived centile scores to quantify deviations of macrostructural and microstructural measurements from the constructed normative trajectories. Let 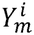 denote the observed value of measure *m* for scan *i*, with transformed age *Ã*^*i*^ and sex *S*^*i*^. For macrostructural measures, NeuroLS-derived measurements were directly projected onto the corresponding calibrated normative centile trajectories. We define 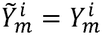 for these measurements. For mean and median white matter FA and MD, site-adjusted measurements 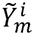 obtained as described above, were projected onto the corresponding microstructural normative trajectories.

For each measure *m*, let *C*_*m,τ*_(*Ã,S*) denote the normative trajectory at centile level *τ*. The individual centile score 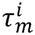 was defined as the centile level whose age- and sex-specific normative trajectory matched the observed or site-adjusted measurement 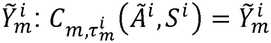. In practice, 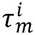was obtained by interpolation across the fitted centile trajectories. The centile score was then represented on the probability scale as 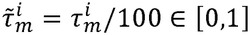. Under this representation, 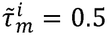 corresponds to the normative median for the same age and sex as scan *i*. Scores closer to 0.5 indicate less evident deviation from the healthy population, whereas scores approaching 0 or 1 indicate increasingly strong deviations below or above the expected range, respectively. These individual centile scores were used to characterize measure-specific deviations and to construct the normative deviation index for evaluating overall anatomical deviation.

#### 5.2 Normative deviation index

To summarize the overall magnitude of anatomical deviation across measures, we derived a subject-level normative deviation index (NDI) from the age- and sex-specific centile scores. For subject *i* and measure *m*, let 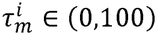 denote the normative centile score expressed on the percentage scale, and define 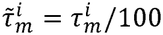. We first converted each centile score to a standardized deviation score using the inverse standard normal transformation: 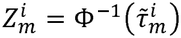 This transformation places all measures on a common standardized scale relative to the age- and sex-specific normative distribution. It also accounts for the nonlinear nature of centile ranks: for example, the difference between the 75th and 99th centiles represents a larger deviation than the difference between the 50th and 75th centiles.

For each subject, we summarized deviations across the selected set of valid macrostructural and microstructural measures. Let *ℳ*_*i*_ denote the set of available measures for subject *i*, and let *M*_*i*_ = |*ℳ*_*i*_|. The NDI was defined as the root mean square of the standardized deviations:

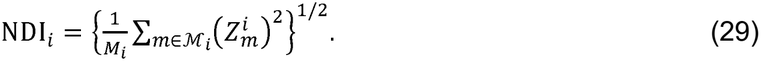

In Eq. (29), squaring the standardized deviation scores ensures that deviations in both lower and upper directions contribute positively to NDI rather than canceling each other. Taking the square root returns the summary to the original standardized-deviation scale. Higher NDI values indicate greater overall anatomical deviation from the age- and sex-specific normative distribution.

For the calibrated normative distribution, each standardized deviation score 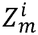 is expected to follow *N*(*0,1*) in the healthy population. If 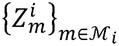 are additionally independent across measures, then the sum of squared deviations follows a chi-square distribution: 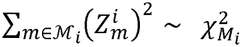i. Thus, 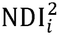 has expectation 1 under the healthy reference distribution. However, because NDI is defined after taking the square root, the expected value of NDI_*i*_ for healthy individuals is slightly below 1:

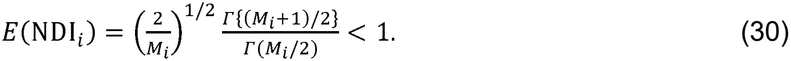

Since the chi-square distribution is right-skewed, the median of a chi-square variable is smaller than its mean. Therefore, the median of NDI_*i*_ is smaller than *E*(NDI_*i*_) and is thus also slightly below 1. As a result, values near but slightly below 1 are expected for healthy individuals, whereas values substantially above 1 indicate increased overall deviation across the selected measures.

Unlike centile Mahalanobis distance, NDI does not require estimating the covariance structure among measures, which can be unstable in smaller clinical cohorts. This makes NDI a robust and interpretable multi-modal summary measure for comparing overall anatomical deviation across individuals, clinical groups, and measurement domains.

#### 5.3 Permutation testing for group comparisons

Permutation tests were used for group comparisons^102^, including comparisons between clinical and age-matched healthy participants, comparisons between clinical conditions (e.g., AD vs MCI), and comparisons between females and males within diagnostic groups. For each comparison, group labels were randomly shuffled for multiple permutations while preserving the original group sizes. The group difference was recomputed for each permutation to construct the null distribution. The observed group difference was then evaluated against the permutation-based null distribution to obtain the p-value, reflecting how extreme the observed difference was under the null hypothesis in the prespecified direction of comparison.

## Data availability

Summary information for the datasets included in this study is provided in ***Supplementary Tables S1-S5***. Publicly available datasets can be accessed through their respective repositories, with access links and application information listed in ***Supplementary Data I***. Access to non-public MRI datasets is subject to the data-use agreements and application procedures established by the corresponding primary studies or participating institutions.

## Code availability

All code supporting this study is publicly available, including NeuroLS preprocessing, training and inference pipelines, pretrained model weights, normative modelling code, centile-score calculation, and computation of the normative deviation index (NDI), at https://github.com/ATHOSD/NeuroLS

## Acknowledgements

We thank all participants and their families, and the investigators and staff of the contributing studies and data repositories. We thank Eswar Damaraju of Children’s Healthcare of Atlanta (CHOA) for facilitating access to the fetal MRI data used in this study.

## Author contributions

Y.W. conceived, designed and supervised the study, interpreted the results, and reviewed and edited the manuscript. R.L. curated the data, developed the methods, performed the analyses, prepared the visualizations, and drafted the manuscript. Y.T.W. contributed to method development, formal analysis, and manuscript drafting. D.Z. contributed to data acquisition and organization, preparation of the Supplementary Information, and deployment of the code and associated resources on the project website. X.L. contributed to data organization and curation. J.L. implemented and evaluated the comparison methods. Y.G. and J.E.P. contributed to interpretation of the results and revision of the manuscript. C.H. contributed to interpretation of the results. A.E.G.-Y. and A.R.M.-R. contributed to clinical data acquisition and provided clinical expertise. F.-C.Y. developed and provided the DSI Studio software and contributed to data access and processing support. E.D. and E.N. contributed to data acquisition and curation. All authors reviewed and approved the final manuscript.

## Extended Data Figures

**Extended Data Fig. 1.**
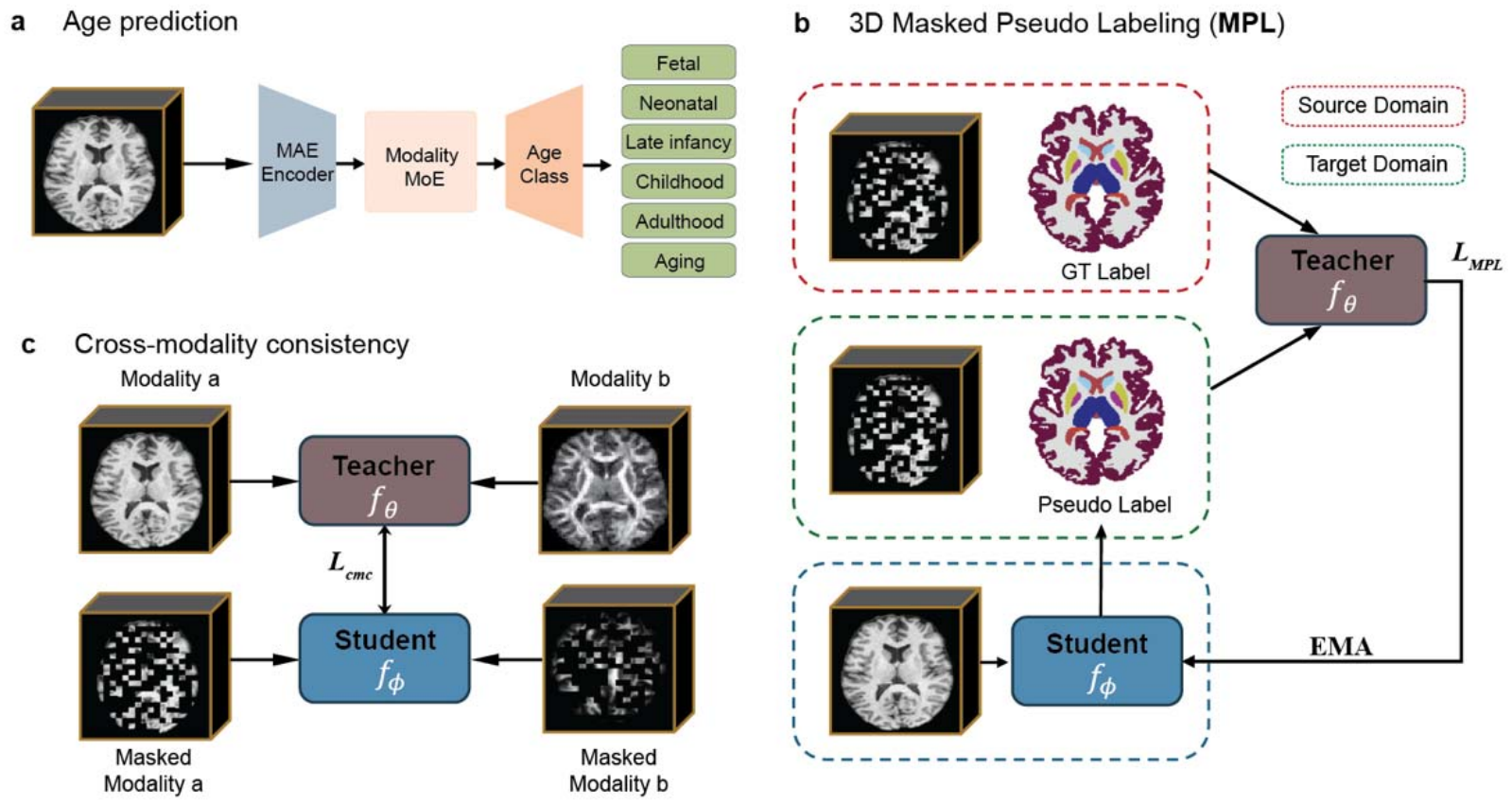
Age-aware and domain-adaptive strategies for downstream lifespan brain segmentation. **a)** Age-prediction module used during inference. Each test scan is processed by the pretrained masked autoencoder (MAE) encoder and modality mixture-of-experts (MoE) module, followed by an age decoder that assigns the scan to one of six lifespan stages: fetal, neonatal, late infancy, childhood, adulthood, or aging. The predicted stage is used as an age prior to guide age-aware segmentation. **b)** Three-dimensional masked pseudo-labeling (MPL) for domain-adaptive segmentation training. The student network is optimized using labeled source-domain scans and their ground-truth annotations, together with masked target-domain scans and pseudo-labels generated by the teacher network. The teacher processes unmasked target-domain scans, and its parameters are updated as an exponential moving average (EMA) of the student parameters. **c)** Cross-modality consistency training. Random paired scans of the same subject acquired using two MRI modalities are processed in their original and masked forms by the student and teacher networks. A cross-modality consistency loss encourages anatomically consistent segmentation predictions across MRI contrasts and improves robustness to modality-specific differences.

**Extended Data Fig. 2.**
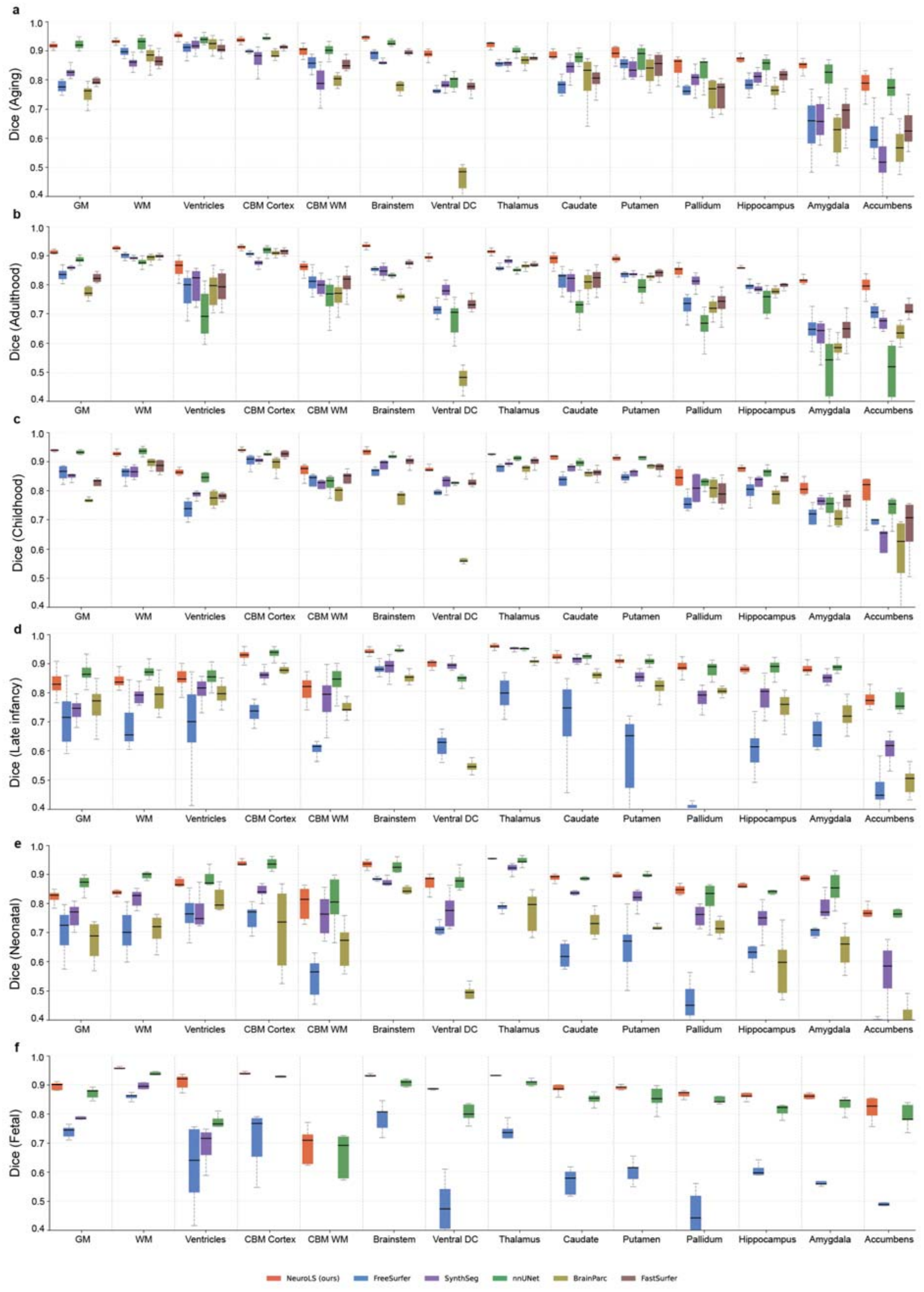
In-domain anatomical segmentation performance across the human lifespan. **a–f)** Label-wise Dice scores for NeuroLS and comparison methods on the in-domain testing splits for the **a)** aging, **b)** adulthood, **c)** childhood, **d)** late-infancy, **e)** neonatal and **f)** fetal cohorts. NeuroLS was compared with FreeSurfer, FastSurfer, SynthSeg, BrainParc and nnU-Net, with each method evaluated within its applicable input domain and its outputs mapped to the common 14-label anatomical protocol when a corresponding label was available. The protocol included cortical gray matter (GM), cerebral white matter (WM), ventricles, cerebellar cortex, cerebellar white matter, brainstem, ventral diencephalon (ventral DC), thalamus, caudate, putamen, pallidum, hippocampus, amygdala and accumbens. FastSurfer was not evaluated in the fetal, neonatal or late-infancy cohorts, and BrainParc was not evaluated in the fetal cohort because these methods were not applicable to those developmental stages. SynthSeg results are not shown for structures without directly corresponding individual output labels under the harmonized protocol, including separate cerebellar cortex and cerebellar white matter labels, ventral DC and several individual subcortical structures. Box plots show the distribution of Dice scores across subjects for each anatomical label, with center lines indicating medians, boxes indicating interquartile ranges and whiskers indicating the observed range. Detailed normalized surface Dice (NSD) results are provided in ***Table S10*** and ***Supplementary Data II***, and representative segmentation visualizations are shown in ***Figs. S2–S7***.

**Extended Data Fig. 3.**
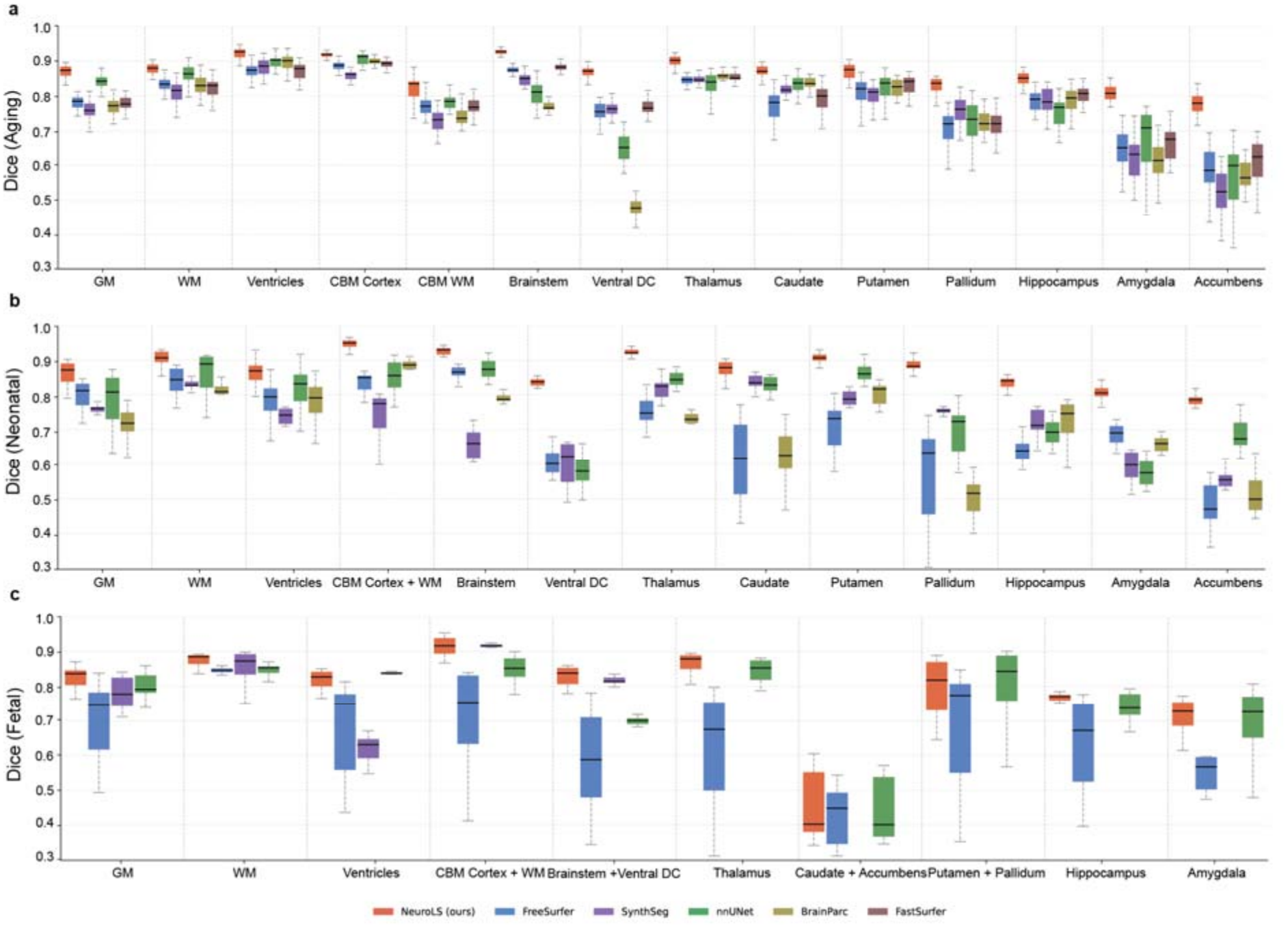
Out-of-domain segmentation performance across aging, neonatal and fetal cohorts. **a–c)** Label-wise Dice scores for NeuroLS and comparison methods on independent out-of-domain datasets: **a)** the aging cohort from ADNI, **b)** the neonatal cohort from M-CRIB and **c)** the fetal cohort from the CRL 2025 atlas. NeuroLS was compared with FreeSurfer, FastSurfer, SynthSeg, nnU-Net and BrainParc, with each method evaluated only where applicable. For the aging and neonatal cohorts, predicted segmentations were mapped to the common 14-label anatomical protocol. The CRL 2025 fetal atlas uses a coarser labeling scheme than the 14-label protocol; therefore, corresponding NeuroLS predictions were merged before evaluation. Specifically, cerebellar cortex and cerebellar white matter were combined, brainstem and ventral diencephalon were combined, caudate and accumbens were combined, and putamen and pallidum were combined. Dice scores were then calculated using these harmonized labels to enable direct comparison with the CRL 2025 reference annotations. Box plots show the distribution of Dice scores across subjects for each anatomical label, with center lines indicating medians, boxes indicating interquartile ranges and whiskers indicating the observed range. Detailed normalized surface Dice (NSD) results are provided in ***Table S11*** and ***Supplementary Data III***, and representative segmentation visualizations are shown in ***Figs. S8–S10***.

**Extended Data Fig. 4.**
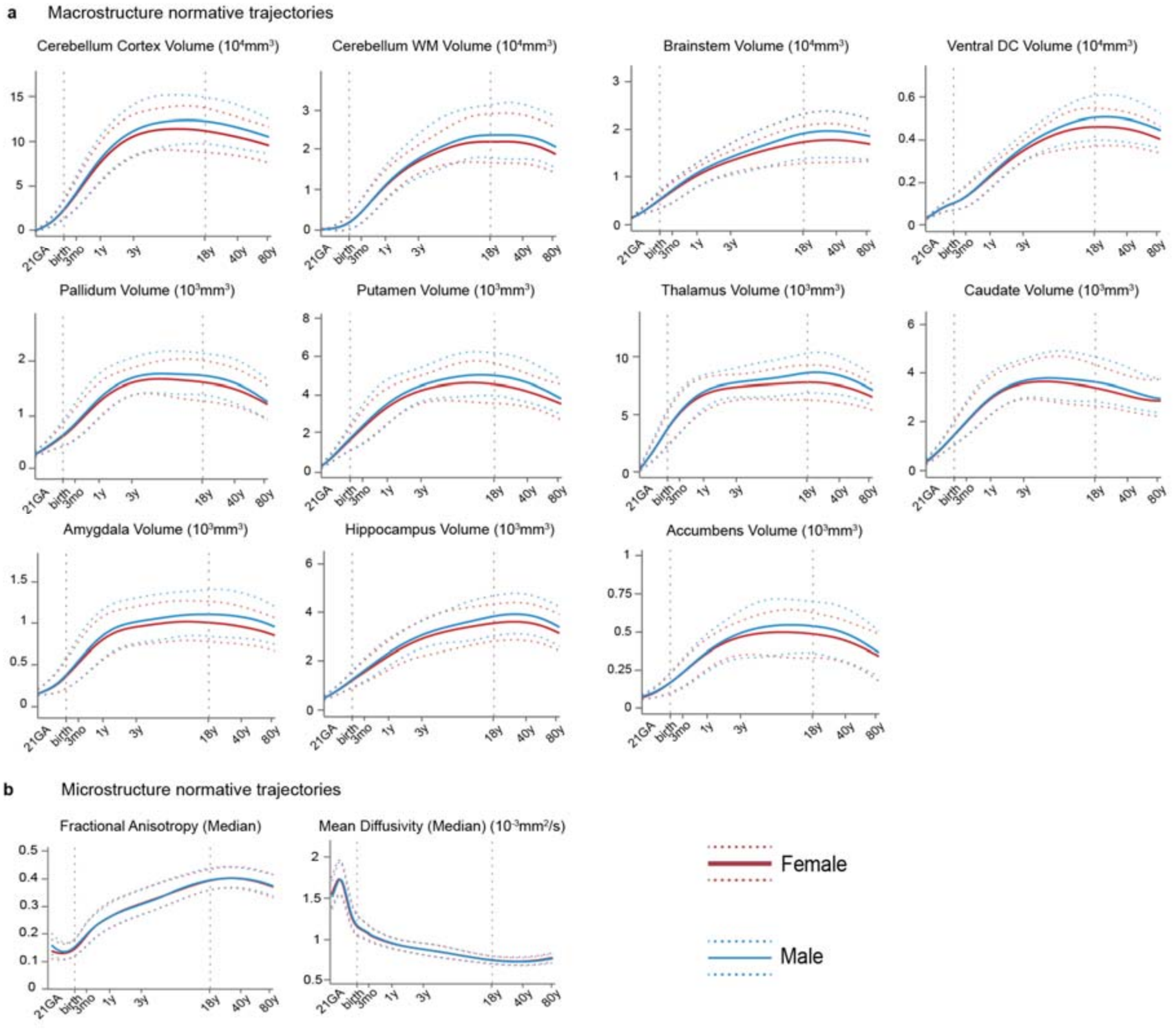
Additional normative trajectories of regional macrostructural and microstructural brain measures across the lifespan. **a**,**b)** Sex-specific normative trajectories from the healthy reference datasets (***Table S4***) complement the global measures shown in ***Fig. 3a,b***. **a)** Additional macrostructural measures include cerebellar gray matter, cerebellar white matter, brainstem, ventral diencephalon, pallidum, putamen, thalamus, caudate, amygdala, hippocampus and accumbens volumes. **b)** Additional microstructural measures include median white matter FA and MD. Females are shown in red and males in blue. Normative trajectories were estimated using generalized additive models for location, scale and shape with location–scale calibration, as described in ***Method 4***; solid lines indicate the median trajectories and dotted lines indicate the 1st and 99th centiles.

**Extended Data Fig. 5.**
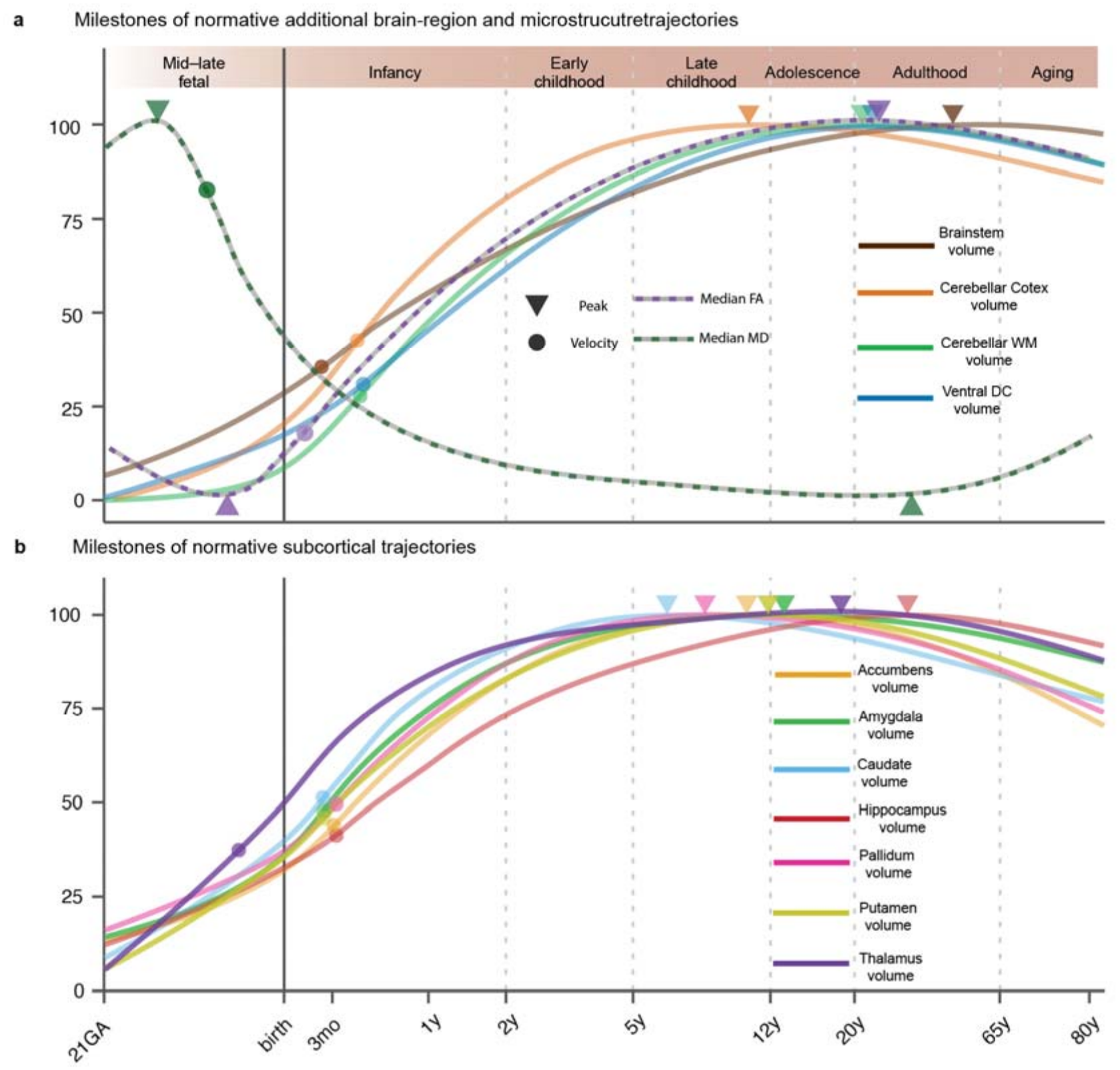
Additional lifespan milestones of regional macrostructural and subcortical brain measures. This figure complements the global lifespan milestones shown in ***Fig. 3c*. a)** Graphical summary of milestones derived from the median normative trajectories of additional regional measures, including brainstem, cerebellar cortex, cerebellar white matter and ventral diencephalon volumes, together with median white matter FA and MD. **b)** Region-specific lifespan milestones for subcortical volumes, including accumbens, amygdala, caudate, hippocampus, pallidum, putamen and thalamus. Triangles indicate the ages at which the fitted median trajectories reached their maxima or minima, and circles indicate the ages of peak growth velocity, defined from the first derivative of each trajectory. Age is shown on a logarithmic scale for visualization, and vertical dashed lines indicate major developmental stages across the lifespan.

**Extended Data Fig. 6.**
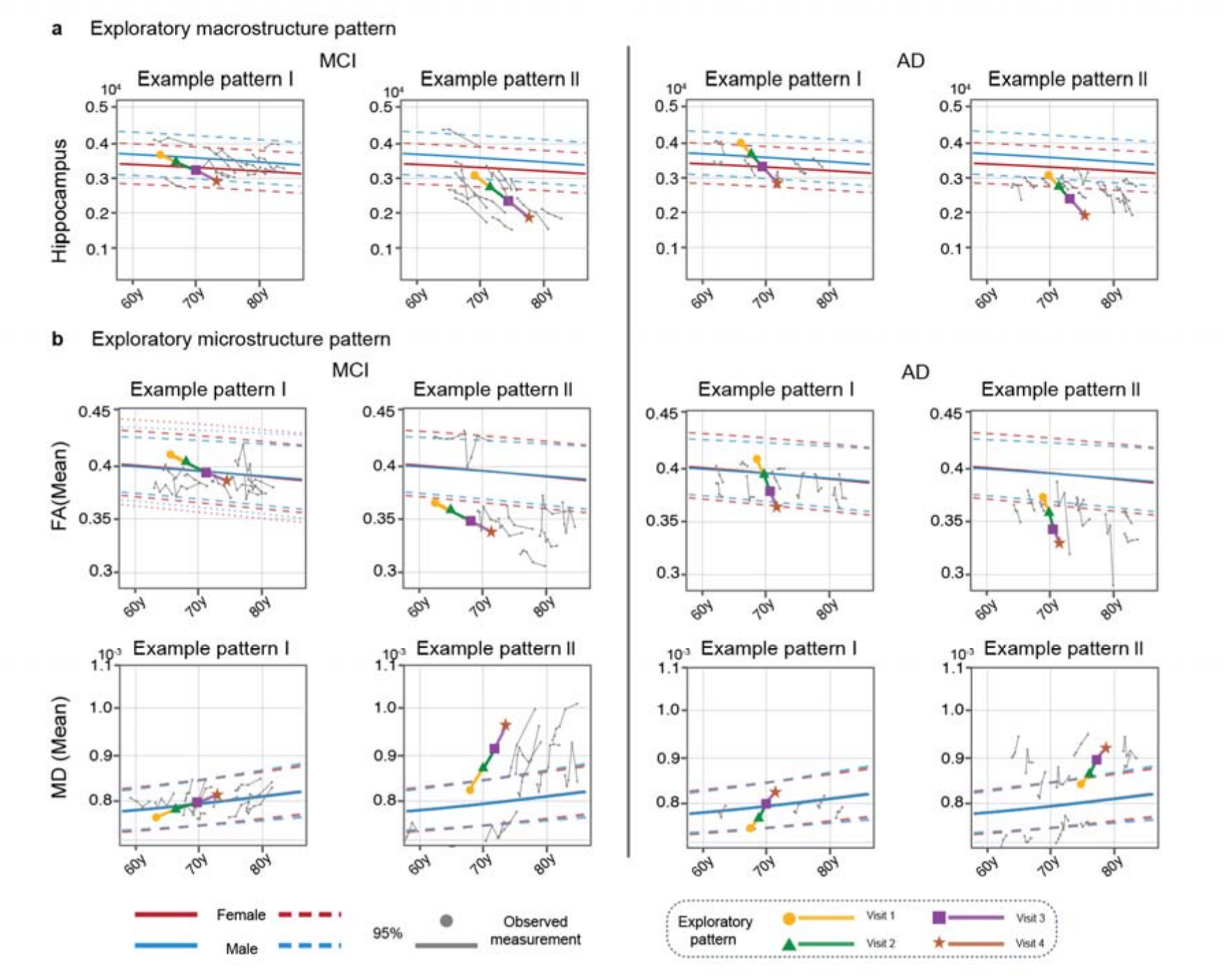
Exploratory longitudinal macrostructural and diffusion-derived profiles in mild cognitive impairment and Alzheimer’s disease relative to normative lifespan trajectories. Longitudinal MRI measurements from participants with mild cognitive impairment (MCI) and Alzheimer’s disease (AD) are shown relative to age- and sex-specific normative trajectories. For each measurement, the left two columns show example patterns I and II in MCI, and the right two columns show the corresponding examples in AD. **a)** Hippocampal volume illustrates two courses in each cohort: pattern I remained relatively close to the reference trajectory, whereas pattern II declined more steeply and became progressively lower relative to the reference. **b)** Mean white matter FA showed a comparable contrast: pattern I remained close to the reference trajectory, whereas pattern II declined more steeply and became progressively lower relative to the reference. For MD, pattern I broadly followed the expected age-related trajectory, whereas pattern II increased more rapidly and became progressively elevated. The example AD profiles showed analogous courses but appeared to have steeper hippocampal and FA declines over shorter intervals than those in MCI. These profiles are descriptive examples; no clustering algorithm or statistical subgroup classification was applied. Gray points and connecting lines show observed subject-level longitudinal measurements. Colored lines highlight the example profiles; orange circles, green triangles, purple squares, and brown stars denote visits 1–4, respectively. Solid red and blue lines show female and male median normative trajectories, respectively, and dashed lines show the corresponding 95% normative intervals. The macrostructural analyses included 39 MCI and 29 AD participants, and the diffusion-derived analyses included 60 MCI and 21 AD participants.

