## Supplemental for "A Multimodal MRI Foundation Model Unifies Lifespan Brain Charts and Maps Clinical Deviations"

### Supplementary Information (SI)

#### Contents



- S1. Database details
- S2. Foundation model architecture
- S3. Training and fine-tuning settings
- S4. Segmentation benchmarking across lifespan cohorts
- S5. Additional results on normative multimodal brain trajectories
- S6. Clinical applications of centile scores
- S7. Longitudinal clinical deviation profiles

### S1. Datasets Description

**ABCD: Adolescent Brain Cognitive Development Study**[1] is a large-scale longitudinal neuroimaging and behavioral study designed to track brain development and child health across the United States. Participants were enrolled at ages 9–10 years across 21 research sites and are followed prospectively into early adulthood. The study collects multimodal neuroimaging data including T1-weighted (T1w), T2-weighted (T2w), and diffusion-weighted (DWI) imaging. In this study, we utilized data from 11,299 subjects with 14,661 T1w, 14,419 T2w, and 19,632 DWI scans.

**ABIDE: Autism Brain Imaging Data Exchange**[2] is a cross-sectional multi-site initiative that aggregates resting-state fMRI and structural MRI data from individuals with autism spectrum disorder (ASD) and typically developing controls across multiple independent research laboratories worldwide. In this study, we utilized data from ABIDE (1,102 subjects, 1,102 T1w scans) and ABIDE2 (1,082 subjects, 1,121 T1w and 139 DWI scans), spanning ages 5–64 years.

**ADHD-200: ADHD-200 Global Competition**[3] is a grassroots multi-site initiative dedicated to accelerating understanding of the neural basis of ADHD through open data sharing. It aggregates resting-state fMRI and structural MRI data from typically developing individuals and children and adolescents with ADHD across 8 independent imaging sites, accompanied by phenotypic information including diagnostic status, dimensional ADHD symptom measures, age, sex, IQ, and lifetime medication status. In this study, we utilized data from 869 subjects with 869 T1w scans spanning ages 7–26 years.

**ADNI: Alzheimer’s Disease Neuroimaging Initiative**[4] is a longitudinal natural history study whose primary purpose is to inform the design of therapeutic trials in Alzheimer’s disease. Along with longitudinal clinical, PET, biofluid, and genetic information, MRI data is one component of the comprehensive dataset collected in participants. Data collection spans three phases: ADNI-1 (2004–2009) on 1.5T scanners using T1-weighted and dual-echo T2-weighted sequences; ADNI-GO/ADNI-2 (2010–2016) on 3T scanners with additional FLAIR and T2*-weighted imaging; and ADNI-3 continuing exclusively on 3T scanners with updated protocols. In this study, we utilized data from 960 subjects with 1864 T1w scans and 724 DWI scans spanning ages 56–96 years.

**AOMIC: The Amsterdam Open MRI Collection (AOMIC)**[5] is a set of three multimodal 3T MRI datasets collected at the University of Amsterdam, comprising structural (T1-weighted), diffusion-weighted, and resting-state and task-based functional BOLD MRI data, alongside detailed demographics and psychometric variables from healthy participants. Data from all three datasets were acquired on the same Philips 3T scanner with a 32-channel head coil, though the scanner underwent several hardware upgrades between studies. The ID1000 dataset was scanned on the “Intera” version, PIOP1 on the upgraded “Achieva” version, and PIOP2 on the further upgraded “Achieva dStream” version. The ID1000 dataset (N=928) consists of a sample representative of the general Dutch population in terms of educational level, collected between 2010 and 2012, with each session including three T1-weighted and three diffusion-weighted scans. The PIOP1 (N=216) and PIOP2 (N=226) datasets consist of university students recruited at the University of Amsterdam and the Amsterdam University of Applied Sciences. In this study, we utilized data from 928 subjects with 928 T1w and 925 DWI scans (ID1000) and 216 subjects with 216 T1w and 211 DWI scans (PIOP1) spanning ages 18–26 years.

**BANDA: Boston Adolescent Neuroimaging of Depression and Anxiety**[6] is a multi-site cross-sectional neuroimaging study designed to investigate the neural correlates of anxiety and depressive disorders in adolescence, as part of the Connectomes Related to Human Diseases (CRHD) initiative under the Human Connectome Project framework, guided by the RDoC framework. The study recruited 225 adolescents across Massachusetts General Hospital, McLean Hospital, Boston University, and MIT, of whom 180 are expected to have a current DSM-5 diagnosis of anxiety and/or depression. All imaging was conducted at the Athinoula A. Martinos Center for Biomedical Imaging at Massachusetts General Hospital on a Siemens 3T Prisma scanner with a 64-channel head coil, collecting structural, diffusion, and resting-state and task-based fMRI, alongside comprehensive clinical and neuropsychological assessments. In this study, we utilized data from 203 subjects with 203 T1w and 203 T2w scans spanning ages 14–17 years.

**BCP: Baby Connectome Project**[7] is a longitudinal neuroimaging study aimed at characterizing brain development and connectivity from birth through early childhood. Data were collected at two sites (University of North Carolina and University of Minnesota) using Siemens 3T Prisma scanners with 32-channel head coils, acquiring T1-weighted, T2-weighted, diffusion, and resting-state fMRI data. In this study, we utilized data from 369 subjects with 891 T1w, 832 T2w, and 530 DWI scans spanning ages 0–7 years.

**Bilingualism: Bilingualism and the Brain**[8] is a cross-sectional neuroimaging dataset designed to investigate the neurological effects of individual language differences in bilingual adults. The dataset includes structural MRI, diffusion MRI, resting-state fMRI, and task-based fMRI acquired during a Flanker task, along with demographic and behavioral measures. Data were collected from healthy bilingual adults using a Siemens 3T MAGNETOM Prisma_fit scanner with a 32-channel head coil. In this study, we utilized data from 64 subjects with 64 T1w and 64 DWI scans spanning ages 18–52 years.

**BOLD_var: BOLD Variability during Cognitive Control for an Adult Lifespan Sample**[9,10,11,12,13] is a cross-sectional multimodal neuroimaging dataset designed to investigate how age-related differences in brain function influence cognitive control across adulthood. Data were collected from 2016 to 2019 at Baycrest Health Sciences in Toronto, Canada, using a Siemens Trio 3T scanner, acquiring T1-weighted, T2-weighted, diffusion, resting-state and task-based fMRI data. Tasks included a go/no-go task (inhibition), a letter categorization task (task switching), and an n-back task (working memory). In this study, we utilized data from 158 subjects with 158 T1w and 153 DWI scans spanning ages 20–86 years.

**BTC_preop: Brain Tumor Connectomics Preoperative Dataset**[14] is a dataset comprising preoperative multimodal MRI data from brain tumor patients and healthy controls, collected at Ghent University Hospital, Belgium. The dataset includes 11 glioma patients, 14 meningioma patients, and 11 healthy control subjects. MRI acquisitions include T1-weighted (MPRAGE) structural, resting-state fMRI, and multi-shell HARDI diffusion-weighted imaging, alongside cognitive assessments using the Cambridge Neuropsychological Test Automated Battery (CANTAB) and demographic and emotional functioning questionnaires. In this study, we utilized data from 36 subjects with 36 T1w and 36 DWI scans spanning ages 31–77 years.

**CANDI: Child and Adolescent NeuroDevelopment Initiative**[15] is a structural MRI dataset designed to support research on typical brain development, psychiatric disorders, and neuroanatomical differences across diagnostic groups in children and adolescents. In this study, we utilized data from 13 subjects with 13 T1-weighted scans spanning ages 5–15 years for segmentation fine-tuning.

**CCNP: Chinese Color Nest Project**[16,17] is a longitudinal multimodal neuroimaging cohort designed to create normative charts for brain structure and function across the human lifespan and to examine age-related changes in brain imaging measures in relation to behavioral, cognitive, and emotional assessments using an accelerated longitudinal design. Data were collected at two sites: Southwest University in Chongqing, China (CCNP-SWU, 2013–2017) and the Chinese Academy of Sciences in Beijing, China (CCNP-CAS, initiated 2018). The developing phase of CCNP (devCCNP) targets children and adolescents aged 6–18 years across 12 age cohorts with three repeated measurements at approximately 15-month intervals. MRI data were acquired on a Siemens Trio 3T scanner at CCNP-SWU and a GE Discovery MR750 3T scanner at CCNP-CAS, collecting T1-weighted structural and resting-state fMRI images. In this study, we utilized data from 72 subjects with 72 T1w scans spanning ages 6–17 years.

**CHBMP: Cuban Human Brain Mapping Project**[18] is a cross-sectional multimodal neuroimaging dataset collected from 2004 to 2008 as a subset of a larger stratified random sample from La Lisa municipality in Havana, Cuba. Data were acquired on a 1.5T Siemens MAGNETOM Symphony scanner from healthy young and middle-aged participants, including structural MRI, diffusion MRI, and high-density resting-state EEG alongside cognitive and demographic assessments. In this study, we utilized data from 253 subjects with 181 T1w and 178 DWI scans spanning ages 18–68 years.

**CHOA-Fetal: Children’s Healthcare of Atlanta Fetal Dataset** is an in-house fetal neuroimaging dataset comprising T2-weighted MRI scans collected at Children’s Healthcare of Atlanta. In this study, we utilized data from 1,028 subjects with 1,028 T2w scans spanning gestational ages 21–39 weeks

**CHOA-HIE: The Children’s Healthcare of Atlanta Infant Dataset** is an in-house clinical neonatal and infant neuroimaging dataset collected at Children’s Healthcare of Atlanta, including infants with hypoxic–ischemic encephalopathy and other neonatal clinical indications. The dataset includes multi-contrast MRI acquisitions, including T1-weighted, T2-weighted, and FLAIR scans. In this study, we utilized data from 355 subjects with available T1w scans.

**China_fake_news: China's Social Fake News Database with Brain Structural, Functional, and Behavioural Measures**[19] is a multimodal neuroimaging dataset designed to investigate the neural mechanisms underlying fake news processing and sharing behavior in a Chinese social-lifestyle context. Data were collected at the Brain Imaging Center at Southwest University, Chongqing, China. A total of 43 college students (29 females, mean age $20.79 \pm 1.49$ years) participated, viewing and evaluating 120 news articles (60 fake, 60 true) during MRI scanning. MRI data were acquired using a 3T Siemens Prisma scanner with a 64-channel head coil, collecting T1-weighted structural, resting-state fMRI, and two runs of task-based fMRI. In this study, we utilized data from 39 subjects with 39 T1w scans spanning ages 18–23 years.

**Colin: Colin27 Brain Atlas** (Holmes et al., 1998)[20] is a high-resolution T1-weighted MRI brain template developed at the Montreal Neurological Institute to provide improved anatomical definition compared with the original MNI305 average. The atlas was created by scanning a single individual 27 times, linearly registering the images, and averaging them to generate a high signal-to-noise structural template. In this study, we used the Colin27 T1-weighted image together with our manually curated anatomical segmentation labels for segmentation fine-tuning.

**creativity_pred: Neuroimaging Predictors of Creativity in Healthy Adults**[21] is a cross-sectional multimodal neuroimaging dataset designed to investigate the neural correlates of individual differences in creativity. Data were collected from healthy young adults at Queen's University in Kingston, Canada, using a Siemens 3T MRI scanner, acquiring T1-weighted, T2-weighted, diffusion, and resting-state fMRI data, alongside a comprehensive battery of creativity and intelligence assessments. In this study, we utilized data from 66 subjects with 66 T1w, 66 T2w, and 66 DWI scans spanning ages 22–35 years.

**CRL-2025: The CRL-2025 fetal brain atlas**[**?**] is a spatiotemporal 4D fetal brain MRI atlas designed to characterize typical in-utero brain development between 21 and 37 gestational weeks. The atlas was constructed from MRI scans of 159 fetuses with typically developing brains using a diffeomorphic deformable registration framework integrated with age-based kernel regression. (Bagheri et al., 2025)-2025 provides detailed tissue segmentations, transient white matter compartments, and parcellation into 126 anatomical regions, offering enhanced anatomical detail compared with the earlier CRL-2017 atlas. The release also includes processed subject-level fetal MRI data, a re-released CRL diffusion MRI atlas with updated tissue segmentations and labels, and FetalSEG, a deep learning-based tool for multiclass fetal brain MRI segmentation. In this study, we utilized data from 159 subjects with fetal T2-weighted scans, together with 17 T2-weighted atlas images and 17 diffusion MRI atlas images spanning 21–37 gestational weeks.

**CUD-WM: White Matter Deficits in Cocaine Use Disorder**[22] is a cross-sectional neuroimaging dataset designed to evaluate the neurotoxic effects of chronic cocaine use on white matter integrity in male and female cocaine users. The dataset includes 75 patients with cocaine use disorder (CUD) recruited during inpatient detoxification and drug rehabilitation treatment in southern Brazil, and 58 healthy controls with a similar age and socioeconomic background. Diffusion tensor imaging data were acquired on a 3T Signa GE scanner (GE Healthcare, Chicago, IL, USA) at the Brain Institute of Rio Grande do Sul, Brazil, alongside T1-weighted anatomical imaging and clinical assessments including the Addiction Severity Index and urine drug testing. In this study, we utilized data from 133 subjects with 133 DWI scans spanning ages 18–44 years.

**C-MIND: Cincinnati MR Imaging of NeuroDevelopment**[23] is a multi-site pediatric neuroimaging dataset developed through the Pediatric Functional Neuroimaging Research Network, led by the Pediatric Neuroimaging Research Consortium at Cincinnati Children's Hospital Medical Center (CCHMC) in collaboration with LONI at USC, the Brain Mapping Center at UCLA, Children's Hospital of Pittsburgh, and the University of Michigan, with support from NICHD. The study aimed to establish standardized pediatric neuroimaging protocols and characterize brain development from infancy through adolescence. Data were acquired on a 3T Philips Achieva scanner, including T1-weighted, T2-weighted, DTI, BOLD-fMRI, ASL perfusion imaging, and a concurrent ASL/BOLD-fMRI sequence. The cohort includes typically developing children for cross-sectional analyses, along with longitudinal data from infants, toddlers, and school-age children. In this study, we utilized data from 211 subjects with 300 T1w, 230 T2w, and 242 DTI scans spanning ages 0–19 years.

**DCAM: Dimensional Connectomics of Anxious Misery**[24] is a cross-sectional neuroimaging study designed to characterize brain circuitry associated with Negative Valence System (NVS) dimensions, particularly loss and responses to sustained threat, using the RDoC framework, as part of the Connectomes Related to Human Diseases (CRHD) initiative. The study recruited 199 patients with major depressive disorder and 49 healthy controls at the University of Pennsylvania. Imaging was conducted on a single Siemens 3T Prisma scanner using the HCP Lifespan protocol, collecting structural MRI, diffusion MRI, resting-state and task-based fMRI, arterial spin labeling, and high-resolution hippocampal T2 imaging, alongside comprehensive neuropsychological, clinical, and behavioral assessments. In this study, we utilized data from 246 subjects with 245 T1w, 246 T2w, and 216 DWI scans spanning ages 18–59 years.

**DESIGNER: Bilateral Ventral Pathways in Spanish-Speaking Early Readers**[25] is a cross-sectional neuroimaging dataset comprising T1-weighted, T2-weighted, and diffusion MRI data from monolingual Mexican Spanish-speaking children at prereading and early reading stages, collected at the Instituto de Neurobiología, Universidad Nacional Autónoma de México in Querétaro, Mexico, using a 3T GE DISCOVERY MR750 scanner. The study investigated white matter correlates of phonological awareness during early reading development. In this study, we utilized data from 61 subjects with 61 DWI scans spanning ages 6–9 years.

**dHCP: Developing Human Connectome Project**[26] is a longitudinal neuroimaging study focused on mapping early brain development in utero and during the neonatal period using high-resolution MRI. Funded by the European Research Council, data were acquired at the Evelina Newborn Imaging Centre using a 3T Philips Achieva system. All infants were scanned without sedation in an environment optimized for safe neonatal imaging, including a dedicated 32-channel receive coil, acoustic hood, and continuous monitoring by neonatal nursing staff, acquiring T1w, T2w, and DWI data. In this study, we utilized data from dHCP-Fetal (272 subjects, 208 T1w, 295 T2w, and 271 DWI scans, gestational ages 21–39 weeks) and dHCP-Infant (783 subjects, 709 T1w, 885 T2w, and 642 DWI scans, ages 0–5 months).

**FeTA: Fetal Tissue Annotation**[27] is a dataset and challenge focused on automated fetal brain segmentation from in utero MRI, providing annotated fetal brain images to advance prenatal neuroimaging methods. In this study, we utilized data from 76 subjects with 76 T2w scans spanning gestational ages 20–35 weeks.

**FIND: Fetal Imaging and Neurodevelopment Dataset**[28] is a longitudinal fetal neuroimaging dataset comprising high-resolution T2-weighted MRI scans collected at the University of Western Ontario to support research in fetal brain development, image analysis, and atlas construction. The dataset includes participants scanned at multiple time points during the third trimester. As of now, the FIND dataset is not publicly available. In this study, we utilized data from 48 subjects with 72 T2w scans spanning gestational ages 27–39 weeks.

**Functional_CONN: Functional Connectivity of Music-Induced Analgesia in Fibromyalgia**[29] is a cross-sectional case-control dataset designed to investigate the neural correlates of music-induced analgesia (MIA) in fibromyalgia (FM) patients. The study was conducted at the Instituto de Neurobiología, Universidad Nacional Autónoma de México (UNAM Juriquilla, Queretaro, Mexico), including 20 FM patients and 20 age- and sex-matched healthy controls, all women. MRI data were acquired using a 3T GE Discovery MR750 scanner with a 32-channel head coil, collecting T1-weighted structural and resting-state fMRI sequences across four runs before and after auditory conditions (self-chosen music and pink noise). In this study, we utilized data from 40 subjects with 40 T1w and 40 DTI scans spanning ages 21-70 years.

**GENDAAR: Gender Exploration of Neurogenetics and Development to Advanced Autism Research**[30] is a multi-site cross-sectional neuroimaging study designed to investigate sex-specific neurobiological and genetic factors in autism spectrum disorder (ASD). Led by Kevin Pelphrey at the University of Virginia, the study recruited a sex-balanced cohort of ASD participants and typically developing controls, along with unaffected siblings, collecting structural MRI, DTI, task-based and resting-state fMRI, EEG, and genetic data including copy number and single nucleotide variants. The study aimed to characterize sex differences in brain structure, function, and connectivity, and to relate genotype-phenotype correlations to ASD behavioral heterogeneity. In this study, we utilized data from 208 subjects with 144 T1w and 113 DTI scans spanning ages 7–18 years.

**gradCPT: Sustained Attention Task (gradCPT) Dataset using simultaneous EEG-fMRI and DWI**[31] is a multimodal neuroimaging dataset designed to investigate human attentional fluctuations using simultaneous electroencephalography (EEG), functional MRI, and diffusion-weighted imaging (DWI). The study was conducted at the Center for Neuroscience Imaging Research, N Center of Sungkyunkwan University in Suwon, South Korea. A total of 28 healthy adults (16 females) participated in a single session. MRI data were acquired using a 3T Siemens Magnetom Prisma with a 64-channel head coil, collecting T1-weighted structural, BOLD fMRI, and DWI sequences. In this study, we utilized data from 28 subjects with 28 T1w and 28 DWI scans spanning ages 19–42 years.

**habit: Characterizing Habit Learning in the Human Brain**[32] is a cross-sectional multi-modal neuroimaging dataset designed to investigate the neural mechanisms underlying habit formation and expression in humans. The study was conducted at the Strauss imaging center at Tel Aviv University, Israel. A total of 123 healthy participants (61 females) were randomly assigned to either a short training group (1-day, n=61) or an extensive training group (3-day, n=62), performing a free-operant task aimed to induce habitual behavior as a function of training duration. MRI data were acquired using a 3T Siemens Prisma scanner with a 64-channel head coil, collecting T1-weighted structural, diffusion-weighted (DWI), functional (task-fMRI), and resting-state fMRI sequences. In this study, we utilized data from 123 subjects with 212 T1w and 247 DWI scans spanning ages 18–39 years.

**HBCD: Healthy Brain and Child Development Study**[33] is a large-scale longitudinal study designed to characterize brain, cognitive, and behavioral development from the prenatal period through early childhood, with a particular focus on early environmental influences. Funded by multiple institutes within the National Institutes of Health, the study aims to enroll over 7,000 families across the United States and follows participants from pregnancy through early childhood via a nationwide consortium of research sites. The dataset includes multimodal neuroimaging alongside anthropometric measures, medical and family history, biospecimens, and evaluations of social, emotional, and cognitive function. In this study, we utilized data from 464 subjects with 235 T1w, 488 T2w, and 460 DWI scans spanning ages 0–8 months.

**HBN: Healthy Brain Network**[34] is a large-scale cross-sectional transdiagnostic pediatric study organized by the Child Mind Institute, aimed at creating an open biobank of data from 10,000 participants aged 5–21 years from the New York area. The dataset includes multimodal brain imaging (structural MRI, diffusion MRI, resting-state and naturalistic viewing fMRI), alongside electroencephalography, eye-tracking, voice and video recordings, genetics, and actigraphy, to better understand mental health and learning disorders. In this study, we utilized data from 1,729 subjects with 1,684 T1w, 560 T2w, and 1,179 DWI scans spanning ages 5–22 years.

**HCP-A: Human Connectome Project – Aging**[35] is a large-scale cross-sectional neuroimaging study recruiting over 1,200 healthy adults aged 36–100+ years across four acquisition sites using matched Siemens Prisma 3T scanners. It is an extension of the original HCP aimed at characterizing brain connectivity changes during typical aging, with a focus on three underrepresented groups: peri-menopausal women, individuals in the 36–44 year age range, and the oldest old (80+). MRI acquisitions include T1-weighted, T2-weighted, resting-state and task-based fMRI, diffusion, and arterial spin labeling, alongside comprehensive behavioral, cognitive, metabolic, hormonal, and genetic assessments. In this study, we utilized data from 725 subjects with 725 T1w, 725 T2w, and 720 DWI scans spanning ages 36–100 years.

**HCP-D: Human Connectome Project – Development**[36] is a large-scale cross-sectional and longitudinal neuroimaging study designed to chart developmental changes in brain connectivity in children, adolescents, and young adults aged 5–21 years. Data were acquired at four sites across the United States using 3T Siemens Prisma scanners, collecting T1-weighted, T2-weighted, diffusion, resting-state and task-based fMRI, and arterial spin labeling data. The study includes a longitudinal component focused on the pubertal period, alongside comprehensive behavioral, cognitive, hormonal, and biological assessments. In this study, we utilized data from 652 subjects with 652 T1w, 652 T2w, and 636 DWI scans spanning ages 6–22 years.

**HCP-ECP: Epilepsy Connectome Project**[37] is a multi-site cross-sectional neuroimaging study designed to characterize structural and functional brain connectivity abnormalities in temporal lobe epilepsy (TLE), as part of the Connectomes Related to Human Diseases (CRHD) initiative. The study recruited 140 healthy controls and 200 participants with idiopathic TLE across the Medical College of Wisconsin and the University of Wisconsin. MRI data were collected on GE MR750 3T scanners at both sites, including structural MRI, diffusion-weighted MRI, resting-state and task-based fMRI, alongside magnetoencephalography (MEG) and comprehensive neuropsychological and clinical assessments. In this study, we utilized data from 236 subjects with 478 T1w and 470 T2w scans spanning ages 18–60 years.

**HCP-EP: Human Connectome Project for Early Psychosis** is a multi-site cross-sectional neuroimaging study designed to characterize neural connectivity disruptions in early psychosis, as part of the Connectomes Related to Human Diseases (CRHD) initiative. The study focuses on both affective and non-affective psychosis within the first five years of initial psychotic symptom onset, recruiting 320 patients and 80 healthy controls across five sites in Boston and Indianapolis. All sites used a 3T Siemens Prisma scanner, collecting T1-weighted, T2-weighted, resting-state fMRI, and multi-shell diffusion MRI, alongside comprehensive clinical, cognitive, and behavioral assessments including the Positive and Negative Syndrome Scale and structured clinical interviews. In this study, we utilized data from 183 subjects with 180 T1w, 181 T2w, and 158 DWI scans spanning ages 16–35 years.

**HCP-PDC: Perturbation of the Depression Connectome by Fast-Acting Therapies**[38] is a longitudinal neuroimaging study designed to identify connectome-specific correlates and predictors of treatment outcome in patients with treatment-resistant depression, as part of the Connectomes Related to Human Diseases (CRHD) initiative. The study recruited 191 patients treated with electroconvulsive therapy (ECT), serial ketamine infusion, or total sleep deprivation, and 51 healthy controls at the University of California, Los Angeles. MRI data were acquired on a Siemens 3T Prisma scanner using sequences harmonized with the HCP-Aging protocol, including structural MRI, diffusion MRI, resting-state and task-based fMRI, and perfusion MRI, alongside comprehensive clinical, behavioral, and physiological assessments at baseline and post-treatment. In this study, we utilized data from 227 subjects with 226 T1w, 227 T2w, and 509 DWI scans spanning ages 20–76 years.

**HCP-VFL: Changes in Visual Cortical Connectivity Following Central Visual Field Loss** is a cross-sectional neuroimaging study designed to investigate neuroplastic mechanisms underlying adaptation to central vision loss in patients with macular degeneration, as part of the Connectomes Related to Human Diseases (CRHD) initiative. The study recruited 50 patients with age-related macular degeneration and 50 age-, gender-, and education-matched healthy controls at the University of Alabama at Birmingham. MRI data were acquired using the standard HCP protocol, including structural MRI, diffusion MRI, and resting-state fMRI, alongside retinotopy, optical coherence tomography, and behavioral measures of visual functioning. In this study, we utilized data from 68 subjects with 68 T1w, 68 T2w, and 60 DWI scans spanning ages 22–93 years.

**HCP-YA: Human Connectome Project – Young Adult**[39] is a large-scale neuroimaging study led by Washington University, University of Minnesota, and Oxford University, designed to systematically map macroscopic human brain circuits and their relationship to behavior and genetics in healthy young adults. Participants are adult twins and their non-twin siblings aged 22–35 years, enabling heritability analyses of brain connectivity. Data were acquired on a customized Siemens 3T Connectome Skyra scanner with a 32-channel head coil, collecting T1-weighted and T2-weighted structural MRI at 0.7 mm isotropic resolution, resting-state and task-based fMRI, and multi-shell diffusion MRI at 1.25 mm isotropic resolution, alongside comprehensive behavioral and genetic assessments. In this study, we utilized data from 1,097 subjects with 1,065 T1w, 610 T2w, and 1,065 DWI scans spanning ages 22–37 years.

**IBIS: Infant Brain Imaging Study**[40] is a longitudinal multi-site neuroimaging study conducted as part of the NIH-funded Autism Centers of Excellence (ACE) Network, led by Joseph Piven at the University of North Carolina at Chapel Hill. The study enrolled infants at high familial risk for autism spectrum disorder (ASD) — specifically younger siblings of autistic individuals — alongside low-risk controls, with MRI and DTI assessments at 6, 12, and 24 months of age. Data were acquired on Siemens 3T scanners across four clinical sites (University of North Carolina, University of Washington, Washington University in St. Louis, and Children’s Hospital of Philadelphia), with a Data Coordinating Center at the Montreal Neurological Institute. The study aimed to identify early brain biomarkers of ASD risk and inform strategies for early detection and intervention. In this study, we utilized data from 434 subjects with 871 T1w, 843 T2w, and 833 DTI scans spanning ages 0–2 years.

**Infant-PWMI: The Infant Periventricular White Matter Injury dataset**[41] is an in-house multimodal neuroimaging dataset collected between April 2013 and July 2019 at the First Affiliated Hospital of Xi’an Jiaotong University, China, designed to support early detection of cerebral palsy (CP) in infants. The dataset comprises 243 infant MRI cases, including 90 CP cases with periventricular white matter injury (PWMI), 32 non-CP cases with PWMI, and 121 healthy controls. Data were acquired on Philips 3.0T and 1.5T MRI scanners, including T1-weighted and T2-weighted sequences. In this study, we utilized data from 172 subjects with 172 T1w scans spanning ages 6–24 months.

**Inter-TVA: InterTVA**[42] is a multimodal MRI dataset designed to study inter-individual differences in voice perception and voice identification. The dataset includes T1-weighted structural, diffusion, resting-state fMRI, and task-based fMRI data acquired during a voice localizer task and a voice identification task. Data were collected from 40 healthy adults at the Centre IRM-INT, Marseille, France, using a Siemens Prisma 3T scanner. In this study, we utilized data from 40 subjects with 40 T1w, 40 T2w, and 40 DWI scans spanning ages 18–41 years.

**liege-pd: Liège Parkinson's Disease Dataset**[43] is a cross-sectional neuroimaging dataset designed to investigate nigrostriatal and extranigral white matter pathway changes in Parkinson's disease using track density imaging (TDI). The dataset comprises 27 non-demented Parkinson's disease patients and 26 healthy control subjects matched for age, sex, and education level, collected at the Cyclotron Research Centre, University of Liège, Belgium. Diffusion-weighted images were acquired on a 3T head-only MR scanner (Magnetom Allegra, Siemens Medical Solutions, Erlangen, Germany) with an 8-channel head coil, using 120 diffusion gradient directions at two b-values (b = 1000 and b = 2500 s/mm$^2$) at 2.4 mm isotropic resolution, alongside quantitative structural MRI including T1, T2*, proton density, and magnetization transfer maps. In this study, we utilized data from 53 subjects with 53 DWI scans spanning ages 47–81 years.

**LNSP:** Longitudinal Neuroimaging Study of the Schizophrenia Spectrum is a longitudinal multimodal neuroimaging study designed to investigate the neurobiology of schizotypal personality disorder (SPD) as an intermediate schizophrenia-spectrum phenotype, using the Research Domain Criteria (RDoC) framework. The study recruits three groups: healthy controls, unmedicated individuals with SPD, and patients with early-onset schizophrenia (within the first 2 years of illness), with assessments at baseline, 9-month, and 18-month follow-ups. MRI acquisitions include structural T1-weighted, T2-weighted, diffusion-weighted imaging, resting-state fMRI, and task-based fMRI acquired during a nonverbal working memory task, alongside comprehensive neurocognitive and clinical assessments. The study is led by investigators at the Icahn School of Medicine at Mount Sinai. In this study, we utilized data from 96 subjects with 105 T1w, 103 T2w, and 103 DWI scans spanning ages 18–47 years.

**M-CRIB: Melbourne Children's Regional Infant Brain Atlas**[44] is a neonatal brain MRI atlas comprising high-resolution structural MRI scans and detailed manual parcellations from 10 healthy term-born neonates aged 40–43 weeks postmenstrual age. The atlas was developed to better represent neonatal brain anatomy, which differs substantially from adult brain templates. In this study, we utilized data from 10 subjects with paired T1-weighted and T2-weighted scans for segmentation fine-tuning.

**MOMMA: Prenatal Maternal Obesity and Neurodevelopment Study** investigates how prenatal maternal obesity influences offspring brain development, with a focus on the mediating roles of the microbiome and metabolome. The study collects T2-weighted MRI data during the third trimester of pregnancy alongside biospecimen samples and behavioral assessments. As of now, the MOMMA dataset is not publicly available. In this study, we utilized data from 10 subjects with 10 T2w scans spanning gestational ages 37–39 weeks.

**MPILMBB: The MPI Leipzig Mind-Brain-Body Dataset**[45] is a publicly available cross-sectional multimodal dataset collected between 2013 and 2015 at the Max Planck Institute for Human Cognitive and Brain Sciences and the Day Clinic for Cognitive Neurology of the University Clinic Leipzig, Germany, to study mind-body-emotion interactions. The dataset comprises a young group (N=153, ages 20–35 years) and an older group (N=74, ages 59–77 years). MRI data were acquired on a 3T scanner (MAGNETOM Verio, Siemens Healthcare GmbH, Erlangen, Germany) with a 32-channel head coil, including resting-state fMRI, quantitative T1 (MP2RAGE), T2-weighted, FLAIR, susceptibility-weighted imaging, and diffusion-weighted imaging, alongside 62-channel resting-state EEG, continuous peripheral physiological recordings, blood samples, anthropometrics, cognitive tests, and extensive psychological questionnaires. In this study, we utilized data from 228 subjects with 38 T2w and 228 DWI scans spanning ages 20–78 years.

**NeuroCOVID: NeuroCOVID MRI DWI and fMRI with Reversal Learning**[46] is a neuroimaging dataset designed to investigate the cognitive, structural, and functional brain alterations in patients recovering from COVID-19, with a focus on anosmia and hospitalization as clinical risk factors. Data were collected from public and private hospitals in Santiago, Chile, from February 2020 to May 2023, including 73 adults with confirmed mild to moderate SARS-CoV-2 infection and 27 patients with respiratory infections attributable to other agents. MRI data were acquired on a 3T Siemens Skyra scanner at the Unidad de Imágenes Cuantitativas Avanzadas, Clínica Alemana de Santiago, including T1-weighted, T2-weighted, FLAIR, diffusion-weighted imaging, and task-based fMRI acquired during a reversal learning task, alongside cognitive and psychological assessments. In this study, we utilized data from 100 subjects with 100 T2w and 89 DWI scans spanning ages 19–66 years.

**Nigerian: A Labeled Clinical-MRI Dataset of Nigerian Brains**[47] is the first openly shared MRI dataset from individuals in Nigeria, designed to increase the diversity of global neuroimaging data and support research on neurodegenerative diseases prevalent in Africa. Data were collected from three neuroimaging diagnostic centers across the South-South and North-Central geopolitical regions of Nigeria, comprising 35 healthy controls, 31 individuals with age-related dementia, and 22 individuals with Parkinson's disease, with structural MRI acquisitions including T1-weighted, T2-weighted, and FLAIR sequences acquired across multiple 2D orientations (axial, coronal, sagittal). In this study, we utilized data from 70 subjects spanning ages 12–86 years; for each subject, SynthSR was applied independently to each 2D orientation to reconstruct a high-resolution 3D T1w volume, and the resulting volumes were averaged to produce a single T1w image per subject, yielding 70 T1w scans in total.

**NTU-90: National Taiwan University 90**[48] is a high angular resolution diffusion brain atlas constructed by averaging 90 diffusion spectrum imaging (DSI) datasets in the ICBM-152 space. A total of 90 healthy volunteers (45 males and 45 females) with no known history of neurological or mental disorder were recruited at National Taiwan University Hospital. Diffusion MR images were acquired on a 3T MRI scanner (Trio, Siemens, Erlangen, Germany) using an 8-channel head coil at 3 mm isotropic resolution. In this study, we utilized data from 97 subjects with 97 DWI scans spanning ages 13–62 years.

**OASIS-1: Open Access Series of Imaging Studies**[49] is a publicly available cross-sectional structural MRI dataset designed to support research on healthy aging and Alzheimer's disease. The dataset includes 416 right-handed adults aged 18–96 years, with three or four T1-weighted MRI scans acquired during a single imaging session for each subject. Participants include both cognitively normal individuals and subjects over 60 years of age with very mild to moderate Alzheimer's disease, as well as an additional reliability subset of 20 nondemented subjects scanned again within 90 days. In this study, we utilized 70 T1-weighted scans from OASIS-1 for segmentation fine-tuning.

**Parkinson: Resting-state functional connectivity associated with mild cognitive impairment in Parkinson's disease**[50] is a cross-sectional neuroimaging study designed to investigate resting-state brain connectivity in Parkinson's disease (PD) patients with and without mild cognitive impairment (MCI). Data were acquired on a 3T General Electric Medical System scanner with an 8-channel head coil at the Movement Disorders Unit of the University of Naples "Federico II", Italy, collecting T1-weighted structural and resting-state fMRI sequences alongside comprehensive neuropsychological assessments. The study enrolled PD patients classified as PD-MCI or cognitively unimpaired (PD-nMCI) and healthy controls matched for age and gender. In this study, we utilized data from 55 subjects with 55 T1w scans spanning ages 60–94 years.

**PDT-A: Probability Decision-making Task with Ambiguity**[51] is a multimodal neuroimaging dataset designed to investigate the neurobiological mechanisms of human decision-making under conditions of risk and ambiguity, with a particular focus on the role of the parietal cortex. The dataset was collected at the Social Neuroscience and Neuromodulation Laboratory of Universidad del Desarrollo, Chile, and includes data from 53 healthy volunteers. MRI acquisitions include T1-weighted, T2-weighted, diffusion-weighted imaging, and task-based fMRI acquired during a probabilistic decision-making task, alongside concurrent EEG recordings during inhibitory transcranial magnetic stimulation (TMS) applied over two parietal regions and the vertex. In this study, we utilized data from 45 subjects with 45 DWI scans spanning ages 18–31 years.

**PING: Pediatric Imaging, Neurocognition, and Genetics**[52] is a multi-site cross-sectional initiative involving developmental researchers across the United States, including institutions such as UC San Diego, University of Hawaii, UCLA, Children's Hospital of Los Angeles, UC Davis, Kennedy Krieger Institute at Johns Hopkins University, Sackler Institute at Cornell University, University of

Massachusetts, Massachusetts General Hospital at Harvard University, and Yale University. The dataset comprises neurodevelopmental histories, cognitive and emotional assessments, multimodal brain imaging, and genetic information from typically developing children and adolescents. In this study, we utilized data from 754 subjects with 752 T1w and 106 T2w scans spanning ages 0–22 years.

**Project_larynx: Project Larynx**[53,54,55] is a multimodal neuroimaging dataset acquired as part of a PhD project at the University of Oxford, designed to investigate cortical organization and function related to laryngeal motor control and vocalization. MRI acquisitions include T1-weighted, T2-weighted, and diffusion-weighted imaging, alongside task-based fMRI sequences accompanying an articulation/vocalization task and a syllable production task. Data were collected from 20 healthy adults. In this study, we utilized data from 20 subjects with 20 T1w, 20 T2w, and 20 DWI scans spanning ages 20–36 years.

**QTAB: Queensland Twin Adolescent Brain Project**[56] is a longitudinal multimodal neuroimaging dataset of Australian adolescent twins designed to characterize brain development and its genetic and environmental determinants during adolescence. Participants were recruited through the Queensland Twin Registry and Twin Research Australia, comprising 422 twins (session 1, ages 9–14 years) and 304 twins (session 2, ages 10–16 years), with a mean inter-session interval of approximately 20 months. Data were acquired at the Centre for Advanced Imaging, University of Queensland, using a 3T Siemens Magnetom Prisma scanner with a 64-channel head coil. The MRI protocol included T1-weighted (MP2RAGE), T2-weighted, FLAIR, high-resolution TSE, susceptibility-weighted, resting-state fMRI, multi-shell DWI, and ASL sequences, alongside cognitive assessments and self-report measures of anxiety, depression, pubertal development, and sleep. In this study, we utilized data from 408 subjects with 655 T2w and 653 DWI scans spanning ages 8–16 years.

**QTIM: Queensland Twin IMaging Study**[57] is a multimodal neuroimaging dataset of young adult twins and siblings designed to investigate the genetic and environmental contributions to brain structure and function. Data were collected at QIMR Berghofer Medical Research Institute in collaboration with the University of Queensland and the University of Southern California, using a 4T Bruker Medspec scanner. The main sample comprises 1,026 young adult twins and siblings, with a test-retest subsample of 78 participants scanned approximately 3.5 months apart. The dataset additionally includes adolescent twins scanned at ages 12 and 16 years (N=88 each), with a longitudinal pilot subsample scanned at both timepoints. MRI acquisitions include T1-weighted structural, high angular resolution diffusion-weighted (HARDI), and resting-state and task-based fMRI sequences, alongside limited non-imaging phenotypic data. In this study, we utilized data from 1,202 subjects with 1,342 T1w scans spanning ages 12–30 years.

**SLIM: Southwest University Longitudinal Imaging Multimodal Dataset**[58] is a longitudinal multimodal neuroimaging dataset designed to investigate the neural underpinnings of individual differences in creativity, emotion, and related psychological traits in healthy young adults. Data were collected from undergraduate students at Southwest University, Chongqing, China, across up to three scanning sessions spanning approximately three and a half years. MRI data were acquired on a 3T Siemens Trio scanner at the Southwest University Center for Brain Imaging, including T1-weighted structural, resting-state fMRI, and diffusion-weighted imaging, alongside comprehensive behavioral assessments of personality, cognition, and emotional traits. In this study, we utilized data from 594 subjects with 1,026 T1w and 1,029 DWI scans spanning ages 17–28 years.

**SPINS:** Social Processes Initiative in Neurobiology of the Schizophrenia(s) is a multi-site cross-sectional neuroimaging study designed to comprehensively delineate the neurobiology of social cognitive process impairment in schizophrenia spectrum disorders (SSDs), including schizophrenia, schizoaffective disorder, and schizophreniform disorder, using the Research Domain Criteria (RDoC) investigational framework. Data were collected across three sites led by the Feinstein Institute for Medical Research, the Centre for Addiction and Mental Health, and the Maryland Psychiatric Research Center. MRI acquisitions include T1-weighted, T2-weighted, and diffusion-weighted imaging, alongside resting-state and task-based fMRI, accompanied by comprehensive social cognitive and behavioral assessments. In this study, we utilized data from 680 subjects with 601 T1w, 437 T2w, and 447 DWI scans spanning ages 18–56 years.

**SRPBS_TS: Strategic Research Program for the Promotion of Brain Science Traveling Subject Dataset**[59,60] is a test-retest reliability dataset comprising neuroimaging data from nine healthy male participants who each underwent repeated scanning sessions across 12 scanners at eight consortium sites throughout Japan. The dataset was collected as part of the DecNef Project, a multi-site initiative established in 2013 to develop harmonizable neuroimaging protocols for psychiatric disorder research. Each participant completed multiple 10-minute resting-state fMRI sessions at each site, yielding a total of 143 scan sessions, along with T1-weighted structural and field-map images acquired using scanners from three manufacturers (Siemens, Philips, and GE) spanning a range of scanner types. The traveling subject design enables characterization of site differences arising from both biological sampling bias and scanner measurement bias. In this study, we utilized data from 9 subjects with 141 T1w scans spanning ages 24–32 years.

**SRPBS_OPEN: Strategic Research Program for the Promotion of Brain Science Multi-disorder MRI Dataset (Unrestricted)**[59,61] is a large-scale, multi-site neuroimaging database compiled to support the development of machine learning classifiers for psychiatric disorders using resting-state functional MRI. Data were collected at eight sites across Japan as part of the DecNef Project consortium, established in 2013, using 14 scanners from three manufacturers (Siemens, Philips, and GE). The dataset includes resting-state fMRI and T1-weighted structural images from patients diagnosed with autism spectrum disorder, major depressive disorder, obsessive-compulsive disorder, schizophrenia spectrum disorders, and chronic pain, as well as healthy controls. In this study, we utilized data from 1,410 subjects with 1,410 T1w scans spanning ages 16–80 years.

**Stockholm Sleepy Brain: The Stockholm Sleepy Brain Study**[62] is a longitudinal neuroimaging dataset designed to investigate the effects of sleep deprivation on cognitive and emotional processing in young and older adults, using a randomized cross-over design with two sessions. The dataset includes T1-weighted, T2 FLAIR, diffusion, resting-state fMRI, and task-based fMRI data acquired during emotional processing and cognitive tasks, alongside physiological recordings, rating scales, biometric information, and blood sampling. Data were collected from 86 participants across two sessions. In this study, we utilized data from 86 subjects with 167 T1w, 86 T2w, and 55 DWI scans spanning ages 20–75 years.

**SUDMEX CONN: Mexican Magnetic Resonance Imaging Dataset of Patients with Cocaine Use Disorder**[63] is a cross-sectional case-control dataset designed to investigate the clinical, cognitive, neuroanatomical, and functional pathology associated with cocaine use disorder (CUD). Participants were scanned from March 2015 to October 2016 at the Instituto Nacional de Psiquiatría “Ramón de la Fuente Muñiz” using a Philips Ingenia 3T scanner with a 32-channel head coil. The dataset includes 74 CUD patients and 64 matched healthy controls, with multimodal MRI acquisitions comprising T1-weighted structural, multishell high-angular resolution diffusion-weighted (DWI-HARDI), and resting-state fMRI sequences, alongside comprehensive clinical and cognitive evaluations. In this study, we utilized data from 145 subjects with 145 T1w and 136 DWI scans spanning ages 18–50 years.

**SUDMEX TMS: Mexican Dataset of a Repetitive Transcranial Magnetic Stimulation Clinical Trial on Cocaine Use Disorder Patients**[64] is a longitudinal dataset from a placebo-controlled double-blind randomized clinical trial (RCT) investigating rTMS as an adjunctive treatment for cocaine use disorder (CUD). The study ran from May 2017 to September 2019 at the Clinical Research Division of the National Institute of Psychiatry in Mexico City, Mexico. A total of 54 CUD patients were enrolled and randomized into active (n=30) or sham (n=24) rTMS groups, with MRI data collected at up to five time points. MRI sequences were acquired using a Philips Ingenia 3T scanner with a 32-channel head coil, comprising T1-weighted structural, multishell high-angular resolution diffusion-weighted (DWI-HARDI), and resting-state fMRI sequences, alongside comprehensive clinical and cognitive evaluations at each time point. In this study, we utilized data from 53 subjects with 155 T1w and 149 DWI scans spanning ages 18–48 years.

**TN-MRI: Trigeminal Neuralgia MRI Dataset**[65] is a prospective multimodal neuroimaging dataset collected from October 2021 to October 2024 at the Federal Neurosurgical Center in Novosibirsk, Russia, designed to examine neuroimaging, neuropsychological, and blood biomarkers associated with chronic facial pain and to identify predictors of surgical outcomes. The dataset comprises 112 patients with primary trigeminal neuralgia and 48 age- and sex-matched healthy controls. The majority of patients underwent surgical treatment in the form of microvascular decompression or percutaneous interventions (radiofrequency rhizotomy and balloon compression), with follow-up data available for 58 patients at six months post-surgery. MRI data were acquired on a 3T system (Ingenia, Philips Healthcare, the Netherlands) with a 16-channel receiver head coil, including high-resolution 3D T1-weighted, T2-weighted, diffusion tensor imaging, and resting-state fMRI, alongside clinical and demographic information, pain assessments, and neuropsychological evaluations. In this study, we utilized data from 239 subjects with 117 T1w, 214 T2w, and 211 DWI scans spanning ages 31–84 years.

**UCLA_disorder: UCLA Consortium for Neuropsychiatric Phenomics LA5c Study**[66] is a multi-site cross-sectional neuroimaging study designed to investigate the neural basis of neuropsychiatric disorders through deep phenotyping of healthy controls and individuals diagnosed with schizophrenia, bipolar disorder, and attention deficit hyperactivity disorder (ADHD). Led by Russell Poldrack and colleagues at UCLA, data were collected as part of the Consortium for Neuropsychiatric Phenomics, with support from the NIH Roadmap for Medical Research. The dataset includes T1-weighted structural MRI, diffusion-weighted imaging, resting-state fMRI, and multiple task-based fMRI paradigms alongside comprehensive behavioral and phenotypic assessments. Data are publicly available on OpenNeuro (ds000030). In this study, we utilized data from 265 subjects with 265 T1w and 262 DTI scans spanning ages 21–50 years.

**ULD-CD-HC: Upper Limb Dystonia, Cervical Dystonia and Healthy Controls Dataset**[67] is a cross-sectional multimodal neuroimaging dataset designed to investigate the neural correlates of focal dystonia, collected at Hospital Israelita Albert Einstein, São Paulo, Brazil. The dataset includes 29 patients with upper limb dystonia, 25 patients with cervical dystonia, and 37 healthy controls. Patients were diagnosed with idiopathic focal dystonia and recruited from movement disorder clinics and public advertisements. MRI data were acquired on a Siemens MAGNETOM Prisma 3T scanner with a 64-channel head coil, including T1-weighted structural, diffusion-weighted imaging, resting-state fMRI, and task-based fMRI acquired during a finger opposition task, alongside clinical assessments using the Burke-Fahn-Marsden Dystonia Rating Scale. In this study, we utilized data from 91 subjects with 91 T1w and 90 DWI scans spanning ages 18–79 years.

**UNC: UNC Early Brain Development in Twins**[68] is a longitudinal neuroimaging study led by John Gilmore at the University of North Carolina at Chapel Hill, designed to investigate genetic and environmental contributions to early brain development and risk for neuropsychiatric disorders. Twin pairs were enrolled prenatally and followed from birth through age 6 years, with structural MRI, DTI, and resting-state fMRI collected alongside developmental and behavioral assessments. Data were acquired on a Siemens 3T head-only scanner (Allegra) at the UNC MRI Research Center, with infants scanned unsedated during natural sleep. In this study, we utilized data from 249 subjects with 249 DTI scans spanning ages 1–6.5 years.

Table S1: **Summary of collected lifespan brain MRI datasets by geographic region and diagnostic group, spanning 19 gestational weeks to over 100 years of age.** Age is reported in years unless otherwise noted; GA = gestational age in weeks; PMA = postmenstrual age in weeks; wk = postnatal weeks; mo = months. Diagnosis abbreviations: HC = healthy controls; ASD = autism spectrum disorder; ADHD = attention-deficit/hyperactivity disorder; MCI = mild cognitive impairment; AD = Alzheimer's disease; MDD = major depressive disorder; SZ = schizophrenia; EP = early psychosis; PD = Parkinson's disease; TN = trigeminal neuralgia; HIE = hypoxic–ischemic encephalopathy; CP = cerebral palsy; CUD = cocaine use disorder; ULD = upper limb dystonia; CD = cervical dystonia; COVID = coronavirus disease 2019; VFL = visual field loss; FM = fibromyalgia; Dep. = depression; Anxiety = anxiety disorder; autism risk = elevated familial risk for autism.

| Dataset | Country | Diagnosis | Age | Subjects | T1 | T2 | DWI | Gender (M/F/Unknown) |
|---|---|---|---|---|---|---|---|---|
| **North America** | | | | | | | | |
| CHOA-Fetal | USA | HC, abnormal | 19–42 GA | 1028 | 0 | 1028 | 0 | 73/61/894 |
| CRL-2025 | USA | HC | 20–38 GA | 159 | 0 | 193 | 17 | 0/0/159 |
| FIND | Canada | HC | 27–39 GA | 48 | 0 | 72 | 0 | 24/18/6 |
| MOMMA | USA | HC | 31–38 GA | 84 | 0 | 84 | 68 | 47/37/0 |
| HBCD | USA | HC | 0–13 wk | 464 | 235 | 488 | 460 | 238/226/0 |
| CHOA-HIE | USA | HIE | 0–59 days | 355 | 355 | 0 | 0 | 208/147/0 |
| BCP | USA | HC | 0.0–6.8 | 369 | 891 | 832 | 528 | 163/171/35 |
| PING | USA | HC | 0.0–21.7 | 754 | 752 | 106 | 0 | 390/364/0 |
| C-MIND | USA | HC | 0.1–18.8 | 211 | 300 | 230 | 242 | 99/112/0 |
| IBIS | USA | HC, autism risk | 0.4–2.5 | 434 | 871 | 843 | 833 | 271/162/1 |
| UNC | USA | HC | 1.0–6.5 | 249 | 0 | 0 | 249 | 126/123/0 |
| LNSP | USA | mixed | 1.8–47.2 | 96 | 105 | 103 | 103 | 44/52/0 |
| HBN | USA | HC, mixed | 5.0–21.8 | 1729 | 1684 | 560 | 1179 | 1129/600/0 |
| CANDI | USA | HC, SCHZ, BPOL | 5.0–15.0 | 13 | 13 | 0 | 0 | 8/5/0 |
| ABIDE2 | USA | HC, ASD | 5.1–64.0 | 1082 | 1121 | 0 | 139 | 759/248/75 |
| HCP-D | USA | HC | 5.6–21.9 | 652 | 652 | 652 | 636 | 301/351/0 |
| DESIGNER | Mexico | HC | 6.0–8.5 | 61 | 0 | 0 | 61 | 27/34/0 |
| ABIDE | USA | HC, ASD | 6.5–64.0 | 1102 | 1102 | 0 | 0 | 939/163/0 |
| GENDAAR | USA | HC, ASD | 6.8–18.0 | 208 | 144 | 0 | 113 | 102/106/0 |
| ADHD | USA | HC, ADHD | 7.1–26.3 | 869 | 869 | 0 | 0 | 522/339/8 |
| CHBMP | Cuba | HC | 7.1–68.0 | 253 | 181 | 0 | 178 | 164/89/0 |
| ABCD | USA | HC | 8.9–15.8 | 11299 | 14661 | 14419 | 19632 | 5874/5425/0 |
| BANDA | USA | HC, Anxiety, Dep. | 14.0–17.0 | 203 | 203 | 203 | 0 | 72/131/0 |
| HCP-EP | USA | HC, Psychosis | 16.7–35.7 | 183 | 180 | 181 | 158 | 114/67/2 |
| HCP-DCAM | USA | HC, MDD | 18.0–59.0 | 246 | 245 | 246 | 216 | 78/168/0 |
| HCP-ECP | USA | HC, TLE | 18.0–60.0 | 236 | 478 | 470 | 0 | 94/139/3 |
| OASIS-1 | USA | HC | 18.0–96.0 | 70 | 70 | 0 | 0 | 29/41/0 |
| SUBMEX_CONN | Mexico | HC, CUD | 18.0–50.0 | 145 | 145 | 0 | 136 | 116/20/9 |
| SUBMEX_TMS | Mexico | CUD | 18.0–48.0 | 53 | 155 | 0 | 149 | 43/7/3 |
| SPINS | USA/Canada | HC, SZ | 18.1–56.0 | 680 | 601 | 437 | 447 | 436/239/5 |
| BOLD_var | Canada | HC | 20.0–86.0 | 158 | 158 | 0 | 153 | 59/99/0 |
| creativity_pred | Canada | HC | 20.0–35.0 | 66 | 66 | 66 | 66 | 29/36/1 |
| HCP-PDC | USA | HC, MDD | 20.2–75.8 | 227 | 226 | 227 | 509 | 99/127/1 |
| Functional_CONN | Mexico | HC, FM | 21.0–70.0 | 40 | 40 | 0 | 40 | 0/40/0 |
| UCLA_disorder | USA | HC, SZ, BP, ADHD | 21.0–50.0 | 265 | 265 | 0 | 262 | 153/112/0 |
| HCP-YA | USA | HC | 22.0–37.0 | 1097 | 1065 | 610 | 1065 | 502/595/0 |
| HCP-VFL | USA | HC, VFL | 22.0–93.0 | 68 | 68 | 68 | 60 | 31/37/0 |
| Colin | Canada | HC | 27.0 | 1 | 1 | 0 | 0 | 1/0/0 |
| HCP-A | USA | HC | 36.0–100.0 | 725 | 725 | 725 | 720 | 319/406/0 |
| ADNI | USA | HC, MCI, AD | 55.0–96.0 | 960 | 1864 | 0 | 724 | 528/432/0 |
| **South America** | | | | | | | | |
| PDT-A | Chile | HC | 18.0–31.0 | 45 | 0 | 0 | 45 | 22/23/0 |
| CUD-WM | Brazil | CUD | 18.2–44.3 | 133 | 0 | 0 | 133 | 0/0/133 |
| ULD-CD-HC | Brazil | HC, ULD, CD | 19.0–78.0 | 91 | 91 | 0 | 90 | 32/59/0 |
| NeuroCOVID | Chile | HC, COVID | 19.0–66.0 | 100 | 0 | 100 | 89 | 46/54/0 |
| **Europe** | | | | | | | | |
| FeTA | Switzerland | HC | 20–35 GA | 76 | 0 | 76 | 0 | 0/0/76 |
| dHCP-Fetal | UK | HC | 21–38 GA | 272 | 208 | 295 | 271 | 147/123/2 |
| dHCP-Infant | UK | HC | 0–13 wk | 783 | 709 | 885 | 642 | 423/360/0 |

| Dataset | Country | Diagnosis | Age | Subjects | T1 | T2 | DWI | Gender (M/F/Unknown) |
|---|---|---|---|---:|---:|---:|---:|---|
| Inter-TVA | France | HC | 18.0–41.0 | 40 | 40 | 40 | 40 | 12/28/0 |
| bilingualism | UK | HC | 18.0–52.0 | 64 | 64 | 0 | 64 | 15/49/0 |
| AOMIC-PIOP1 | Netherlands | HC | 18.2–26.2 | 216 | 216 | 0 | 211 | 89/120/7 |
| AOMIC-ID1000 | Netherlands | HC | 19.0–26.0 | 928 | 928 | 0 | 925 | 445/483/0 |
| Project_larynx | UK | HC | 19.5–36.2 | 20 | 20 | 20 | 20 | 0/0/20 |
| stockholm-sleepybrain | Sweden | HC | 20.3–74.7 | 86 | 167 | 86 | 55 | 42/44/0 |
| MPI-Leipzig | Germany | HC | 22.5–77.5 | 228 | 0 | 38 | 228 | 146/82/0 |
| BTC_preop | Belgium | HC, pre-op | 31.0–77.0 | 36 | 36 | 0 | 36 | 17/19/0 |
| TN-MRI | Russia | HC, TN | 31.0–84.5 | 239 | 117 | 214 | 211 | 32/54/153 |
| liege-pd | Belgium | HC, PD | 47.0–81.0 | 53 | 0 | 0 | 53 | 28/25/0 |
| Parkinson | Italy | HC, PD-NC, PD-MCI | 60.0–94.0 | 55 | 55 | 0 | 0 | 29/26/0 |
| **Middle East** | | | | | | | | |
| habit | Israel | HC | 18.1–34.1 | 123 | 212 | 0 | 247 | 0/0/123 |
| **Asia** | | | | | | | | |
| Infant-PWMI | China | Normal, CP | 0.5–2.0 | 172 | 172 | 0 | 0 | 0/0/172 |
| CCNP | China | HC | 6.0–17.0 | 72 | 72 | 0 | 0 | 40/30/2 |
| NTU-90 | Taiwan | HC | 13.0–62.0 | 97 | 0 | 0 | 97 | 52/45/0 |
| SRPBS_OPEN | Japan | HC, mixed | 16.0–80.0 | 1410 | 1410 | 0 | 0 | 808/602/0 |
| SLIM | China | HC | 17.0–28.5 | 594 | 1026 | 0 | 1029 | 257/323/14 |
| China_fake_news | China | HC | 18.0–23.0 | 39 | 39 | 0 | 0 | 12/27/0 |
| gradCPT | Korea | HC | 19.0–42.0 | 28 | 28 | 0 | 28 | 12/16/0 |
| SRPBS_TS | Japan | HC | 24.0–32.0 | 9 | 141 | 0 | 0 | 9/0/0 |
| **Africa** | | | | | | | | |
| Nigerian | Nigeria | HC, mixed | 12.0–86.0 | 70 | 70 | 0 | 0 | 40/30/0 |
| **Australia** | | | | | | | | |
| M-CRIB | Australia | HC | 40–43 PMA | 10 | 10 | 10 | 0 | 0/0/10 |
| QTAB | Australia | HC | 8.0–16.0 | 408 | 0 | 655 | 653 | 213/195/0 |
| QTIM | Australia | HC | 12.0–30.0 | 1202 | 1342 | 0 | 0 | 470/732/0 |
| | | | **Total** | **34641** | **37664** | **25262** | **34310** | |
| Dataset | Country | Diagnosis | Age | Subjects | T1 | T2 | DWI | Gender (M/F/Unknown) |

Table S2: **Summary of collected lifespan brain MRI datasets by geographic region and diagnostic group for MAE training.** Age is reported in years unless otherwise noted; GA = gestational age in weeks and wk = postnatal weeks. Diagnosis abbreviations: HC = healthy controls; ASD = autism spectrum disorder; ADHD = attention-deficit/hyperactivity disorder; MCI = mild cognitive impairment; AD = Alzheimer’s disease; MDD = major depressive disorder; SZ = schizophrenia; CUD = cocaine use disorder; ULD = upper limb dystonia; COVID = coronavirus disease 2019; FM = fibromyalgia; Dep. = depression; Anxiety = anxiety disorder; autism risk = elevated familial risk for autism.

| Dataset | Country | Diagnosis | Age | Subjects | T1 | T2 | DWI |
| --- | --- | --- | --- | ---: | ---: | ---: | ---: |
| **North America** | | | | | | | |
| FIND | Canada | HC | 27–39 GA | 48 | 0 | 72 | 0 |
| HBCD | USA | HC | 0–13 wk | 464 | 235 | 488 | 460 |
| BCP | USA | HC | 0.0–6.8 | 369 | 891 | 832 | 528 |
| PING | USA | HC | 0.0–21.7 | 754 | 752 | 106 | 0 |
| HBN | USA | HC, mixed | 5.0–21.8 | 1729 | 1684 | 560 | 1179 |
| HCP-D | USA | HC | 5.6–21.9 | 652 | 652 | 652 | 636 |
| DESIGNER | Mexico | HC | 6.0–8.5 | 61 | 0 | 0 | 61 |
| ABIDE | USA | HC, ASD | 6.5–64.0 | 1102 | 1102 | 0 | 0 |
| ADHD | USA | HC, ADHD | 7.1–26.3 | 869 | 869 | 0 | 0 |
| CHBMP | Cuba | HC | 7.1–68.0 | 253 | 181 | 0 | 178 |
| ABCD | USA | HC | 8.9–15.8 | 11299 | 14661 | 14419 | 19632 |
| BANDA | USA | HC, Anxiety, Dep. | 14.0–17.0 | 203 | 203 | 203 | 0 |
| SUBMEX_CONN | Mexico | HC, CUD | 18.0–50.0 | 145 | 145 | 0 | 136 |
| SUBMEX_TMS | Mexico | CUD | 18.0–48.0 | 53 | 155 | 0 | 149 |
| BOLD_var | Canada | HC | 20.0–86.0 | 158 | 158 | 0 | 153 |
| creativity_pred | Canada | HC | 20.0–35.0 | 66 | 66 | 66 | 66 |
| Functional_CONN | Mexico | HC, FM | 21.0–70.0 | 40 | 40 | 0 | 40 |
| HCP-YA | USA | HC | 22.0–37.0 | 1097 | 1065 | 610 | 1065 |
| HCP-A | USA | HC | 36.0–100.0 | 725 | 725 | 725 | 720 |
| ADNI | USA | HC, MCI, AD | 56.0–96.0 | 862 | 1674 | 0 | 650 |
| **South America** | | | | | | | |
| NeuroCOVID | Chile | HC, COVID | 19.0–66.0 | 100 | 0 | 100 | 89 |
| **Europe** | | | | | | | |
| FeTA | Switzerland | HC | 20–35 GA | 76 | 0 | 76 | 0 |
| dHCP-Fetal | UK | HC | 21–38 GA | 272 | 208 | 295 | 271 |
| dHCP-Infant | UK | HC | 0–13 wk | 783 | 709 | 885 | 642 |
| Inter-TVA | France | HC | 18.0–41.0 | 40 | 40 | 40 | 40 |
| bilingualism | UK | HC | 18.0–52.0 | 64 | 64 | 0 | 64 |
| AOMIC-ID1000 | Netherlands | HC | 19.0–26.0 | 928 | 928 | 0 | 925 |
| Project_larynx | UK | HC | 19.5–36.2 | 20 | 20 | 20 | 20 |
| **Middle East** | | | | | | | |
| habit | Israel | HC | 18.1–34.1 | 123 | 212 | 0 | 247 |
| **Asia** | | | | | | | |
| CCNP | China | HC | 6.0–17.0 | 72 | 72 | 0 | 0 |
| SRPBS_OPEN | Japan | HC, mixed | 16.0–80.0 | 1410 | 1410 | 0 | 0 |
| SLIM | China | HC | 17.0–28.5 | 594 | 1026 | 0 | 1029 |
| gradCPT | Korea | HC | 19.0–42.0 | 28 | 28 | 0 | 28 |
| **Africa** | | | | | | | |
| Nigerian | Nigeria | HC, mixed | 12.0–86.0 | 70 | 70 | 0 | 0 |
| **Australia** | | | | | | | |
| QTAB | Australia | HC | 8.0–16.0 | 408 | 0 | 655 | 653 |
| QTIM | Australia | HC | 12.0–30.0 | 1202 | 1342 | 0 | 0 |
| | | | **Total** | **27139** | **31387** | **20804** | **29661** |
| Dataset | Country | Diagnosis | Age | Subjects | T1 | T2 | DWI |

Table S3: **Summary of source and target datasets used for segmentation fine-tuning and self-supervised adaptation.** Source datasets include manual annotations or pipeline-derived segmentations with manual correction or curation, whereas target datasets are unlabeled and used for self-supervised learning. Age is reported in years unless otherwise noted; GA = gestational age in weeks; PMA = postmenstrual age in weeks; wk = postnatal weeks; mo = months. Annotations include manually labeled datasets and pipeline-derived segmentations with manual correction or curation. T1, T2, and DWI indicate the number of T1-weighted, T2-weighted, and diffusion MRI scans, respectively.

| Dataset | Age | Subjects | T1 | T2 | DWI |
| --- | --- | ---: | ---: | ---: | ---: |
| **Source** | | | | | |
| CRL-2025 | 21–27 GA | 17 | 0 | 17 | 0 |
| dHCP-Fetal | 23–37 GA | 14 | 14 | 14 | 0 |
| M-CRIB | 40–43 PMA | 10 | 10 | 10 | 0 |
| BCP | 1–8 mo | 51 | 71 | 71 | 45 |
| CANDI | 5–15 | 13 | 13 | 0 | 0 |
| OASIS-1 | 18–96 | 70 | 70 | 0 | 0 |
| Colin | 27 | 1 | 1 | 0 | 0 |
| ADNI | 62–88 | 29 | 30 | 0 | 0 |
| | **Total (source)** | **205** | **209** | **112** | **45** |
| **Target** | | | | | |
| ABCD | 9.0–15.1 | 200 | 200 | 200 | 200 |
| HCP-A | 36.3–89.8 | 100 | 100 | 100 | 100 |
| HCP-YA | 21–30 | 100 | 100 | 100 | 100 |
| CRL-2025 | 20.1–38.0 GA | 159 | 0 | 193 | 17 |
| dHCP-Infant | 0.1–1.0 wk | 50 | 50 | 50 | 50 |
| CHOA-Fetal | 19–38 GA | 100 | 0 | 100 | 0 |
| BCP | 1–24 mo | 100 | 100 | 100 | 100 |
| | **Total (target)** | **809** | **550** | **843** | **567** |
| Dataset | Age | Subjects | T1 | T2 | DWI |

Table S4: **Summary of collected healthy control lifespan brain MRI datasets organized by geographic region for normative trajectory modeling.** Age is reported in years unless otherwise noted; GA = gestational age in weeks; wk = postnatal weeks; mo = months. Annotations include manually labeled datasets and pipeline-derived segmentations with manual correction or curation. T1, T2, and DWI

| Dataset | Country | Age | Subjects | T1 | T2 | DWI |
|---|---|---|---:|---:|---:|---:|
| **North America** | | | | | | |
| CRL-2025 | USA | GA 20.1–38.0 | 159 | 0 | 193 | 17 |
| FIND | Canada | 27–39 GA | 48 | 0 | 72 | 0 |
| MOMMA | USA | 31–38 GA | 84 | 0 | 84 | 68 |
| HBCD | USA | 0 wk–7 mo | 464 | 235 | 488 | 460 |
| PING | USA | 0 wk–21.7 | 754 | 752 | 106 | 0 |
| BCP | USA | 2 wk–6.8 | 369 | 891 | 832 | 528 |
| C-MIND | USA | 1 mo–18.8 | 211 | 300 | 230 | 242 |
| IBIS | USA | 6 mo–2.3 | 37 | 71 | 66 | 64 |
| UNC | USA | 1–6.5 | 249 | 0 | 0 | 249 |
| LNSP | USA | 1.8–47.2 | 96 | 105 | 103 | 103 |
| HBN | USA | 5.2–21.8 | 270 | 263 | 115 | 165 |
| HCP-D | USA | 5.6–21.9 | 652 | 652 | 652 | 636 |
| DESIGNER | Mexico | 6–8.5 | 61 | 0 | 0 | 61 |
| ABIDE2 | USA | 6–64 | 608 | 647 | 0 | 62 |
| ABIDE | USA | 6.5–64 | 134 | 134 | 0 | 0 |
| ADHD | USA | 7–26.3 | 550 | 550 | 0 | 0 |
| CHBMP | Cuba | 7–68 | 253 | 181 | 0 | 178 |
| GENDAAR | USA | 8.2–17.8 | 84 | 58 | 0 | 45 |
| ABCD | USA | 9–15.8 | 11299 | 14661 | 14419 | 19632 |
| BANDA | USA | 14–16.8 | 63 | 63 | 63 | 0 |
| HCP-EP | USA | 16.8–35.7 | 60 | 59 | 59 | 53 |
| ECP | USA | 18–60 | 95 | 174 | 174 | 0 |
| SUBMEX_CONN | Mexico | 18–50 | 71 | 71 | 0 | 67 |
| SUBMEX_TMS | Mexico | 18–48 | 50 | 150 | 0 | 0 |
| SPINS | USA/Canada | 18.1–56 | 680 | 601 | 437 | 447 |
| BOLD_var | Canada | 20–86 | 158 | 158 | 0 | 153 |
| creativity_pred | Canada | 20–35 | 66 | 66 | 66 | 66 |
| HCP-PDC | USA | 20.2–75.8 | 54 | 54 | 54 | 84 |
| Functional_CONN | Mexico | 21–70 | 20 | 20 | 0 | 20 |
| HCP-DCAM | USA | 21–45 | 49 | 49 | 49 | 45 |
| UCLA_disorder | USA | 21–50 | 125 | 125 | 0 | 123 |
| HCP-YA | USA | 22–36 | 1097 | 1065 | 610 | 1065 |
| HCP-VFL | USA | 23–88 | 30 | 30 | 30 | 25 |
| HCP-A | USA | 36–89.8 | 725 | 725 | 725 | 720 |
| ADNI | USA | 57–90 | 326 | 683 | 0 | 186 |
| **South America** | | | | | | |
| PDT-A | Chile | 18–31 | 45 | 0 | 0 | 45 |
| CUD-WM | Brazil | 18.2–44.3 | 133 | 0 | 0 | 133 |
| ULD-CD-HC | Brazil | 19–69 | 37 | 37 | 0 | 37 |
| **Europe** | | | | | | |
| FeTA | Switzerland | 20–35 GA | 76 | 0 | 76 | 0 |
| dHCP-Fetal | UK | 21–38 GA | 272 | 208 | 295 | 271 |
| dHCP-Infant | UK | 0 wk–4.5 mo | 783 | 709 | 885 | 642 |
| Inter-TVA | France | 18–41 | 40 | 40 | 40 | 40 |
| bilingualism | UK | 18–52 | 64 | 64 | 0 | 64 |
| AOMIC-PIOP1 | Netherlands | 18.2–26.2 | 216 | 216 | 0 | 211 |
| AOMIC-ID1000 | Netherlands | 19–26 | 928 | 928 | 0 | 925 |
| Project_larynx | UK | 19.5–36.2 | 20 | 20 | 20 | 20 |
| stockholm-sleepybrain | Sweden | 20.3–74.7 | 86 | 167 | 86 | 55 |
| MPI-Leipzig | Germany | 22.5–77.5 | 228 | 0 | 38 | 228 |
| TN-MRI | Russia | 31–84 | 84 | 48 | 80 | 69 |
| liege-pd | Belgium | 47–77.7 | 26 | 0 | 0 | 26 |
| BTC_preop | Belgium | 48–75 | 11 | 11 | 0 | 11 |
| Parkinson | Italy | 60–85 | 22 | 22 | 0 | 0 |
| **Middle East** | | | | | | |

| Dataset | Country | Age | Subjects | T1 | T2 | DWI |
| --- | --- | --- | ---: | ---: | ---: | ---: |
| habit | Israel | 18.1–34.1 | 123 | 212 | 0 | 247 |
| **Asia** | | | | | | |
| Infant-PWMI | China | 0.5–2.0 | 104 | 104 | 0 | 0 |
| CCNP | China | 6–17 | 72 | 72 | 0 | 0 |
| NTU-90 | Taiwan | 13–62 | 97 | 0 | 0 | 97 |
| SLIM | China | 17–28.4 | 594 | 1026 | 0 | 1029 |
| China_fake_news | China | 18–23 | 39 | 39 | 0 | 0 |
| SRPBS_OPEN | Japan | 18–80 | 791 | 791 | 0 | 0 |
| gradCPT | Korea | 19–42 | 28 | 28 | 0 | 28 |
| SRPBS_TS | Japan | 24–32 | 9 | 141 | 0 | 0 |
| **Africa** | | | | | | |
| Nigerian | Nigeria | 12–86 | 29 | 29 | 0 | 0 |
| **Australia** | | | | | | |
| QTAB | Australia | 8–16 | 408 | 0 | 655 | 653 |
| QTIM | Australia | 12–30 | 1202 | 1342 | 0 | 0 |
| | | **Total** | **26618** | **29847** | **21802** | **30395** |
| Dataset | Country | Age | Subjects | T1 | T2 | DWI |

Table S5: **Summary of collected clinical lifespan brain MRI datasets organized by disease group.** Age is reported in years unless otherwise noted; GA = gestational age in weeks; wk = postnatal weeks; mo = months. Annotations include manually labeled datasets and pipeline-derived segmentations with manual correction or curation. T1, T2, and DWI indicate the number of T1-weighted, T2-weighted, and diffusion MRI scans, respectively. Disease abbreviations: DWM = Dandy-Walker malformation; Ventri = ventriculomegaly; HIE = hypoxic-ischemic encephalopathy; PWMI = periventricular white matter injury; ASD = autism spectrum disorder; ADHD = attention-deficit/hyperactivity disorder; ANX = anxiety disorder; MDD = major depressive disorder; EP = early psychosis; SCZ = schizophrenia; BP = bipolar disorder; MCI = mild cognitive impairment; AD = Alzheimer's disease; PD = Parkinson's disease.

| Disease | Dataset | Country | Age | Subjects | T1 | T2 | DWI |
| --- | --- | --- | --- | ---: | ---: | ---: | ---: |
| DWM | CHOA-Fetal | USA | 16 GA–3 wk | 64 | 0 | 64 | 0 |
| | | | *subtotal* | **64** | **0** | **64** | **0** |
| Ventri | CHOA-Fetal | USA | 16 GA–3 wk | 344 | 0 | 344 | 0 |
| | | | *subtotal* | **344** | **0** | **344** | **0** |
| Chiari | CHOA-Fetal | USA | 16 GA–3 wk | 26 | 0 | 26 | 0 |
| | | | *subtotal* | **26** | **0** | **26** | **0** |
| HIE | BONBID-HIE | USA | 0–2 wk | 85 | 85 | 0 | 0 |
| | CHOA-HIE | USA | 0–59 days | 151 | 166 | 0 | 0 |
| | | | *subtotal* | **236** | **251** | **0** | **0** |
| PWMI | Infant-PWMI | China | 0.5–2.0 | 68 | 68 | 0 | 0 |
| | | | *subtotal* | **68** | **68** | **0** | **0** |
| High Risk ASD | IBIS | USA | 5 mo–2.5 | 225 | 516 | 516 | 438 |
| | | | *subtotal* | **225** | **516** | **516** | **438** |
| ASD | HBN | USA | 5.0–21.8 | 115 | 115 | 0 | 81 |
| | ABIDE2 | USA | 5.1–62.0 | 474 | 474 | 0 | 52 |
| | ABIDE | USA | 6.5–64.0 | 531 | 531 | 0 | 0 |
| | GENDAAR | USA | 6.8–18.0 | 43 | 0 | 0 | 43 |
| | SRPBS_OPEN | Japan | 16.0–65.0 | 10 | 10 | 0 | 0 |
| | | | *subtotal* | **1173** | **1130** | **0** | **176** |
| ADHD | HBN | USA | 5.0–21.8 | 712 | 712 | 0 | 524 |
| | ADHD | USA | 7.2–20.9 | 319 | 319 | 0 | 0 |
| | UCLA_disorder | USA | 21.0–50.0 | 41 | 41 | 0 | 41 |
| | | | *subtotal* | **1072** | **1072** | **0** | **565** |
| ANX | HBN | USA | 5.0–21.8 | 200 | 200 | 0 | 144 |
| | BANDA | USA | 14.0–17.0 | 77 | 77 | 0 | 77 |
| | | | *subtotal* | **277** | **277** | **0** | **221** |
| MDD | HBN | USA | 5.0–21.8 | 45 | 45 | 0 | 33 |
| | BANDA | USA | 14.0–17.0 | 63 | 63 | 0 | 63 |
| | SRPBS_OPEN | Japan | 16.0–65.0 | 74 | 74 | 0 | 0 |
| | HCP-DCAM | USA | 18.0–59.0 | 197 | 196 | 197 | 171 |
| | | | *subtotal* | **379** | **378** | **197** | **267** |
| EP | HCP-EP | USA | 16.7–34.8 | 105 | 70 | 71 | 105 |
| | | | *subtotal* | **105** | **70** | **71** | **105** |
| SCZ | HBN | USA | 5.0–21.8 | 2 | 2 | 0 | 0 |
| | SRPBS_OPEN | Japan | 16.0–65.0 | 42 | 42 | 0 | 0 |
| | UCLA_disorder | USA | 21.0–50.0 | 50 | 50 | 0 | 49 |
| | | | *subtotal* | **94** | **94** | **0** | **49** |
| BIPOLAR | UCLA_disorder | USA | 21.0–50.0 | 49 | 49 | 0 | 49 |
| | | | *subtotal* | **49** | **49** | **0** | **49** |
| Epilepsy | HCP-ECP | USA | 19.0–60.0 | 141 | 141 | 140 | 0 |
| | | | *subtotal* | **141** | **141** | **140** | **0** |
| MCI | ADNI | USA | 55.0–90.0 | 511 | 697 | 0 | 406 |
| | | | *subtotal* | **511** | **697** | **0** | **406** |
| AD | ADNI | USA | 55.0–90.0 | 98 | 254 | 0 | 120 |
| | | | *subtotal* | **98** | **254** | **0** | **120** |

| Disease | Dataset | Country | Age | Subjects | T1 | T2 | DWI |
| --- | --- | --- | --- | ---: | ---: | ---: | ---: |
| PD | liege-pd | Belgium | 49.9–81.0 | 27 | 0 | 0 | 27 |
| | Parkinson | Italy | 60.0–81.0 | 32 | 32 | 0 | 0 |
| | | | *subtotal* | **59** | **32** | **0** | **27** |
| Disease | Dataset | Country | Age | Subjects | T1 | T2 | DWI |

### S2. Foundation model architecture

#### S2.1. 3D Multi-Scale Masked Autoencoder (MAE)

Our 3D masked autoencoder (MAE) uses 3D ResNet blocks[69,70] instead of Vision Transformers. The encoder consists of eight 3D ResNet blocks, and we adopt an asymmetric architecture with a lightweight decoder, as detailed in Table S6. During training, the model jointly learns from two types of inputs: randomly sampled local patches, denoted by $x$, and a downsampled version of the full volumetric scan, denoted by $X$. Both inputs are resized to $96^3$ voxels. To enable self-supervised learning, $x$ and $X$ are partitioned into non-overlapping 3D patches and randomly masked. For the local input $x$, we use a patch size of $8^3$ voxels and uniformly mask 70% of the patches. For the global input $X$, which provides a broader field of view (FOV), we use a smaller patch size of $4^3$ voxels while maintaining the same masking ratio. The resulting masked inputs, denoted by $x^M$ and $X^M$, are passed to the MAE, which is trained to reconstruct the corresponding original inputs.

Table S6: **Architecture of the Encoder and MAE Decoder**

| **Encoder** | | | |
|---|---|---|---|
| **Layer Name** | **Input Size** | **Output Size** | **Architecture** |
| enc_res1 | $(1, 96, 96, 96)$ | $(512, 24, 24, 24)$ | $\begin{bmatrix} 4 \times 4 \times 4,\ 512 \\ 3 \times 3 \times 3,\ 512 \\ 3 \times 3 \times 3,\ 512 \end{bmatrix} \times 1$ |
| enc_res2.x | $(512, 24, 24, 24)$ | $(512, 24, 24, 24)$ | $\begin{bmatrix} 3 \times 3 \times 3,\ 512 \\ 3 \times 3 \times 3,\ 512 \\ 3 \times 3 \times 3,\ 512 \end{bmatrix} \times 7$ |
| **MAE Decoder** | | | |
| **Layer Name** | **Input Size** | **Output Size** | **Architecture** |
| trans_conv1 | $(512, 24, 24, 24)$ | $(32, 96, 96, 96)$ | $4 \times 4 \times 4,\ 32,\ \text{stride} = 4$ |
| dec_res1 | $(32, 96, 96, 96)$ | $(16, 96, 96, 96)$ | $\begin{bmatrix} 3 \times 3 \times 3,\ 16 \\ 3 \times 3 \times 3,\ 16 \\ 3 \times 3 \times 3,\ 16 \end{bmatrix} \times 1$ |
| final_recon | $(16, 96, 96, 96)$ | $(1, 96, 96, 96)$ | $3 \times 3 \times 3,\ 1,\ \text{stride} = 1$ |

#### S2.2 Mixture-of-Experts (MoE)

The hierarchical mixture-of-experts (MoE) module contains two sequential routing stages. The first stage performs modality-specific adaptation using four modality experts corresponding to T1-weighted, T2-weighted, fractional anisotropy (FA), and mean diffusivity (MD) images. The second stage performs age-specific adaptation using six developmental experts corresponding to the fetal, neonatal (0–3 months), infant ($<$2 years), child (2–18 years), adult (18–65 years), and aging ($>$65 years) stages.

Unlike sparse hard routing, all experts are evaluated for each sample and softly combined using learned gating weights. Each expert branch receives encoded MAE features of size $512 \times 24 \times 24 \times 24$. The expert architecture consists of two extended residual 3D convolutional blocks followed by a $1 \times 1 \times 1$ convolutional projection layer. Group normalization and ReLU activation are applied after the projection layer.

To enhance feature selectivity, a lightweight channel-attention branch is incorporated using two $1 \times 1 \times 1$ convolutions with a bottleneck dimension of 64, followed by sigmoid activation. The attended features are fused with the original input through a residual connection. The modality gating network predicts normalized blending weights from globally pooled encoder features using two fully connected layers with ReLU activation and dropout regularization. The age gating network additionally incorporates a learned age-embedding prior before predicting the routing weights. The complete architecture of the hierarchical MoE is summarized in Table S7.

Table S7: **Detailed architecture of the hierarchical MoE module**

| **Level 1: Modality MoE** | | | |
|---|---|---|---|
| **Layer Name** | **Input Size** | **Output Size** | **Architecture** |
| mod_expert.x | $(512, 24, 24, 24)$ | $(512, 24, 24, 24)$ | $\begin{bmatrix} \text{ExtResNetBlock}, 512 \\ \text{ExtResNetBlock}, 512 \\ 1 \times 1 \times 1, 512 \end{bmatrix} \times 4$ |
| mod_attention | $(512, 24, 24, 24)$ | $(512, 24, 24, 24)$ | $\begin{bmatrix} 1 \times 1 \times 1, 64 \\ \text{ReLU} \\ 1 \times 1 \times 1, 512 \\ \text{Sigmoid} \end{bmatrix}$ |
| mod_gate | $(512, 24, 24, 24)$ | $(4)$ | $\begin{bmatrix} \text{AvgPool3D}(1) \\ \text{Linear}(512, 128) \\ \text{ReLU} \\ \text{Dropout}(0.1) \\ \text{Linear}(128, 4) \\ \text{Softmax} \end{bmatrix}$ |
| mod_fusion | $4 \times (512, 24, 24, 24)$ | $(512, 24, 24, 24)$ | $Z_{\text{mod}} = \sum_{i=1}^{4} G_i^{\text{mod}} E_i^{\text{mod}}$ |
| **Level 2: Age MoE** | | | |
| **Layer Name** | **Input Size** | **Output Size** | **Architecture** |
| age_expert.x | $(512, 24, 24, 24)$ | $(512, 24, 24, 24)$ | $\begin{bmatrix} \text{ExtResNetBlock}, 512 \\ \text{ExtResNetBlock}, 512 \\ 1 \times 1 \times 1, 512 \end{bmatrix} \times 6$ |
| age_embedding | $(1)$ | $(16)$ | $\text{Embedding}(6, 16)$ |
| age_gate | $(512, 24, 24, 24) + (16)$ | $(6)$ | $\begin{bmatrix} \text{AvgPool3D}(1) \\ \text{Concat}(512 + 16) \\ \text{Linear}(528, 128) \\ \text{ReLU} \\ \text{Dropout}(0.1) \\ \text{Linear}(128, 6) \\ \text{Softmax} \end{bmatrix}$ |
| age_fusion | $6 \times (512, 24, 24, 24)$ | $(512, 24, 24, 24)$ | $Z_{\text{age}} = \sum_{j=1}^{6} G_j^{\text{age}} E_j^{\text{age}}$ |

##### S2.3 Age prediction

To provide developmental context for lifespan brain segmentation, we incorporated an auxiliary age prediction module that assigns each input scan to one of six developmental stages: fetal, neonatal, late infancy, childhood, adulthood, or aging[71]. As detailed in Table S8, the module reuses the shared MAE encoder and modality-specific mixture-of-experts module described above. The resulting feature representation is projected from 512 to 64 channels using a connector composed of a $1 \times 1 \times 1$ convolution, three-dimensional batch normalization, and a ReLU activation. The projected features are subsequently processed by a three-dimensional ResNet-18 classifier. Adaptive global average pooling, dropout, and a fully connected layer are then used to generate the six-class developmental-stage prediction.

The age prediction module is used only during segmentation inference to estimate the developmental stage of each input scan and provide the corresponding age prior to the segmentation model. It is not jointly optimized with the segmentation network and does not contribute an age-classification loss during segmentation training.

Table S8: **Architecture of the Age Prediction Model**

| **Shared MAE Encoder** | | | |
|---|---|---|---|
| **Modality MoE** | | | |
| **Connector** | | | |
| **Layer Name** | **Input Size** | **Output Size** | **Architecture** |
| connector | $(512, 24, 24, 24)$ | $(64, 24, 24, 24)$ | $\begin{bmatrix} 1 \times 1 \times 1, 64 \\ \text{BatchNorm3D} \\ \text{ReLU} \end{bmatrix}$ |

**ResNet-18 Classifier**

| Layer Name | Input Size | Output Size | Architecture |
| --- | --- | --- | --- |
| layer1.x | $(64, 24, 24, 24)$ | $(64, 24, 24, 24)$ | $\begin{bmatrix} 3 \times 3 \times 3,\ 64 \\ 3 \times 3 \times 3,\ 64 \end{bmatrix} \times 2$ |
| layer2.x | $(64, 24, 24, 24)$ | $(128, 12, 12, 12)$ | $\begin{bmatrix} 3 \times 3 \times 3,\ 128,\ \text{stride} = 2 \\ 3 \times 3 \times 3,\ 128 \end{bmatrix} \times 2$ |
| layer3.x | $(128, 12, 12, 12)$ | $(256, 6, 6, 6)$ | $\begin{bmatrix} 3 \times 3 \times 3,\ 256,\ \text{stride} = 2 \\ 3 \times 3 \times 3,\ 256 \end{bmatrix} \times 2$ |
| layer4.x | $(256, 6, 6, 6)$ | $(512, 3, 3, 3)$ | $\begin{bmatrix} 3 \times 3 \times 3,\ 512,\ \text{stride} = 2 \\ 3 \times 3 \times 3,\ 512 \end{bmatrix} \times 2$ |
| avgpool | $(512, 3, 3, 3)$ | $(512, 1, 1, 1)$ | AdaptiveAvgPool3D$(1)$ |
| dropout | $(512)$ | $(512)$ | Dropout$(0.5)$ |
| fc | $(512)$ | $(6)$ | Linear$(512, 6)$ |

#### S2.4 3D Masked Pseudo-Labeling (MPL)

The teacher and student networks share the same backbone architecture. Each network consists of the MAE encoder, hierarchical MoE module, Atrous Spatial Pyramid Pooling (ASPP) decoder[70] in Fig S1, transposed convolution upsampling layer and segmentation head. The teacher branch and student branch are architecturally identical; the only difference is the input type during training. The student branch receives masked source or target volumes, while the teacher branch receives the corresponding unmasked target volume. The student input has size $1 \times 96 \times 96 \times 96$. After the MAE encoder and MoE module, the latent feature size is $512 \times 24 \times 24 \times 24$. For GLC training, local and global features are concatenated before the decoder, producing a fused feature map of size $1024 \times 24 \times 24 \times 24$. The fused feature map is then passed through the ASPP decoder and segmentation head to generate a voxel-wise prediction with size $cls\_num \times 96 \times 96 \times 96$.

#### S2.5 3D Global-Local Collaboration (GLC)

The GLC module uses two parallel input streams with shared weights. The local stream receives a randomly sampled $96 \times 96 \times 96$ patch. The global stream receives a downsampled whole-volume scan resized to $96 \times 96 \times 96$. Both streams are encoded using the same MAE encoder and MoE module, resulting in feature maps of size $512 \times 24 \times 24 \times 24$. Before decoding, the global feature map is spatially aligned with the local feature map by cropping and interpolation. The local and aligned global feature maps are concatenated along the channel dimension, producing a $1024 \times 24 \times 24 \times 24$ fused feature representation. This fused representation is used as the input to the ASPP decoder.

#### S2.6 Cross-Modality Consistency Architecture

The cross-modality consistency module does not introduce additional trainable layers. It reuses the same teacher–student segmentation backbone to enforce prediction consistency across registered modalities from the same subject. For each training sample, two modalities are randomly selected from the available registered scans, such as T1w, T2w, FA, or MD images. One modality is passed to the teacher network as an unmasked input, while the paired modality is passed to the student network after random masking. Both branches produce voxel-wise segmentation probability maps with size $cls\_num \times 96 \times 96 \times 96$. The teacher prediction is detached from gradient computation and used as the consistency target. The student prediction is then optimized to match the teacher prediction from the paired modality. To make the constraint symmetric, the two modality directions are both used: modality $a$ supervises masked modality $b$, and modality $b$ supervises masked modality $a$. This design enforces that registered modalities from the same subject produce consistent anatomical segmentation maps, even though their image contrast is different.

Therefore, modalities with limited manual labels, such as FA and MD, can still contribute to training through consistency with better-labeled structural modalities. Because the consistency module operates only on the output probability maps, it is independent of the internal decoder architecture and can be applied without changing the number of parameters in the segmentation network.

**a** 3D Atrous Spatial Pyramid Pooling (**ASPP**)

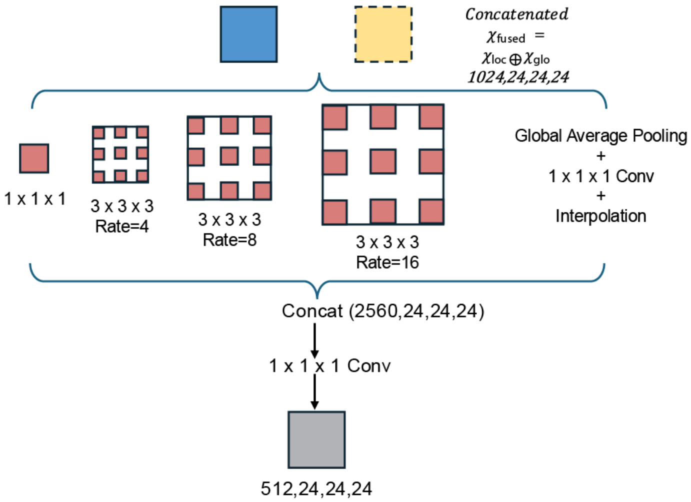


**b** Architectures of segmentation decoder

| Segmentation Decoder | | | |
| --- | --- | --- | --- |
| **Layer Name** | **Input Size** | **Output Size** | **Architecture** |
| ASPP | $(1024, 24, 24, 24)$ | $(512, 24, 24, 24)$ | Supplementary Fig. 1a |
| trans_conv2 | $(512, 24, 24, 24)$ | $(64, 96, 96, 96)$ | $4 \times 4 \times 4,\ 64,\ \text{stride} = 4$ |
| seg_head | $(64, 96, 96, 96)$ | $(\text{cls\_num}, 96, 96, 96)$ | $\begin{bmatrix} 3 \times 3 \times 3,\ 64 \\ 1 \times 1 \times 1,\ \text{cls\_num} \end{bmatrix} \times 1$ |

Fig. S1: Overview of the foundation model architecture.

#### S3. Training and fine-tuning settings

We used separate training protocols for self-supervised MAE pretraining and downstream segmentation fine-tuning. Detailed hyperparameters for each stage are summarized in Tables S9.

##### S3.1 MAE pretraining

During self-supervised pretraining, each mini-batch contained one randomly sampled local image patch, denoted by $x$, and one downsampled global image volume, denoted by $X$, from the same scan. The local patch $x$ was used to learn fine-scale anatomical and tissue-level representations, whereas the global volume $X$ preserved the broader spatial context of the whole brain. Both inputs were reconstructed using a masked autoencoding objective. The masking patch size listed in Table 8 was applied to the local patch $x$. For the downsampled global volume $X$, the masking patch size was set to one-half of the local masking patch size to account for its larger anatomical field of view. During pretraining, we applied random 3D affine augmentation, including isotropic scaling sampled from 75–150% and rotations sampled from $[-40^\circ, 40^\circ]$, to improve robustness to variations in brain size, orientation, and acquisition geometry.

##### S3.2 Segmentation fine-tuning and centralized UDA setting

For centralized unsupervised domain adaptation (UDA) for brain MRI segmentation, the training configurations are summarized in Table 9. Each mini-batch contained four inputs: a local–global pair, $(x_s, X_s)$, from the labeled source domain and a local–global pair, $(x_t, X_t)$, from the unlabeled target domain. All local patches and global volumes were resized to $96^3$ voxels. The source-domain data provided supervised segmentation labels, whereas the target-domain data were used for unsupervised adaptation through pseudo-labeling and teacher–student consistency learning. During the initial warm-up stage, the model was trained using only labeled source-domain data to establish a stable segmentation model before introducing target-domain pseudo-labels. After the warm-up stage, the teacher network was initialized from the student network and subsequently updated during training using an exponential moving average.

##### S3.3 Data augmentation

Different augmentation strengths were applied to the source and target domains. For the target domain, we used random 3D affine augmentation with isotropic scaling sampled from 70–130% and rotations sampled from $[-30^\circ, 30^\circ]$.

For the source domain, a stronger augmentation pipeline was applied to improve generalization from labeled source scans to unlabeled target scans. This pipeline included random 3D affine transformations with isotropic scaling sampled from 70–140% and rotations sampled from $[-30^\circ, 30^\circ]$, random bias-field augmentation, and random gamma intensity transformation with

$$\gamma \in \left[e^{-0.4}, e^{0.4}\right].$$

These augmentations were designed to simulate cross-site and cross-modality variations in image intensity, contrast, and spatial appearance.

Table S9: Training and fine-tuning configurations for MAE pretraining and segmentation

**MAE Pretraining Configurations**

| config | value |
| --- | --- |
| patch size | $96 \times 96 \times 96$ |
| local masking patch | $8 \times 8 \times 8$ |
| global masking patch | $4 \times 4 \times 4$ |
| masking ratio | 70% |
| optimizer | AdamW |
| learning rate | $2 \times 10^{-4}$ |
| weight decay | 0.05 |
| momentum | $\beta_1{=}0.9,\ \beta_2{=}0.95$ |
| lr scheduler | cosine annealing |
| epochs | 300 |
| batch size | 4 |
| iters/epoch | 500 |
| aug. prob. | 0.35 |
| augmentation | random affine |

**Fine-tuning Configurations**

| config | value |
| --- | --- |
| patch size | $96 \times 96 \times 96$ |
| local masking patch | $8 \times 8 \times 8$ |
| global masking patch | $4 \times 4 \times 4$ |
| masking ratio | 70% |
| optimizer | AdamW |
| learning rate | $1 \times 10^{-4}$ |
| weight decay | 0.01 |
| momentum | $\beta_1{=}0.9,\ \beta_2{=}0.999$ |
| lr scheduler | cosine WR |
| total epochs | 100 |
| warmup epochs | first 50 |
| early stop | 50 |
| batch size | 1 |
| iters/epoch | 100 |
| augmentation | random affine |
| source aug. | random bias field |
| target aug. | random gamma |
| source prediction weight | $\beta{=}0.5$ |
| EMA update weight | $\alpha{=}0.999/0.9999$ |
| auxiliary global loss weight | $\gamma{=}0.05$ |
| cosine similarity weight | $\delta{=}0.05$ |
| cross-modality consistency weight | $\lambda{=}0.05$ |

### S4. Segmentation benchmarking across lifespan cohorts

#### S4.1 Baseline

FreeSurfer: FreeSurfer[72,73] is a widely used atlas-based neuroimaging pipeline for cortical and subcortical segmentation, cortical surface reconstruction, and morphometric analysis. The framework combines intensity normalization, atlas registration, topology correction, and probabilistic labeling to generate anatomically consistent whole-brain segmentations. Because FreeSurfer was primarily developed for adult structural MRI, its performance can degrade substantially for fetal and neonatal scans due to lower tissue contrast, rapid developmental changes, motion artifacts, and incomplete myelination. To improve applicability across developmental stages, several extensions and infant-specific variants have been introduced, including infant FreeSurfer for neonatal and infant MRI processing. Nevertheless, fetal MRI support remains limited, particularly for fine-grained subcortical segmentation under severe motion and low-resolution acquisition settings.

FastSurfer: FastSurferCNN[74,75]is a 2D fully convolutional architecture designed for fast whole-brain segmentation and serves as the segmentation module within the FastSurfer pipeline. The network follows an encoder–decoder design similar to QuickNAT but introduces several architectural improvements: competitive dense blocks (replacing concatenation with maxout operations) to encourage feature competition, unpooling layers for spatially accurate upsampling, and a wider contextual field to better capture neuroanatomical boundaries. FastSurferCNN predicts 2D segmentations for axial, coronal, and sagittal slices, which are combined through a multi-view aggregation strategy to produce the final 3D mask. In its original formulation, FastSurfer is trained on FreeSurfer-derived labels for 95 anatomical structures, providing a high-speed alternative to traditional surface-based processing. Because the method relies on 2D slice-wise predictions, its performance can vary across views, especially for small or discontinuous subcortical structures. In addition, FastSurfer was primarily developed for adult structural MRI and does not provide dedicated infant, fetal segmentation models.

SynthSeg: SynthSeg[76,77,78] is a contrast-agnostic segmentation framework trained with synthetic images to improve robustness across MRI contrasts, resolutions, and acquisition protocols. It provides separate models for adult, infant, and fetal brain MRI segmentation, enabling application across multiple developmental stages. However, the fetal model uses a reduced label protocol and does not provide the full set of detailed subcortical labels available in the adult and infant models. In our benchmark, this limits direct comparison for fine-grained fetal subcortical segmentation, especially when evaluating structures such as the hippocampus, amygdala, caudate, putamen, pallidum, thalamus, and accumbens.

BrainParc: BrainParc[79] is a deep-learning-based whole-brain segmentation framework designed for automated cortical and subcortical parcellation from structural MRI. The method uses convolutional neural networks trained on atlas-derived anatomical labels to generate volumetric segmentation maps with improved computational efficiency compared with traditional atlas-registration approaches. BrainParc primarily targets pediatric and adult structural MRI and provides detailed whole-brain anatomical labeling. However, the framework does not provide dedicated fetal MRI segmentation models, limiting its applicability to early prenatal neuroimaging data with severe motion artifacts and rapidly changing anatomy.

nnU-Net: nnU-Net[80] is a self-configuring segmentation framework that automatically adapts its network architecture, data preprocessing strategies, and training pipelines to the characteristics of a given dataset. Following the original design, we relied entirely on nnU-Net’s built-in mechanisms, including its automated determination of patch size, batch size, normalization scheme, deep supervision, and data augmentation policies. For our experiments, we use the default 3D full-resolution configuration. During training, the model optimized the standard combination of Dice loss and cross-entropy loss under the framework’s predefined schedule, including the default learning rate, optimizer settings, and training epochs. After training, inference was performed using nnU-Net’s standard test-time augmentation and sliding-window strategy.

#### S4.2. Evaluation datasets, label harmonization, and benchmarking protocol

Segmentation labels, cohort sources, and train–test splits are described in detail in the Methods. Briefly, supervised training used labeled scans from dHCP[26], BCP[81], CANDI[15], Colin27[20], and OASIS[49], with subject-level 80/20 training and held-out testing splits. Independent out-of-domain evaluation was performed on CRL atlas[82], M-CRIB[44] neonatal, and ADNI[4] aging cohorts. Labels from CANDI, Colin27, OASIS, and ADNI were based on manual anatomical labeling following the Neuromorphometrics[83] protocol. All labels were harmonized to the unified lifespan segmentation protocol before evaluation, with method-specific comparisons restricted to overlapping anatomical labels when a baseline did not provide the full label set.

We compared NeuroLS with five representative segmentation baselines: FreeSurfer, FastSurfer, SynthSeg, BrainParc, and nnU-Net. For FreeSurfer, the standard FreeSurfer pipeline was used for childhood, adult, and aging scans, whereas the infant FreeSurfer pipeline was used for fetal, neonatal, and infant scans when applicable. FastSurfer was evaluated using the publicly released pretrained model; because no fetal, neonatal, or infant-specific FastSurfer model was available, evaluation was restricted to the supported age ranges. SynthSeg was evaluated using age-appropriate released models: the standard SynthSeg model for childhood, adult, and aging scans, the infant SynthSeg model for neonatal and infant scans, and the fetal SynthSeg model for fetal scans. Because the fetal SynthSeg label protocol was not fully consistent with our unified label space, ventral diencephalon was merged with brainstem, and only total subcortical gray matter was evaluated for fetal subcortical structures. BrainParc was evaluated using the published checkpoint and was not applied to fetal scans because no fetal-specific model was available. nnU-Net was trained using the same labeled training data and subject-level splits as NeuroLS to provide a strong supervised baseline under matched training and evaluation conditions.

All methods were evaluated using the same held-out test sets after label harmonization. Segmentation performance was quantified using Dice similarity coefficient (DSC) and normalized surface Dice (NSD)[84].

$$\mathrm{DSC}(\hat{Y}, Y) = \frac{2|\hat{Y} \cap Y|}{|\hat{Y}| + |Y|}, \qquad \mathrm{NSD}(\hat{Y}, Y) = \frac{|\partial \hat{Y} \cap B_{\partial Y}| + |\partial Y \cap B_{\partial \hat{Y}}|}{|\partial \hat{Y}| + |\partial Y|} \tag{1}$$

The **DSC** measures volumetric overlap between a prediction $\hat{Y}$ and the manual ground truth $Y$, and **NSD** evaluates boundary agreement within a tolerance $\tau$. $B_{\partial \hat{Y}}$ and $B_{\partial Y}$ denote tolerance bands around the prediction and ground-truth boundaries with $\tau = 1$. For structures not available or not compatible with the output label space of a given baseline, evaluation was limited to the overlapping anatomical labels to ensure a fair comparison.

##### S4.3. In-domain segmentation performance across six lifespan stages

We evaluated in-domain segmentation performance across six developmental and aging stages, including fetal, neonatal, infant, child, adult, and aging cohorts. Dice similarity coefficient (DSC) (**Extended Data Fig. 3**) and normalized surface Dice (NSD) (Table S10) were computed for each anatomical region, with stage-specific quantitative results reported. Qualitative segmentation examples are shown in Fig S2, S3, S4, S5, S6, S7, including axial, coronal, and sagittal views, together with center-region zoomed-in views to better illustrate anatomical boundary accuracy and regional segmentation details. Detailed stage- and region-specific NSD results are provided in **Supplementary Data II**.

Across the six in-domain test sets, NeuroLS achieved the best overall performance in most stages and anatomical regions, demonstrating robust segmentation accuracy across large age-related variation in brain anatomy and image contrast. NeuroLS showed consistently high DSC and NSD for major tissue compartments, including cortical gray matter, cerebral white matter, ventricles, cerebellum, brainstem, and subcortical gray matter regions. In the aging cohort, NeuroLS achieved an average DSC of 89.4% and NSD of 94.1%, with the highest regional DSC and NSD reaching 95.2% and 99.7%, respectively. Regional variance was also generally lower for NeuroLS, indicating more stable performance across subjects within each lifespan stage.

Although NeuroLS showed the strongest overall performance, nnU-Net achieved slightly higher accuracy for selected regions in some early-life cohorts, particularly in neonatal and infant data. These differences were region-specific and did not change the overall pattern that NeuroLS provided the most consistent segmentation performance across the full lifespan. In fetal data, comparison with SynthSeg was limited by differences in label definitions: SynthSeg provides fewer fetal-compatible labels, including total subcortical gray matter rather than individual subcortical nuclei, merged

Table S10: **In-domain segmentation performance across the lifespan (NSD).** Normalized surface Dice (NSD) is reported as mean±standard deviation for each age stage. Bold indicates the best performance in each column. For SynthSeg's Fetal outputs, results were only available for merged labels: Subcortical, spanning Hipp, Amyg, Caud, Put, Pall, Thal, and Acc; CBM Ctx+WM, spanning CBM Ctx and CBM WM; and Brainstem+Ventral DC, spanning Brainstem and Ventral DC.

**Aging**

| Method | Avg | GM | WM | Vent | CBM Ctx | CBM WM | Brainstem | Ventral DC | Thal | Caud | Put | Pall | Hipp | Amyg | Acc |
|---|---|---|---|---|---|---|---|---|---|---|---|---|---|---|---|
| FreeSurfer | 79.8±3.2 | 84.5±2.6 | 92.4±2.1 | 88.0±2.8 | 79.2±1.7 | 81.5±6.2 | 76.6±4.3 | 74.6±3.5 | 76.5±3.7 | 77.2±8.4 | 89.0±2.9 | 77.2±4.6 | 80.6±4.9 | 64.2±13.3 | 75.8±6.7 |
| BrainParc | 75.8±3.3 | 84.3±3.5 | 89.4±5.1 | 89.5±2.9 | 77.7±4.9 | 77.2±3.4 | 64.9±3.1 | 56.9±2.3 | 79.1±4.3 | 83.9±10.8 | 84.2±5.7 | 75.0±9.8 | 79.1±3.3 | 53.5±7.5 | 66.8±6.3 |
| SynthSeg | 77.7±2.9 | 84.9±1.9 | 84.6±3.7 | 92.4±2.0 | 75.4±5.6 | 70.4±8.6 | 70.3±3.2 | 77.0±3.6 | 74.9±2.9 | 89.6±4.3 | 81.0±7.3 | 82.2±11.3 | 83.6±3.5 | 59.5±7.1 | 62.6±7.8 |
| FastSurfer | 81.0±1.8 | 86.6±3.1 | 87.3±3.7 | 88.7±2.2 | 83.3±1.7 | 81.3±4.5 | 78.2±2.7 | 76.2±4.0 | 79.6±3.6 | 80.6±6.2 | 87.2±6.2 | 75.7±5.8 | 85.5±3.6 | 66.4±8.2 | 76.8±7.0 |
| nnU-Net | 90.2±2.3 | 95.8±1.5 | 95.7±2.7 | 94.6±1.6 | 89.5±3.8 | 89.8±3.9 | 89.3±3.3 | 75.1±5.3 | 86.4±3.9 | 94.4±4.1 | 92.4±6.3 | 89.8±5.6 | 88.8±6.0 | 89.2±7.0 | 92.8±3.9 |
| NeuroLS | **94.1±1.2** | **95.8±0.9** | **96.4±1.6** | **96.7±1.0** | **90.2±2.3** | **91.0±3.2** | **95.3±1.9** | **93.0±2.7** | **92.6±2.5** | **96.2±1.8** | **94.8±3.4** | **92.1±3.6** | **94.2±1.1** | **94.1±3.4** | **95.2±2.4** |

**Adulthood**

| Method | Avg | GM | WM | Vent | CBM Ctx | CBM WM | Brainstem | Ventral DC | Thal | Caud | Put | Pall | Hipp | Amyg | Acc |
|---|---|---|---|---|---|---|---|---|---|---|---|---|---|---|---|
| FreeSurfer | 78.2±1.6 | 87.4±1.4 | 92.7±1.6 | 86.4±3.4 | 83.3±2.2 | 80.2±4.9 | 70.6±4.1 | 61.0±3.0 | 72.1±5.6 | 84.8±6.3 | 80.9±2.9 | 70.3±6.4 | 83.5±4.4 | 59.5±6.5 | 82.3±3.0 |
| BrainParc | 74.2±1.6 | 83.6±2.0 | 91.4±2.3 | 86.4±3.2 | 83.8±3.4 | 77.1±7.2 | 64.3±1.9 | 52.9±2.9 | 72.3±3.7 | 81.4±8.9 | 77.3±2.6 | 66.7±6.1 | 80.3±2.7 | 49.7±3.8 | 70.9±4.5 |
| SynthSeg | 76.8±1.5 | 87.9±1.1 | 90.6±0.9 | 88.0±2.7 | 71.7±5.0 | 75.7±7.0 | 66.4±4.7 | 71.0±3.2 | 77.7±3.3 | 78.9±9.1 | 78.5±2.9 | 81.8±4.8 | 80.2±3.3 | 51.8±5.2 | 75.1±3.4 |
| FastSurfer | 78.1±1.6 | 86.0±1.8 | 92.4±1.1 | 87.9±2.7 | 84.2±3.5 | 79.1±6.5 | 73.7±2.9 | 63.1±3.3 | 73.4±3.7 | 83.9±7.7 | 81.0±3.1 | 68.9±8.0 | 83.3±4.4 | 55.9±6.0 | 80.5±3.1 |
| nnU-Net | 69.7±1.5 | 90.3±1.5 | 88.8±2.5 | 69.3±7.3 | 82.5±5.9 | 72.3±9.0 | 67.9±3.4 | 54.1±8.0 | 66.3±2.3 | 65.8±5.0 | 71.6±6.1 | 56.9±7.9 | 72.3±6.2 | 58.0±12.9 | 53.3±12.3 |
| NeuroLS | **92.2±1.1** | **95.0±0.7** | **97.2±0.7** | **95.8±1.0** | **87.3±2.7** | **87.9±3.0** | **94.2±2.0** | **92.6±1.6** | **88.6±2.6** | **94.9±2.8** | **93.3±3.9** | **88.1±5.2** | **93.1±1.8** | **89.9±3.7** | **93.3±1.6** |

**Childhood**

| Method | Avg | GM | WM | Vent | CBM Ctx | CBM WM | Brainstem | Ventral DC | Thal | Caud | Put | Pall | Hipp | Amyg | Acc |
|---|---|---|---|---|---|---|---|---|---|---|---|---|---|---|---|
| FreeSurfer | 74.3±6.4 | 74.3±7.7 | 79.9±7.5 | 79.9±4.4 | 75.8±10.4 | 77.8±9.5 | 63.6±5.6 | 67.5±1.7 | 70.9±10.8 | 80.9±7.8 | 81.6±4.0 | 73.1±5.8 | 77.3±6.7 | 60.6±10.5 | 77.1±5.3 |
| BrainParc | 71.5±6.8 | 65.8±4.8 | 88.8±4.7 | 83.1±4.1 | 70.8±10.1 | 69.9±11.3 | 52.9±10.5 | 54.4±4.0 | 71.8±7.1 | 87.9±5.8 | 85.3±4.8 | 78.4±7.1 | 72.7±10.9 | 57.9±6.1 | 61.9±14.8 |
| SynthSeg | 76.4±6.1 | 71.0±6.1 | 81.9±4.7 | 84.4±0.7 | 76.4±5.3 | 75.3±8.3 | 73.3±10.5 | 73.9±6.8 | 76.3±3.2 | 88.3±6.3 | 80.1±9.5 | 80.1±10.4 | 81.2±7.1 | 65.0±5.5 | 62.9±12.2 |
| FastSurfer | 78.5±5.6 | 69.5±6.2 | 85.9±4.8 | 83.8±1.5 | 82.2±6.2 | 76.5±11.2 | 74.4±7.6 | 74.6±5.9 | 77.9±7.3 | 87.0±4.5 | 86.1±4.4 | 75.6±9.1 | 82.0±4.6 | 67.4±6.8 | 75.9±13.9 |
| nnU-Net | 82.5±3.3 | 89.3±3.4 | **94.2±2.3** | 91.4±1.6 | 79.0±3.0 | 72.8±7.7 | 81.4±6.0 | 70.2±4.0 | 80.8±1.2 | 91.4±3.7 | 91.6±4.8 | 81.9±5.2 | 85.3±6.0 | 67.6±8.2 | 77.6±7.1 |
| NeuroLS | **87.4±4.0** | **91.1±1.9** | 94.2±1.9 | **92.8±0.7** | **86.3±2.7** | **83.5±6.1** | **85.3±7.6** | **81.0±2.7** | **86.8±2.5** | **94.6±4.8** | **92.2±5.1** | **84.4±6.4** | **89.1±3.6** | **76.0±6.3** | **86.5±10.9** |

**Late Infancy**

| Method | Avg | GM | WM | Vent | CBM Ctx | CBM WM | Brainstem | Ventral DC | Thal | Caud | Put | Pall | Hipp | Amyg | Acc |
|---|---|---|---|---|---|---|---|---|---|---|---|---|---|---|---|
| FreeSurfer | 62.0±3.6 | 78.2±3.4 | 64.1±8.3 | 75.3±13.3 | 60.5±3.2 | 55.2±4.5 | 81.2±5.3 | 54.6±5.5 | 59.5±9.5 | 68.1±16.1 | 52.2±10.6 | 40.3±8.5 | 61.7±6.6 | 65.5±7.1 | 36.7±6.4 |
| BrainParc | 77.3±3.7 | 87.4±4.4 | 81.1±9.5 | 89.0±3.6 | 70.5±7.4 | 71.6±7.3 | 79.2±2.8 | 60.5±5.3 | 83.7±6.2 | 89.9±3.8 | 77.9±4.6 | 80.8±4.0 | 78.2±6.5 | 74.7±6.5 | 57.4±7.5 |
| SynthSeg | 84.3±3.7 | 83.4±2.3 | 82.7±3.1 | 87.7±3.6 | 68.0±3.6 | 78.5±11.1 | 83.4±5.6 | 91.2±11.3 | 95.4±5.9 | 95.1±2.4 | 86.3±2.9 | 79.4±5.2 | 83.3±5.5 | 91.3±5.7 | 74.5±7.4 |
| nnU-Net | 92.6±2.5 | **94.5±1.9** | **94.1±2.1** | 93.5±3.0 | **88.4±4.6** | **85.9±7.2** | **95.6±1.6** | 83.5±8.4 | 96.0±3.9 | 96.0±2.3 | 94.8±2.1 | 91.9±4.5 | **94.6±3.4** | **95.6±3.4** | 91.2±7.2 |
| NeuroLS | **92.7±2.8** | 91.8±1.7 | 90.4±3.6 | **93.6±2.5** | 87.0±5.0 | 83.1±7.5 | 94.7±1.6 | **93.0±9.0** | **97.0±4.5** | **96.8±2.3** | **95.3±2.1** | **93.1±3.7** | 93.5±3.9 | 95.3±4.1 | **92.5±4.7** |

**Neonatal**

| Method | Avg | GM | WM | Vent | CBM Ctx | CBM WM | Brainstem | Ventral DC | Thal | Caud | Put | Pall | Hipp | Amyg | Acc |
|---|---|---|---|---|---|---|---|---|---|---|---|---|---|---|---|
| FreeSurfer | 65.8±3.7 | 81.6±5.6 | 68.1±11.0 | 81.8±7.1 | 61.5±4.1 | 55.5±6.1 | 85.7±2.7 | 70.4±5.5 | 56.8±2.3 | 59.8±13.0 | 54.5±13.3 | 42.0±14.6 | 65.4±8.7 | 71.6±3.8 | 44.1±7.0 |
| BrainParc | 65.1±4.8 | 81.1±6.6 | 67.3±10.2 | 88.4±6.7 | 51.3±15.0 | 56.7±9.9 | 74.9±3.8 | 55.9±3.6 | 55.6±12.6 | 73.8±6.5 | 61.0±4.0 | 71.0±5.0 | 63.7±9.0 | 64.2±8.2 | 48.5±8.1 |
| SynthSeg | 80.1±3.9 | 85.3±2.3 | 87.4±4.3 | 85.1±4.9 | 64.0±4.6 | 76.8±7.5 | 78.9±4.3 | 76.3±14.6 | 88.3±5.6 | 87.1±6.0 | 81.5±3.5 | 75.8±8.3 | 78.8±8.0 | 84.2±5.8 | 71.4±13.0 |
| nnU-Net | 91.6±4.5 | **97.1±1.1** | **96.4±1.5** | 93.4±4.3 | 88.9±6.1 | **81.7±10.6** | 91.4±6.4 | 92.3±5.7 | 95.6±2.6 | 92.7±3.7 | 93.6±3.6 | 86.5±9.8 | 91.8±3.6 | 93.9±5.0 | 87.3±16.3 |
| NeuroLS | **92.2±2.2** | 92.5±1.4 | 89.5±2.7 | **93.9±2.6** | **89.5±4.9** | 81.3±7.1 | **93.7±3.4** | **93.7±5.0** | **97.3±1.2** | **95.0±1.0** | **93.8±3.1** | **90.4±6.4** | **94.8±1.4** | **96.8±2.9** | **88.5±14.2** |

**Fetal**

| Method | Avg | GM | WM | Vent | CBM Ctx | CBM WM | Brainstem | Ventral DC | Thal | Caud | Put | Pall | Hipp | Amyg | Acc |
|---|---|---|---|---|---|---|---|---|---|---|---|---|---|---|---|
| FreeSurfer | 63.5±4.5 | 87.2±1.6 | 81.9±3.6 | 71.9±15.4 | 63.2±12.3 | 42.7±7.3 | 75.1±5.9 | 45.8±8.3 | 57.6±8.2 | 54.7±6.6 | 60.1±6.1 | 47.5±10.9 | 68.4±5.8 | 67.4±3.9 | 65.7±10.2 |
| SynthSeg | 72.8±2.6 | 92.4±4.1 | 81.2±5.2 | 67.1±8.0 | 74.5±4.3 | | 74.0±2.2 | | 47.7±2.7 | | | | | | |
| nnU-Net | 91.4±1.0 | 96.8±1.1 | 94.2±1.5 | 86.5±3.1 | 91.0±2.8 | 82.5±8.6 | 93.2±0.7 | 72.4±6.7 | 93.1±2.2 | 93.0±3.6 | 93.5±5.7 | 95.3±2.5 | 91.3±3.6 | 98.7±1.3 | 97.6±2.0 |
| NeuroLS | **96.8±1.1** | **98.6±0.4** | **97.9±0.6** | **97.8±1.6** | **93.7±3.0** | **84.6±7.5** | **94.9±0.6** | **96.9±1.0** | **98.7±0.8** | **98.2±2.0** | **99.2±0.2** | **98.2±1.0** | **98.1±1.3** | **99.7±0.4** | **98.8±1.1** |

GM: gray matter; WM: white matter; Vent: ventricles; Hipp: hippocampus; Amyg: amygdala; Caud: caudate; Put: putamen; Pall: pallidum; Thal: thalamus; Acc: accumbens; CBM Ctx: cerebellar cortex; CBM WM: cerebellar white matter; Ventral DC: ventral diencephalon.

brainstem and ventral diencephalon labels, and merged cerebellar cortex and white matter labels. Therefore, fetal comparisons involving SynthSeg were restricted to the overlapping label set.

Together, these in-domain results show that NeuroLS provides accurate and stable segmentation across fetal, neonatal, infant, child, adult, and aging brains, while maintaining broad anatomical coverage and consistent label definitions across the lifespan.

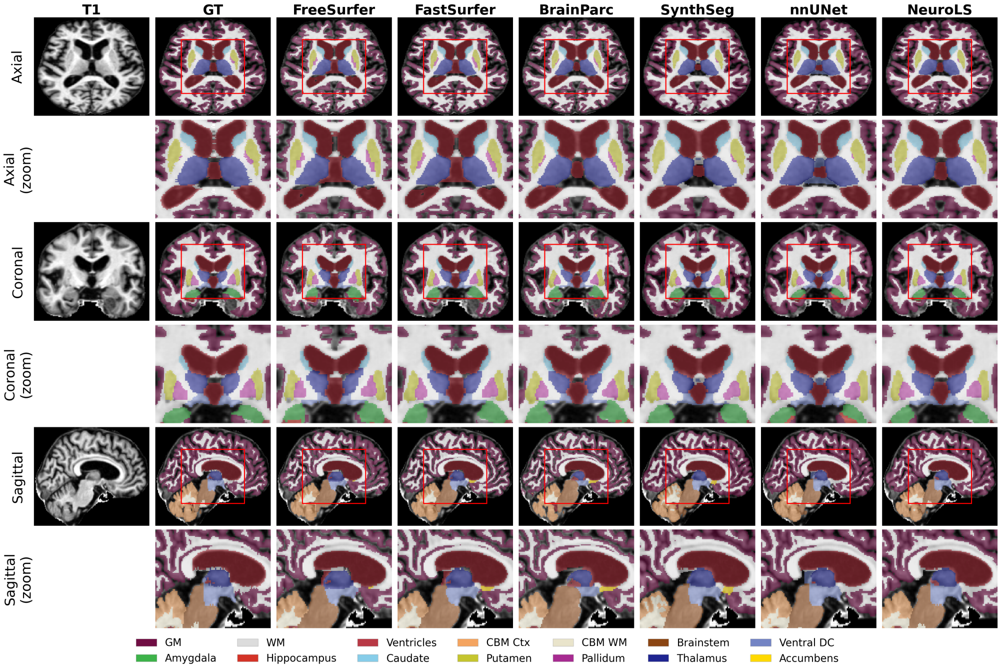


Fig. S2: **In-domain segmentation visualization in the aging-stage cohort.** Representative axial, coronal, and sagittal views are shown with corresponding center-region zoomed views, comparing ground-truth labels with segmentations from FreeSurfer, FastSurfer, BrainParc, SynthSeg, nnU-Net, and NeuroLS.

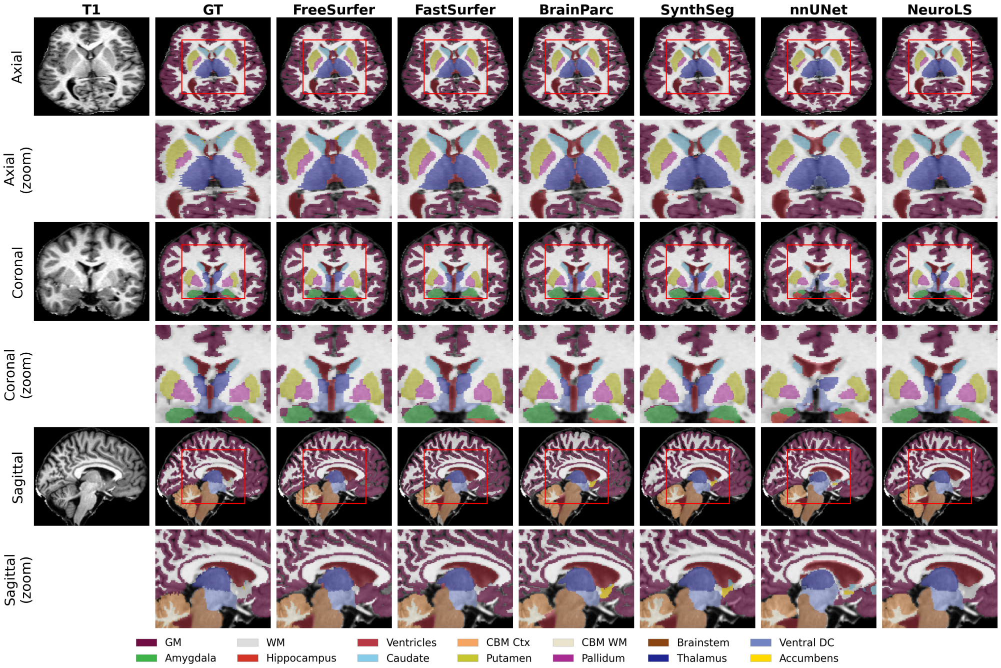


Fig. S3: **In-domain segmentation visualization in the adult-stage cohort.** Representative axial, coronal, and sagittal views are shown with corresponding center-region zoomed views, comparing ground-truth labels with segmentations from FreeSurfer, FastSurfer, BrainParc, SynthSeg, nnU-Net, and NeuroLS.

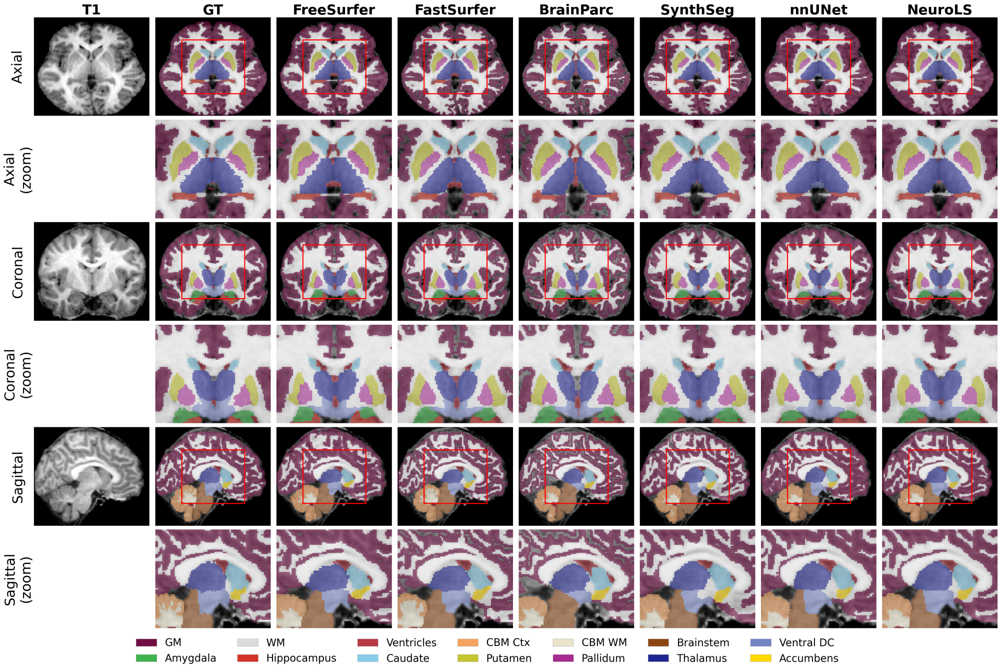


Fig. S4: **In-domain segmentation visualization in the child-stage cohort.** Representative axial, coronal, and sagittal views are shown with corresponding center-region zoomed views, comparing ground-truth labels with segmentations from FreeSurfer, FastSurfer, BrainParc, SynthSeg, nnU-Net, and NeuroLS.

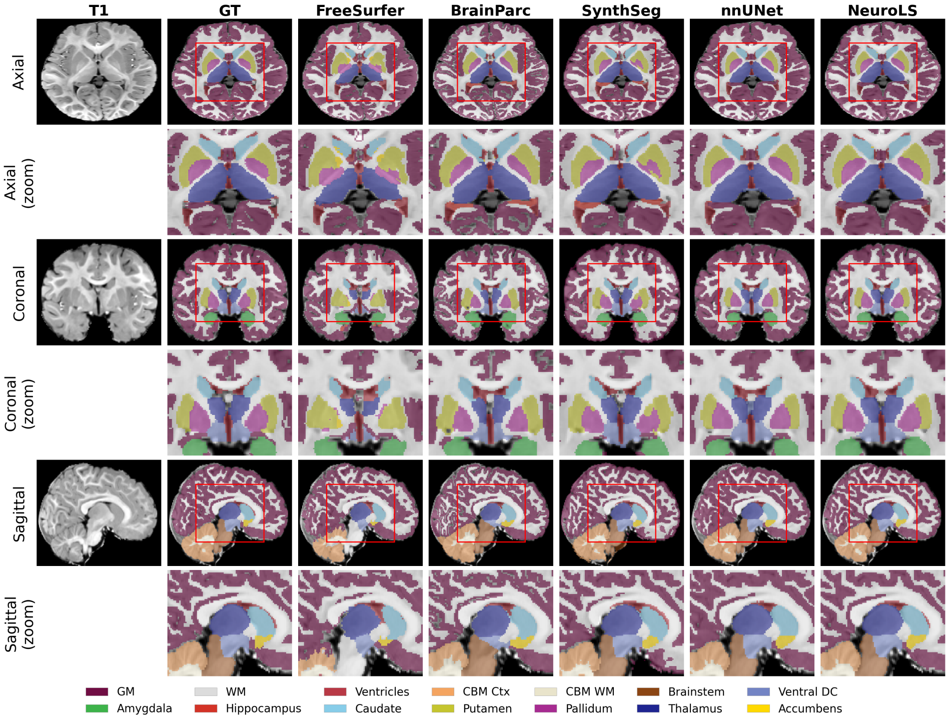


Fig. S5: **In-domain segmentation visualization in the infant-stage cohort.** Representative axial, coronal, and sagittal views are shown with corresponding center-region zoomed views, comparing ground-truth labels with segmentations from FreeSurfer, BrainParc, SynthSeg, nnU-Net, and NeuroLS.

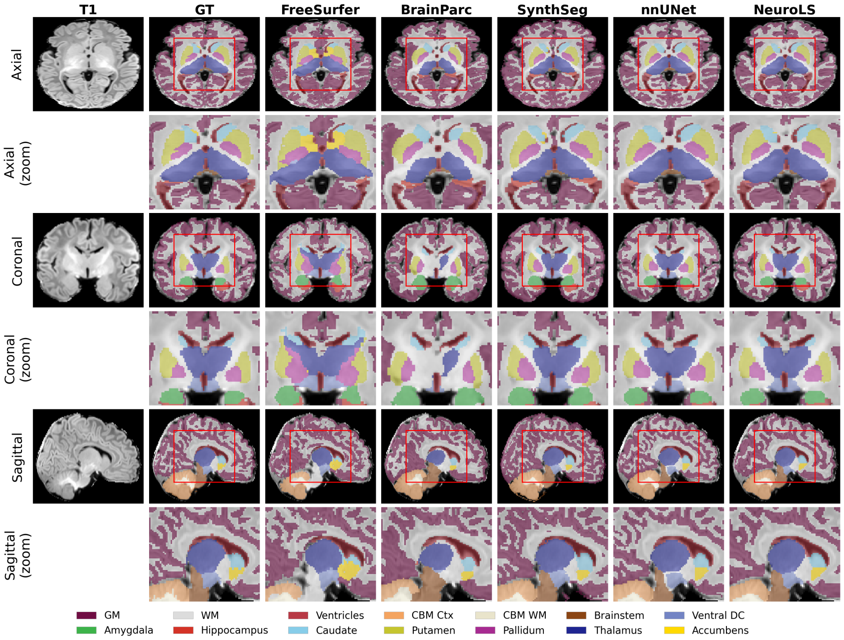


Fig. S6: **In-domain segmentation visualization in the neonatal-stage cohort.** Representative axial, coronal, and sagittal views are shown with corresponding center-region zoomed views, comparing ground-truth labels with segmentations from FreeSurfer, BrainParc, SynthSeg, nnU-Net, and NeuroLS.

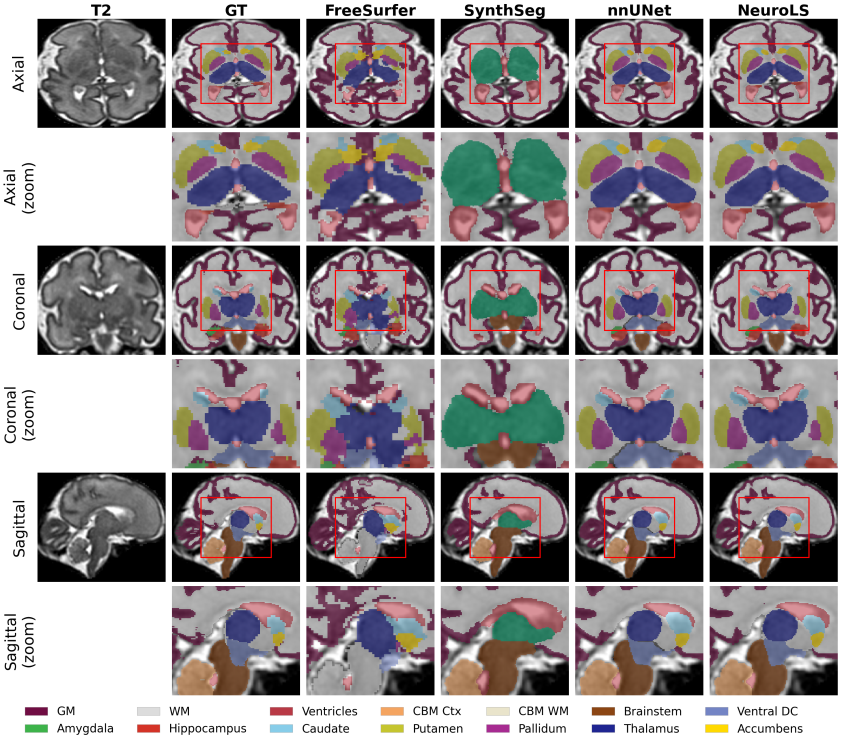


Fig. S7: **In-domain segmentation visualization in the fetal-stage cohort.** Representative axial, coronal, and sagittal views are shown with corresponding center-region zoomed views, comparing ground-truth labels with segmentations from FreeSurfer, SynthSeg, nnU-Net, and NeuroLS.

##### S4.4. Out-domain segmentation performance

We further evaluated the out-domain generalization performance of NeuroLS using three independent external datasets spanning different lifespan stages: ADNI for the aging stage, M-CRIB for the neonatal stage, and CRL-Atlas for the fetal stage. These datasets were not used for model training and therefore provided an independent assessment of cross-dataset robustness. Dice similarity coefficient (DSC) (**Extended Data Fig. 3**) and normalized surface Dice (NSD) (Table S11)were computed for each anatomical region and compared across methods. Qualitative segmentation examples are shown in Fig S8, S9, S10, including axial, coronal, and sagittal views, together with center-region zoomed-in views to better illustrate anatomical boundary accuracy and regional segmentation details. Detailed stage- and region-specific NSD results are provided in **Supplementary Data III**.

Across the external datasets, NeuroLS showed strong out-domain generalization and achieved the highest overall performance in both ADNI and M-CRIB. In M-CRIB, NeuroLS achieved an average DSC of 87.3% and an average NSD of 93.3%, demonstrating robust neonatal segmentation performance despite differences in imaging protocol, anatomy, and annotation source. In ADNI, NeuroLS also achieved the best overall performance, indicating stable generalization to independent aging-stage MRI data.

For the fetal CRL-Atlas evaluation, label harmonization was required because several atlas labels were defined differently from the NeuroLS segmentation protocol. Specifically, putamen and pallidum were merged, caudate and accumbens were merged, cerebellar cortex and cerebellar white matter were merged, and brainstem and ventral diencephalon were merged. The cavum label was assigned to the ventricular compartment, and the ganglionic eminence label was mapped to the caudate compartment for matched evaluation. Labels that were specific to the fetal atlas and not represented in the NeuroLS protocol, such as transient fetal zones, were not included in the quantitative comparison. Therefore, fetal out-domain evaluation was performed only on the harmonized overlapping label set.

Overall, these out-domain results demonstrate that NeuroLS generalizes well to independent datasets across aging, neonatal, and fetal stages. The results also highlight the importance of label harmonization for fetal atlas evaluation, where developmental-stage-specific anatomical labels may not have direct one-to-one correspondence with lifespan segmentation protocols.

Table S11: **Out-of-domain segmentation performance (NSD).** Normalized surface Dice (NSD) is reported as mean±standard deviation for each age stage. Bold indicates the best performance in each column. Column sets differ by age stage because the underlying ground-truth protocol provides different structure granularity (e.g. Fetal T2w Atlas labels merge Caudate+Accumbens, Putamen+Pallidum, and Brainstem+Ventral DC). For SynthSeg’s Fetal T2w Atlas outputs, results were only available for a merged Subcortical label spanning Thal, Caud+Acc, Put+Pall, Hipp, and Amyg.

**Adult**

| Method | Avg | GM | WM | Vent | CBM Ctx | CBM WM | Brainstem | Ventral DC | Thal | Caud | Put | Pall | Hipp | Amyg | Acc |
|---|---|---|---|---|---|---|---|---|---|---|---|---|---|---|---|
| FreeSurfer | 57.9±14.1 | 67.8±17.3 | 63.1±17.4 | 63.6±15.1 | 58.2±15.5 | 53.4±11.9 | 57.5±13.6 | 55.4±15.4 | 53.8±14.7 | 59.2±14.7 | 60.3±15.2 | 48.7±13.2 | 63.5±17.1 | 53.8±13.6 | 54.4±14.8 |
| BrainParc | 57.9±12.7 | 67.6±17.1 | 61.7±17.7 | 70.1±15.1 | 61.9±14.8 | 52.6±12.2 | 52.3±10.7 | 49.9±7.1 | 56.4±14.4 | 68.4±14.9 | 60.5±14.2 | 51.7±13.3 | 64.6±17.1 | 46.1±9.4 | 49.8±13.2 |
| SynthSeg | 54.1±13.6 | 59.2±17.5 | 55.0±16.7 | 63.1±16.0 | 52.4±15.3 | 47.9±12.5 | 51.1±13.3 | 56.0±16.1 | 51.9±15.1 | 63.1±15.1 | 55.3±13.4 | 56.1±15.5 | 60.2±17.0 | 46.5±9.1 | 48.6±10.8 |
| FastSurfer | 58.1±13.7 | 68.5±16.8 | 58.9±17.6 | 64.1±14.8 | 58.8±15.1 | 51.6±12.5 | 58.0±13.3 | 56.0±15.0 | 55.3±14.3 | 62.3±15.0 | 62.3±14.2 | 48.8±12.5 | 65.5±16.6 | 51.1±12.5 | 53.6±13.0 |
| nnU-Net | 56.9±12.4 | 67.2±17.6 | 65.6±18.9 | 69.0±14.4 | 62.2±14.9 | 57.6±13.2 | 50.6±12.6 | 44.7±4.8 | 46.5±10.3 | 64.7±15.8 | 57.7±13.9 | 50.7±14.8 | 56.3±15.2 | 55.8±15.5 | 52.4±15.8 |
| NeuroLS | **69.9±15.7** | **73.1±16.8** | **73.0±15.2** | **76.3±14.4** | **63.5±15.9** | **61.0±14.1** | **72.6±15.1** | **69.3±17.3** | **66.7±16.0** | **73.7±15.4** | **69.8±14.4** | **67.2±16.8** | **71.3±17.8** | **69.2±19.2** | **72.2±17.0** |

**Infant**

| Method | Avg | GM | WM | Vent | CBM Ctx+WM | Brainstem | Ventral DC | Thal | Caud | Put | Pall | Hipp | Amyg | Acc |
|---|---|---|---|---|---|---|---|---|---|---|---|---|---|---|
| FreeSurfer | 68.8±2.2 | 90.9±4.4 | 89.9±5.5 | 88.3±4.6 | 72.1±7.4 | 82.5±4.0 | 54.8±7.5 | 50.2±6.2 | 57.1±10.0 | 64.4±9.1 | 53.1±12.6 | 67.8±5.2 | 68.2±8.4 | 50.9±8.7 |
| BrainParc | 67.7±4.4 | 84.3±5.8 | 76.9±8.4 | 87.4±6.6 | 59.9±9.8 | 71.1±2.7 | – | 45.8±5.9 | 57.1±10.3 | 77.1±11.5 | 48.4±3.6 | 81.6±7.2 | 62.2±4.6 | 60.9±6.7 |
| SynthSeg | 71.2±2.4 | 88.7±1.1 | 80.4±2.3 | 82.7±4.1 | 54.0±6.2 | 58.3±3.6 | 56.1±7.0 | 68.9±4.5 | 86.4±3.6 | 74.9±3.8 | 74.4±3.5 | 80.0±5.0 | 54.8±6.8 | 65.5±4.7 |
| nnU-Net | 73.8±5.9 | 87.9±7.9 | 89.9±7.7 | 90.1±6.7 | 58.9±15.4 | 79.6±8.9 | 41.3±5.5 | 62.4±7.1 | 84.5±4.2 | 90.2±4.4 | 63.9±12.7 | 72.1±5.0 | 51.3±5.1 | 77.2±6.1 |
| NeuroLS | **93.3±1.1** | **94.5±2.9** | **97.0±1.8** | **95.9±2.9** | **90.5±5.8** | **95.0±2.1** | **89.7±1.6** | **92.7±3.2** | **94.7±2.1** | **97.7±1.4** | **97.1±1.8** | **93.0±1.3** | **83.8±3.5** | **91.1±2.7** |

**Fetal (T2w Atlas)**

| Method | Avg | GM | WM | Vent | CBM Ctx | Brainstem+Ventral DC | Thal | Caud+Acc | Put+Pall | Hipp | Amyg |
|---|---|---|---|---|---|---|---|---|---|---|---|
| FreeSurfer | 60.5±8.0 | 79.8±9.2 | 72.1±6.8 | 74.6±13.7 | 61.1±14.2 | 50.0±13.1 | 49.4±9.4 | **46.7±4.3** | 59.2±14.6 | 65.6±12.3 | 49.5±9.7 |
| SynthSeg | 71.3±3.3 | 91.7±3.3 | 75.2±6.8 | 50.1±9.2 | **88.3±5.7** | 73.0±4.4 | | | 49.6±3.6 | | |
| nnU-Net | 73.0±3.9 | 93.9±2.7 | 73.6±4.6 | **91.0±1.7** | 72.7±7.5 | 58.4±2.3 | 75.1±4.2 | 34.9±3.2 | **73.7±16.9** | 69.3±4.2 | 74.9±9.8 |
| NeuroLS | **77.0±1.8** | **95.1±1.3** | **78.4±3.2** | 89.8±4.2 | 86.0±5.0 | **76.2±3.5** | **79.8±4.2** | 41.4±6.7 | 71.6±11.8 | **74.5±4.5** | **77.0±9.1** |

GM: gray matter; WM: white matter; Vent: ventricles; Hipp: hippocampus; Amyg: amygdala; Caud: caudate; Put: putamen; Pall: pallidum; Thal: thalamus; Acc: accumbens; CBM Ctx: cerebellar cortex; CBM WM: cerebellar white matter; Ventral DC: ventral diencephalon; CBM Ctx+WM: cerebellar cortex and cerebellar white matter; Caud+Acc: caudate and accumbens; Put+Pall: putamen and pallidum.

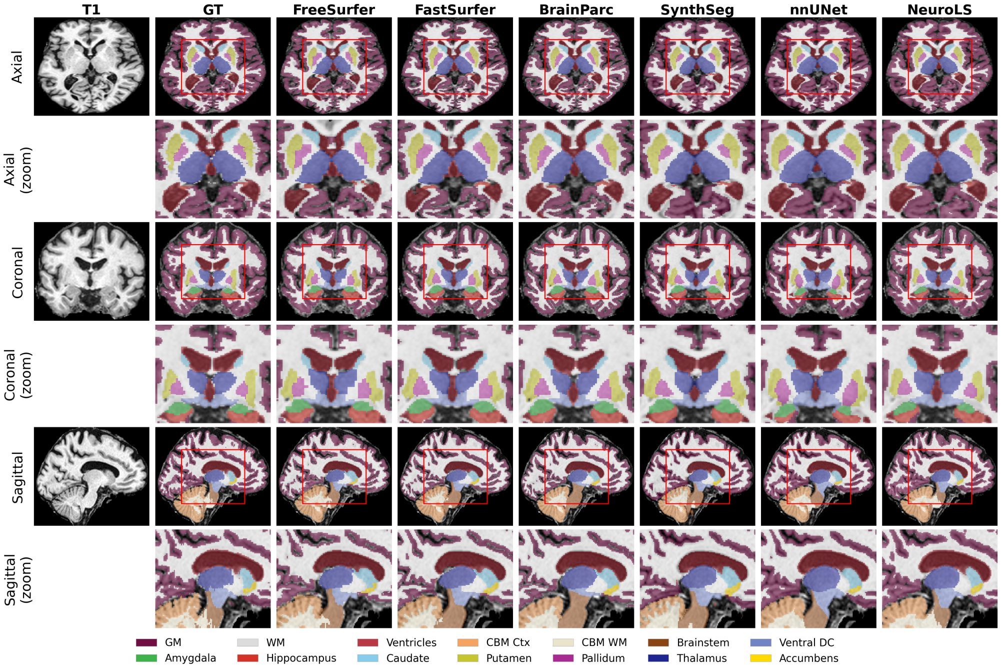


Fig. S8: **Out-domain segmentation visualization in the aging-stage (ADNI) cohort.** Representative axial, coronal, and sagittal views are shown with corresponding center-region zoomed views, comparing ground-truth labels with segmentations from FreeSurfer, FastSurfer, BrainParc, SynthSeg, nnU-Net, and NeuroLS.

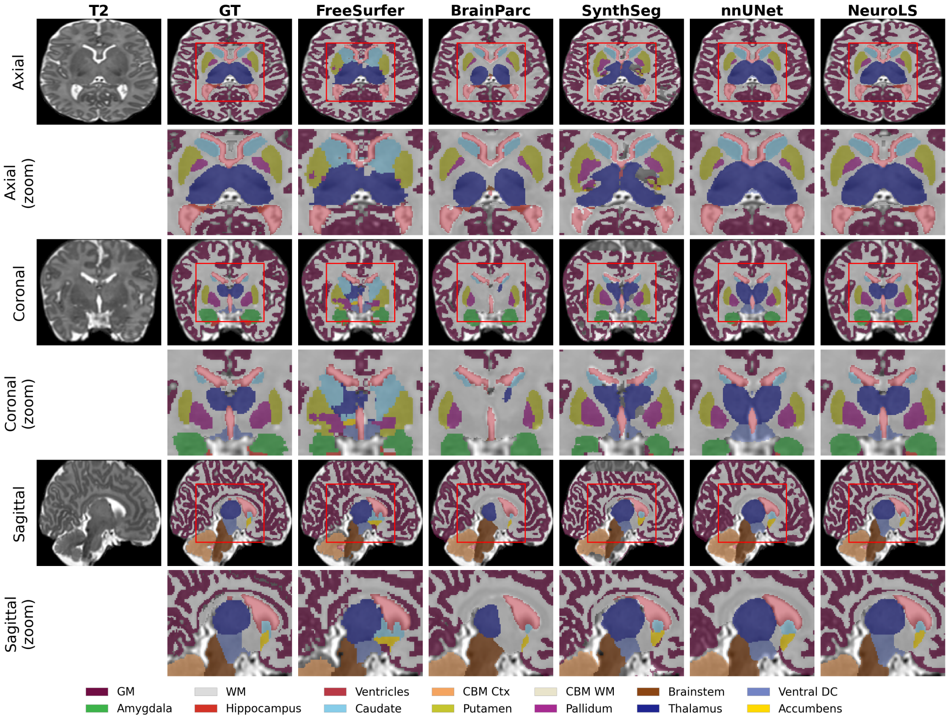


Fig. S9: **Out-domain segmentation visualization in the neonatal-stage (M-CRIB) cohort.** Representative axial, coronal, and sagittal views are shown with corresponding center-region zoomed views, comparing ground-truth labels with segmentations from FreeSurfer, BrainParc, SynthSeg, nnU-Net, and NeuroLS.

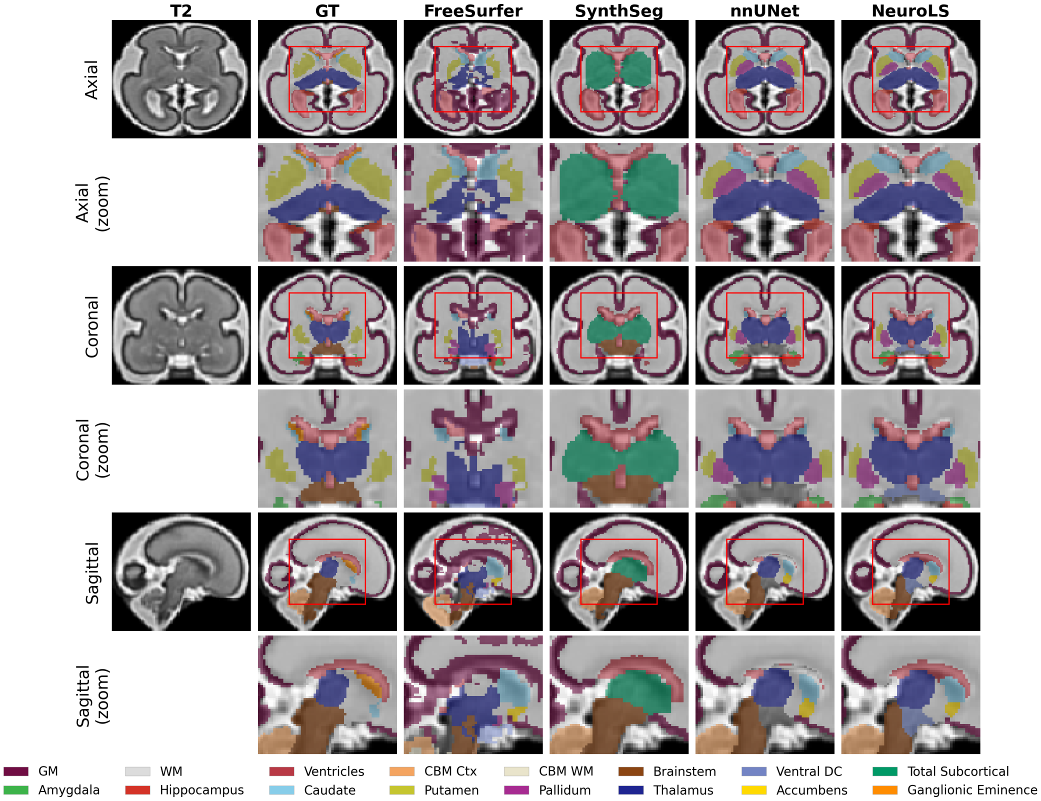


Fig. S10: **Out-domain segmentation visualization in the fetal-stage (CRL-atlas) cohort.** Representative axial, coronal, and sagittal views are shown with corresponding center-region zoomed views, comparing ground-truth labels with segmentations from FreeSurfer, SynthSeg, nnU-Net, and NeuroLS.

### S5. Additional results on normative multimodal brain trajectories

#### S5.1. Additional macrostructural normative centile trajectories and developmental and aging milestones

Additional sex-stratified macrostructural normative centile trajectories are presented in **Extended Data Fig. 4a** for cerebellar gray matter, cerebellar white matter, brainstem, ventral diencephalon, and individual subcortical structures, including the pallidum, putamen, thalamus, caudate, amygdala, hippocampus, and nucleus accumbens. Female and male trajectories are shown in red and blue, respectively, with the median (50th centile) and 99% normative intervals displayed across the lifespan. **Extended Data Fig. 5** summarizes additional developmental and aging milestones for global and subcortical, including the ages corresponding to trajectory maxima, minima, and maximum growth velocity for pooled and sex-specific models.

Additional global structures showed distinct peak timings across the lifespan. Total cerebellar volume peaked during childhood, at approximately 12.0 years, whereas cerebellar gray matter and cerebellar white matter reached their maxima at approximately 10.5 and 21.0 years, respectively. Brainstem volume peaked later, during mid-adulthood, at approximately 36.0 years. Total subcortical gray matter volume reached its maximum during puberty, peaking at approximately 12.1 years in females and 16.1 years in males.

Individual subcortical structures showed heterogeneous peak timings despite the aggregate pubertal peak in total subcortical gray matter volume. Most regions reached their maximum volumes between late childhood and early adulthood. The caudate peaked earliest, at approximately 6.2 years, whereas the thalamus and hippocampus showed later maxima, peaking at approximately 18.3 and 27.3 years, respectively. The relatively late hippocampal peak is consistent with the prolonged postnatal maturation of limbic and memory-related structures.

Sex-specific analyses further showed that subcortical volumes generally peaked approximately 1–5 years earlier in females than in males. The largest sex differences in peak age were observed for the amygdala, which peaked at 10.7 years in females and 15.8 years in males, and the thalamus, which peaked at 15.2 years in females and 20.5 years in males. In contrast to the heterogeneous timing of maximum volume, peak growth velocity was concentrated early in development. Most subcortical structures showed their fastest growth within the first three postnatal months. The thalamus was the only subcortical structure for which peak growth velocity occurred during fetal development, at approximately 33.9 gestational weeks, indicating earlier rapid expansion than that observed in the other subcortical nuclei.

#### S5.2. Additional microstructural normative centile trajectories and developmental and aging milestones

Additional sex-stratified microstructural normative centile trajectories are presented in **Extended Data Fig. 4b** for median white matter fractional anisotropy (FA) and mean diffusivity (MD). Female and male trajectories are shown in red and blue, respectively, with the median trajectory (50th centile) and 99% normative intervals displayed across the lifespan. Extended Data Fig. 5a summarizes the corresponding developmental and aging milestones, including the ages of trajectory maxima, minima, and maximum growth velocity for pooled and sex-specific models. Whereas the main text reports results derived from mean FA and MD, this section presents the corresponding median-based measurements and compares their milestone timings.

Median white matter FA and MD showed complementary non-monotonic trajectories across the lifespan, with milestone timings broadly consistent with the mean-based measurements. Median FA declined during fetal development to a minimum at approximately 30.7 gestational weeks, close to the mean FA minimum at 30.2 gestational weeks, and then increased after birth. Both mean and median FA reached maximum growth velocity at approximately 1.6 postnatal months and peaked at approximately 32.1 years. Median MD showed the opposite pattern, increasing to a fetal maximum at approximately 27.1 gestational weeks, compared with 26.6 gestational weeks for mean MD, and subsequently declining through postnatal development and adulthood. Mean and median MD showed the same timing of maximum growth velocity at approximately 23.6 gestational weeks, whereas their adult minima occurred at approximately 33.4 and 37.3 years, respectively. Median MD then increased modestly during later adulthood and aging.

### S6. Clinical applications of centile scores

This section presents clinical deviation assessments based on sex-specific normative reference centile trajectories (Figs. S13–S19). Individual clinical measurements were projected onto the corresponding normative centile bands to visualize deviations in global structural volumes, subcortical regional volumes, and white-matter FA and MD across the clinical conditions evaluated in this study. Sex-specific coverage percentages of clinical measurements within the 50%, 95%, and 99% normative centile bands, together with median centile scores for each clinical cohort by sex, are provided in **Supplementary Data IV**.

**Ventriculomegaly:** Beyond the ventricular abnormality, deviations in other brain compartments were less uniform and generally smaller in magnitude. For cortical gray matter, most subjects remained within the 95% normative band in both females and males (72.1% and 86.3%, respectively), and the median centile scores were close to the normative median (female: 0.499; male: 0.443), suggesting limited group-level displacement despite abnormalities in a subset of subjects. Cerebral white matter showed a similar pattern, with 83.8% of females and 86.3% of males within the normative band and median centile scores near the expected range (female: 0.380; male: 0.490). In contrast, total subcortical gray matter showed a clearer downward shift, particularly in females, with only 50.4% of females and 71.2% of males remaining within the 95% normative band and median centile scores below the normative median (female: 0.057; male: 0.183). Together, these findings indicate that ventriculomegaly is characterized by a pronounced and highly consistent ventricular enlargement, accompanied by broader but more heterogeneous deviations in surrounding cortical, white-matter, and subcortical compartments.

**Dandy–Walker malformation:** Dandy–Walker malformation (DWM) showed a posterior fossa-dominant deviation profile, with abnormalities most evident in the cerebellum, brainstem, and ventricles. Cerebellar volume showed a moderate shift from the normative distribution, with 56.0% of female subjects and 77.4% of male subjects remaining within the 95% normative centile band and median centile scores of 0.650 and 0.400, respectively. Brainstem measures showed a similar proportion of subjects within the normative band (female: 56.0%; male: 77.4%), but median centile scores remained close to the normative median in both females and males (0.450 for both), indicating heterogeneous rather than strongly directional group-level deviation. In contrast, ventricular volume showed a marked upward shift, with only 32.0% of female subjects and 38.7% of male subjects remaining within the 95% normative band and median centile scores reaching the upper extreme in both groups (0.995 for both), consistent with pronounced ventricular enlargement.

**Chiari II malformation:** Chiari II malformation (Chiari) showed a more distributed deviation profile, with prominent posterior fossa involvement together with broader supratentorial abnormalities. Brainstem measures showed the strongest deviation, with no subjects remaining within the 95% normative band in either females or males and median centile scores at the lower extreme in both groups (0.005 for both). Cerebellar involvement was also evident but sex-dependent, with a lower median centile score in females than males (female: 0.050; male: 0.705), and 28.6% of females and 62.5% of males remaining within the 95% normative band. Ventricular volume showed a marked upward shift, with only 14.3% of females and 25.0% of males remaining within the normative band and median centile scores reaching the upper extreme in both groups (0.995 for both). Beyond the posterior fossa, Chiari II was also associated with reduced cerebral white matter and total subcortical gray matter centile scores, particularly in females, suggesting more widespread disruption of fetal brain development. However, the extremely low brainstem centile scores should be interpreted cautiously, as they may partly reflect ongoing technical challenges in skull stripping and reconstruction in this cohort.

**Hypoxic–ischemic encephalopathy:** Hypoxic–ischemic encephalopathy (HIE) was associated with deviations across multiple tissue compartments, consistent with acquired injury to rapidly developing gray and white matter systems. Ventricular volume showed the clearest upward deviation, with only 31.0% of females and 34.4% of males remaining within the 95% normative band and median centile scores reaching the upper extreme in both groups (0.995 for both). Cerebellar measures also showed a marked downward shift, with 20.0% of females and 28.5% of males within the normative band and low median centile scores in both females and males (female: 0.005; male: 0.016). Cortical gray matter, brainstem, and total subcortical gray matter showed more moderate downward shifts, with approximately 60% of subjects remaining within the normative band, while cerebral white matter was more often within the normative range (female: 75.0%; male: 80.8%) but still showed lower median centile scores, particularly in females (female: 0.332; male: 0.523). Together, these findings suggest that HIE is characterized by ventricular enlargement together with broader but heterogeneous deviations in cerebellar, cortical, subcortical, brainstem, and white-matter compartments.

**Punctate white matter injury:** Punctate white matter injury (PWMI) showed a more white-matter-dominant deviation pattern, together with broader secondary changes in cortical, subcortical, cerebellar, brainstem, and ventricular compartments. Cerebral white matter volume showed an upward shift, with most subjects remaining within the 95% normative band in both females and males (90.9% and 90.5%, respectively), but with high median centile scores in both groups (0.861 for both). Ventricular volume showed the clearest deviation, with median centile scores reaching the upper extreme in both females and males (0.995 for both). In contrast, cortical gray matter and total subcortical gray matter showed downward shifts, with median centile scores of 0.024 and 0.063, respectively, and lower proportions of subjects within the normative band for cortical gray matter (47.1%) and subcortical gray matter (55.9%). Cerebellar and brainstem measures showed milder downward deviations, with median centile scores of 0.167 and 0.133, respectively, while most subjects remained within the normative band. Together, these findings suggest that PWMI is characterized by prominent white-matter and ventricular abnormalities, accompanied by more heterogeneous deviations in gray-matter and posterior fossa compartments.

**High risk autism spectrum disorder:** High risk autism spectrum disorder (ASD) showed the most evident deviation profile among the neurodevelopmental cohorts, although most subjects remained within the 95% normative band across global brain compartments. At the global level, deviations were most apparent in subcortical gray matter and posterior fossa-related measures, with elevated median centile scores for total subcortical gray matter (female: 0.676; male: 0.804), cerebellum (female: 0.784; male: 0.864), and brainstem (female: 0.805; male: 0.855). Cerebral white matter also showed relatively high centile scores, particularly in males (female: 0.737; male: 0.853), whereas cortical gray matter and ventricular measures were closer to the normative median. Within the subcortical regions, high-risk ASD showed regionally selective upward shifts, most prominently in the hippocampus, amygdala, caudate, and pallidum, with median centile scores approaching the upper range, especially in males. In contrast, the accumbens showed lower centile scores, particularly in females (female: 0.115; male: 0.354), indicating that subcortical deviations were not uniform across regions. Similar to global structural measurements, subjects with high-risk ASD generally fell within the 95% normative bands of white-matter FA and MD. Centile scoring revealed a detectable shift in females, with lower mean FA (female: 0.314; male: 0.474) and slightly higher mean MD (female: 0.575; male: 0.508). Together, these findings suggest that high-risk ASD is associated with subtle but detectable enlargement-like deviation patterns in specific global and subcortical compartments, with additional mild white-matter microstructural deviations, providing the strongest neurodevelopmental deviation profile in this analysis. Longitudinal trajectories in this cohort are further examined in the following section to characterize whether these deviations persist, emerge, or normalize across early development.

**Autism spectrum disorder:** In contrast to high-risk ASD, ASD showed largely preserved global macrostructural profiles, with median centile scores close to the normative median across cortical gray matter, cerebral white matter, ventricles, cerebellum, brainstem, and total subcortical gray matter. Global centile scores were generally near 0.5 in both females and males, indicating limited group-level displacement at the whole-compartment level. However, subcortical regional measures showed more selective deviations. The amygdala showed the clearest downward shift, with median centile scores below the normative median in both females and males (female: 0.256; male: 0.332), although most subjects remained within the 95% normative band (female: 80.8%; male: 81.8%). Other subcortical regions, including the caudate, putamen, and accumbens, also showed mildly lower centile scores, whereas the hippocampus remained close to the normative range, with most subjects within the 95% band (female: 93.6%; male: 92.3%). For microstructural measurements, ASD exhibited low coverage percentages within the 95% normative band for mean white-matter FA (female: 83.3%; male: 75.0%), particularly in males. Centile scoring showed moderate decreases in mean FA (female: 0.284; male: 0.303) and increases in mean MD (female: 0.743; male: 0.632). Together, these findings suggest that ASD is characterized by limited global macrostructural deviation, with mild-to-moderate and regionally selective subcortical changes, particularly involving the amygdala, as well as additional deviations in FA and MD.

**Attention-deficit/hyperactivity disorder:** Attention-deficit/hyperactivity disorder (ADHD) showed largely preserved global macrostructural profiles, with only mild downward shifts in selected compartments. Median centile scores for ventricles, cerebellum, brainstem, and total subcortical gray matter were close to the normative median in both females and males, whereas cortical gray matter showed a modestly lower centile score in both groups (female: 0.356; male: 0.377). Cerebral white matter was also near the expected range, particularly in males (female: 0.418; male: 0.481). At the regional subcortical level, deviations were more selective. The amygdala showed the clearest downward shift, with low median centile scores in both females and males (female: 0.170; male: 0.213), although most subjects remained within the 95% normative band (female: 78.2%; male: 82.8%). Additional mild reductions were observed in the hippocampus, putamen, and accumbens, whereas the caudate, pallidum, and thalamus remained closer to the normative median. ADHD further exhibited moderately low coverage percentages within the 95% normative bands for mean white-matter FA (female: 71.7%; male: 67.9%) and MD (female: 77.7%; male: 79.1%), together with mild downward shifts in median centile scores for both measures. Together, these findings suggest that ADHD is associated with limited global macrostructural deviation, with subtle and regionally selective subcortical changes most evident in the amygdala, as well as additional white-matter microstructural deviations.

**Anxiety disorder:** Anxiety disorder (ANX) showed largely preserved global macrostructural profiles, with median centile scores close to the normative median across most brain compartments. Cortical gray matter, cerebral white matter, ventricles, cerebellum, and total subcortical gray matter all showed limited group-level displacement in both females and males, with centile scores generally centered around 0.5. Brainstem measures showed a mild upward shift, particularly in females (female: 0.664; male: 0.587), but this did not indicate a broad deviation pattern across global structures. At the regional subcortical level, the amygdala showed the clearest downward shift, with low median centile scores in both females and males (female: 0.175; male: 0.185), although most subjects remained within the 95% normative band (female: 79.8%; male: 83.5%). Additional mild downward shifts were observed in the accumbens and ventral diencephalon, whereas the pallidum and thalamus showed modestly higher centile scores. ANX further exhibited moderately low coverage percentages within the 95% normative bands for mean white-matter FA (female: 75.0%; male: 69.3%). Centile scoring revealed mild upward shift in mean FA (female: 0.570; male: 0.603) and mild downward shift in MD (female: 0.329; male: 0.410). Together, these findings suggest that ANX is characterized by largely preserved global brain structure, with subtle and regionally selective subcortical alterations, most evident in the amygdala, as well as additional deviations in FA and MD.

**Major depressive disorder:** Major depressive disorder (MDD) showed largely preserved global macrostructural profiles, with median centile scores generally close to the normative median across cortical gray matter, cerebral white matter, cerebellum, brainstem, and total subcortical gray matter. Ventricular volume showed a mild upward shift, particularly in females (female: 0.621; male: 0.544), but this deviation was modest compared with the perinatal cohorts. At the regional subcortical level, most structures remained near the normative median, including the amygdala, caudate, pallidum, accumbens, thalamus, and ventral diencephalon. The hippocampus showed a modest upward shift in females (female: 0.706; male: 0.569), although most subjects remained within the 95% normative band in both females and males (88.2% and 88.0%, respectively). Similarly, the amygdala remained close to the normative median, with most subjects within the 95% normative band (female: 86.8%; male: 92.4%). For microstructural measurements, MDD showed slightly low coverage percentages within the 95% normative bands for mean white-matter FA (female: 84.5%; male: 81.3%) and MD (female: 89.8%; male: 82.5%). Mean FA showed mild upward shifts (female: 0.635; male: 0.647), whereas mean MD exhibited mild downward shifts (female: 0.429; male: 0.314), with the MD shift more evident in males. Together, these findings suggest that MDD is characterized by limited global macrostructural deviation, with only mild and regionally selective subcortical changes, as well as detectable white-matter microstructural deviations, especially in males.

**Early Psychosis:** Early psychosis (EP) showed a broader but still moderate deviation profile across global and subcortical compartments. At the global level, ventricular volume showed an upward shift, particularly in males (female: 0.613; male: 0.743), whereas cerebellar and brainstem measures showed downward deviations, most prominently in the brainstem (female: 0.023; male: 0.009). Cortical gray matter, cerebral white matter, and total subcortical gray matter showed more modest group-level shifts, with median centile scores closer to the normative range. At the regional subcortical level, deviations were more distributed. The hippocampus showed lower centile scores in both females and males (female: 0.328; male: 0.302), although most subjects remained within the 95% normative band (female: 87.2%; male: 81.2%). The pallidum, thalamus, and ventral diencephalon also showed downward shifts, with lower median centile scores particularly in males, while the caudate and putamen showed modestly higher centile scores. Amygdala measures were closer to the normative range, with most subjects remaining within the 95% normative band (female: 89.4%; male: 85.2%). Subjects with EP generally fell within the 95% normative bands for microstructural measurements. Subtle deviations were observed for both mean white-matter FA (female: 0.648; male: 0.513) and MD (female: 0.452; male: 0.590). Together, these findings suggest that early psychosis is associated with subtle but spatially distributed deviations, involving ventricular enlargement together with selective reductions in posterior fossa and subcortical regions, with only subtle additional deviations in white-matter FA and MD.

**Schizophrenia:** Schizophrenia (SCZ) showed a broader but still moderate macrostructural deviation profile, with the most apparent global changes involving cortical gray matter and ventricular volume. Cortical gray matter showed a downward shift in both females and males, with low median centile scores (female: 0.186; male: 0.113), although most subjects remained within the 95% normative band (female: 89.2%; male: 80.0%). Ventricular volume showed a mild upward shift (female: 0.666; male: 0.574), whereas cerebral white matter, cerebellum, and brainstem showed modestly lower centile scores. Total subcortical gray matter remained closer to the normative median, particularly in males (female: 0.421; male: 0.558). At the regional subcortical level, deviations were heterogeneous. The caudate showed a clear upward shift, especially in males (female: 0.682; male: 0.825), although most subjects remained within the 95% normative band (female: 83.8%; male: 80.8%). In contrast, the accumbens showed lower centile scores in both females and males (female: 0.248; male: 0.151), while the amygdala showed a mild downward shift and the hippocampus, putamen, pallidum, and thalamus were closer to the normative range. For microstructural measurements, SCZ showed a clear downward shift in median centile score for mean white-matter FA in males (0.203), with mildly low coverage within the 95% normative band (81.1%). Together, these findings suggest that SCZ is associated with distributed but moderate macrostructural deviations, including lower cortical gray matter, mild ventricular enlargement, and regionally selective subcortical alterations, as well as a more apparent white-matter FA deviation in males.

**Bipolar disorder:** Bipolar disorder showed a broader macrostructural deviation profile than most other psychiatric cohorts, with deviations involving both global and subcortical compartments. At the global level, cortical gray matter showed the clearest downward shift, with low median centile scores in both females and males (female: 0.037; male: 0.073), and a lower proportion of females remaining within the 95% normative band than males (female: 57.1%; male: 78.6%). In contrast, cerebral white matter and ventricular volume showed upward shifts, particularly in males for white matter (female: 0.581; male: 0.725) and in both groups for ventricles (female: 0.680; male: 0.641). Total subcortical gray matter also showed elevated centile scores, especially in males (female: 0.634; male: 0.848), whereas cerebellar and brainstem measures showed mild to moderate downward shifts, particularly in females. At the regional subcortical level, bipolar disorder showed heterogeneous but more evident deviations. The caudate showed a marked upward shift in both females and males (female: 0.957; male: 0.972), with only 57.1% of females and 53.6% of males remaining within the 95% normative band. The hippocampus and thalamus also showed elevated centile scores, particularly in males, whereas the accumbens and ventral diencephalon showed clear downward shifts, most prominently for ventral diencephalon (female: 0.007; male: 0.025). Bipolor disorder further showed a moderate downward shift in median centile score for mean white-matter FA in females (0.282), with mildly low coverage within the 95% normative band in both sexes (female: 81.0%; male: 82.1%). Together, these findings suggest that bipolar disorder is associated with more apparent macrostructural deviations than most psychiatric cohorts, characterized by lower cortical gray matter, mild ventricular enlargement, elevated total subcortical gray matter, and regionally selective subcortical alterations, as well as a moderate white-matter FA deviation in females.

**Epilepsy:** Epilepsy showed a mild but regionally distributed deviation profile, with global macrostructural measures generally remaining close to the normative range. Cortical gray matter, cerebral white matter, ventricles, cerebellum, and brainstem showed only modest shifts in median centile scores, without a strongly directional global pattern. Total subcortical gray matter showed a clearer downward shift in both females and males (female: 0.288; male: 0.354), suggesting more apparent involvement of subcortical regions than global tissue compartments.

At the regional subcortical level, epilepsy was associated with selective lower centile scores across several structures. The amygdala showed the most evident downward deviation (female: 0.210; male: 0.318), with 68.5% of females and 79.9% of males remaining within the 95% normative band. The putamen and pallidum also showed lower centile scores in both sexes, although most subjects remained within the normative band for these regions. Additional mild downward shifts were observed in the hippocampus and caudate, whereas the thalamus was closer to the normative median and the ventral diencephalon showed slightly higher centile scores. Together, these findings suggest that epilepsy is characterized by limited global macrostructural deviation, with more evident but heterogeneous subcortical alterations, particularly involving the amygdala, putamen, and pallidum.

**Alzheimer’s disease and Mild cognitive impairment:** Alzheimer’s disease (AD) showed a widespread deviation profile spanning global structural volumes, subcortical regional volumes, and white-matter FA and MD. At the global level, centile scoring analysis revealed clear downward shifts in gray matter volume (female: 0.126; male: 0.224) and white matter volume (female: 0.105; male: 0.270), together with ventricular enlargement (female: 0.862; male: 0.803). Total subcortical gray matter also showed a pronounced downward shift in both females and males (female: 0.042; male: 0.107). At the regional level, the most prominent deviations involved the hippocampus and amygdala. The hippocampus showed very low median centile scores for both sexes (female: 0.012; male: 0.012), with only 43.8% of female and 46.6% of male subjects remaining within the 95% normative band. The amygdala showed a similar downward shift (female: 0.045; male: 0.038), with 57.1% of female and 59.1% of male subjects remaining within the 95% normative band. Additional downward shifts were observed in the pallidum, putamen, caudate, accumbens, and thalamus. Median centile scores for ventral DC remained closer to the normative median. For microstructural measurements, AD showed pronounced deviations in both mean white-matter FA and MD. Mean FA showed marked downward shifts in both females and males (female: 0.169; male: 0.008), with low coverage within the 95% normative band (female: 66.7%; male: 41.9%). Mean MD showed a strong upward shift (female: 0.804; male: 0.995), with markedly low coverage within the 95% normative band (female: 30.3%; male: 37.2%).

Mild cognitive impairment (MCI) showed a similar but milder deviation profile than AD. At the global level, gray matter volume (female: 0.360; male: 0.433), white matter volume (female: 0.362; male: 0.475), and total subcortical gray matter (female: 0.223; male: 0.285) showed downward shifts, especially in females, whereas ventricular volume showed a moderate upward shift (female: 0.672; male: 0.711). At the regional level, the hippocampus showed the clearest deviation, with low median centile scores in both females and males (female: 0.153; male: 0.171), and low coverage within the 95% normative band (female: 64.9%; male: 67.1%). The amygdala also showed a similar downward shift (female: 0.276; male: 0.336) and similarly low coverage (female: 70.2%; male: 76.3%). Other subcortical regions generally showed milder downward shifts. MCI further exhibited pronounced downward shifts in mean white-matter FA (female: 0.019; male: 0.033), with low coverage within the 95% normative band in both females and males (female: 46.8%; male: 53.0%). Together, these findings indicate that AD and MCI are characterized by broad macrostructural and microstructural deviations, with prominent abnormalities involving medial temporal and limbic structures as well as white-matter microstructural measures. Longitudinal clinical deviation profiles for the AD and MCI cohorts are further described in Section S7.

**Parkinson’s disease:** Parkinson’s disease (PD) showed upward shifts in ventricular volume (female: 0.773; male: 0.625), with most subjects remaining within the 95% normative band (female: 90.9%; male: 85.7%). For microstructural measurements, mean MD showed moderate upward shifts in both females and males (female: 0.691; male: 0.734), with low coverage within the 95% normative band (female: 76.9%; male: 64.3%). Mean FA showed a slight upward shift in males (0.555), accompanied by low coverage within the 95% normative band (71.4%). Together, these findings suggest that PD exhibited detectable deviations involving ventricular volume and white-matter microstructural measures.

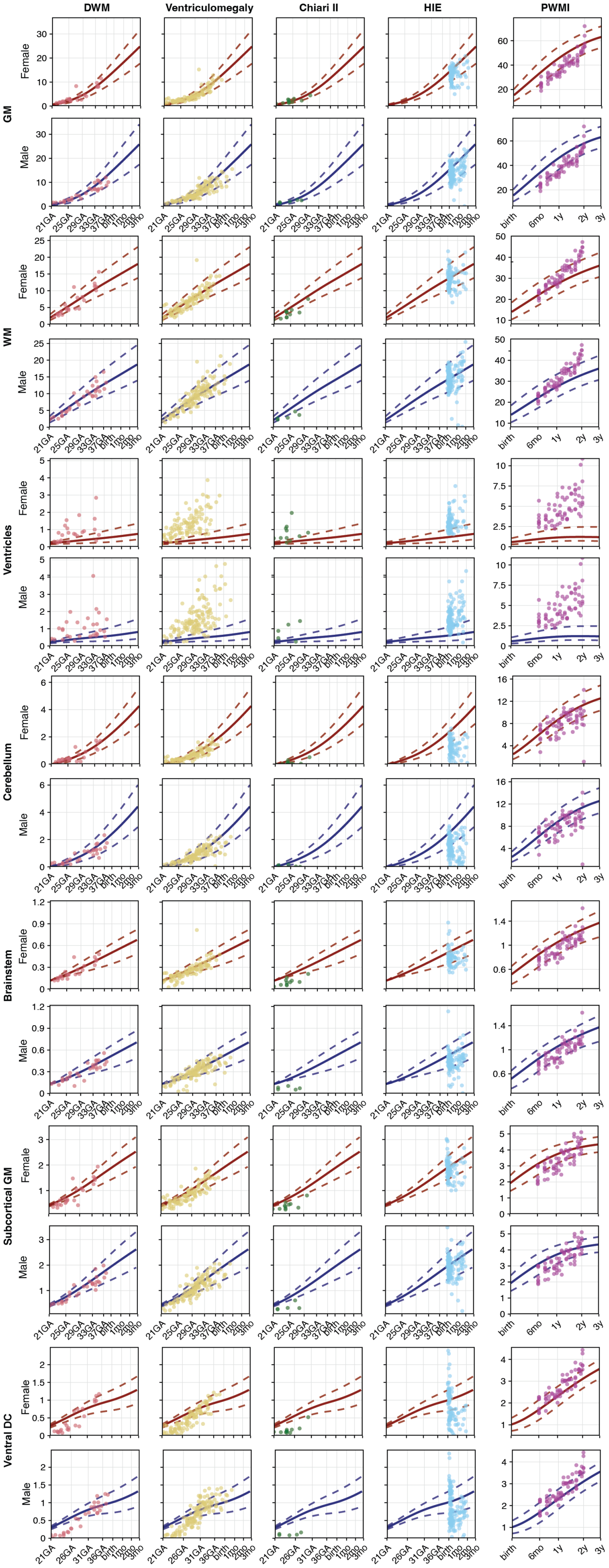

DWM
Ventriculomegaly
Chiari II
HIE
PWMI
GM
Female
30
20
10
0
60
40
20
Male
30
20
10
0
60
40
20
21GA 25GA 29GA 33GA 37GA birth 1mo 2mo 3mo
birth 6mo 1y 2y 3y
WM
Female
25
20
15
10
5
0
50
40
30
20
10
Male
25
20
15
10
5
0
50
40
30
20
10
21GA 25GA 29GA 33GA 37GA birth 1mo 2mo 3mo
birth 6mo 1y 2y 3y
Ventricles
Female
5
4
3
2
1
0
10
7.5
5
2.5
0
Male
5
4
3
2
1
0
10
7.5
5
2.5
0
21GA 25GA 29GA 33GA 37GA birth 1mo 2mo 3mo
birth 6mo 1y 2y 3y
Cerebellum
Female
6
4
2
0
16
12
8
4
Male
6
4
2
0
16
12
8
4
21GA 25GA 29GA 33GA 37GA birth 1mo 2mo 3mo
birth 6mo 1y 2y 3y
Brainstem
Female
1.2
0.9
0.6
0.3
0
1.4
1
0.6
Male
1.2
0.9
0.6
0.3
0
1.4
1
0.6
21GA 25GA 29GA 33GA 37GA birth 1mo 2mo 3mo
birth 6mo 1y 2y 3y
Subcortical GM
Female
3
2
1
5
4
3
2
1
0
Male
3
2
1
5
4
3
2
1
0
21GA 25GA 29GA 33GA 37GA birth 1mo 2mo 3mo
birth 6mo 1y 2y 3y
Ventral DC
Female
2
1.5
1
0.5
0
4
3
2
1
Male
2
1.5
1
0.5
0
4
3
2
1
21GA 26GA 31GA 36GA birth 1mo 2mo 3mo
birth 6mo 1y 2y 3y

Fig. S11: **Perinatal clinical assessment of global brain and deep gray matter structural deviations using sex-specific normative reference trajectories.** Individual clinical scans from Dandy–Walker malformation (DWM), ventriculomegaly, Chiari II malformation (Chiari II), Hypoxic–ischemic encephalopathy (HIE), and punctate white matter injury (PWMI) cohorts are projected onto normative trajectories for global brain structural measures, including gray matter, white matter, ventricles, cerebellum, brainstem, and subcortical gray matter, together with ventral diencephalon (ventral DC) as an additional deep gray matter structure. Red curves indicate females and blue curves indicate males; solid lines represent the median normative trajectory, and dashed lines indicate the 99% normative centile range.

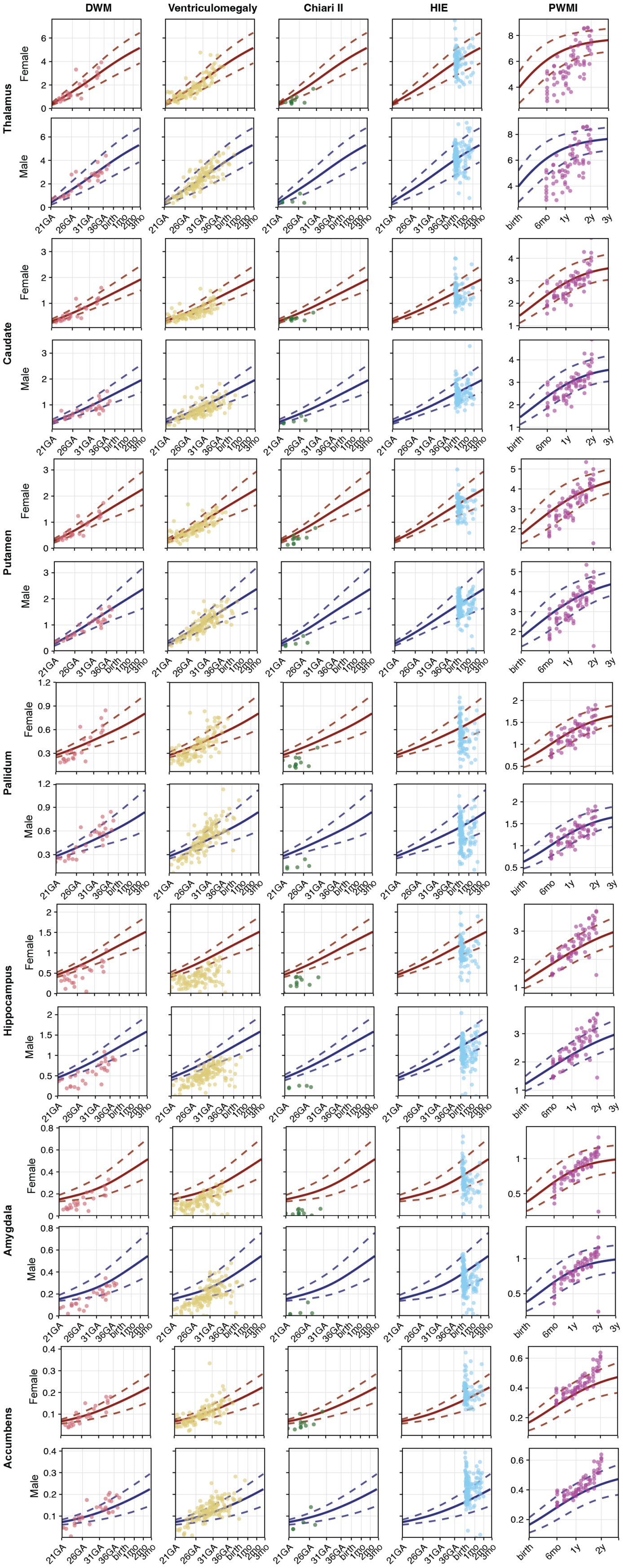

DWM
Ventriculomegaly
Chiari II
HIE
PWMI
Thalamus
Female
0 2 4 6
4 6 8
Male
0 2 4 6
4 6 8
21GA 26GA 31GA 36GA birth 1mo 2mo 3mo
birth 6mo 1y 2y 3y
Caudate
Female
1 2 3
1 2 3 4
Male
1 2 3
1 2 3 4
21GA 26GA 31GA 36GA birth 1mo 2mo 3mo
birth 6mo 1y 2y 3y
Putamen
Female
0 1 2 3
2 3 4 5
Male
0 1 2 3
2 3 4 5
21GA 26GA 31GA 36GA birth 1mo 2mo 3mo
birth 6mo 1y 2y 3y
Pallidum
Female
0.3 0.6 0.9 1.2
0.5 1 1.5 2
Male
0.3 0.6 0.9 1.2
0.5 1 1.5 2
21GA 26GA 31GA 36GA birth 1mo 2mo 3mo
birth 6mo 1y 2y 3y
Hippocampus
Female
0 0.5 1 1.5 2
1 2 3
Male
0 0.5 1 1.5 2
1 2 3
21GA 26GA 31GA 36GA birth 1mo 2mo 3mo
birth 6mo 1y 2y 3y
Amygdala
Female
0 0.2 0.4 0.6 0.8
0.5 1
Male
0 0.2 0.4 0.6 0.8
0.5 1
21GA 26GA 31GA 36GA birth 1mo 2mo 3mo
birth 6mo 1y 2y 3y
Accumbens
Female
0.1 0.2 0.3 0.4
0.2 0.4 0.6
Male
0.1 0.2 0.3 0.4
0.2 0.4 0.6
21GA 26GA 31GA 36GA birth 1mo 2mo 3mo
birth 6mo 1y 2y

Fig. S12: **Perinatal clinical assessment of subcortical deviations using sex-specific normative reference trajectories.** Individual clinical scans from Dandy–Walker malformation (DWM), ventriculomegaly, Chiari II malformation (Chiari II), hypoxic–ischemic encephalopathy (HIE), and punctate white matter injury (PWMI) cohorts are projected onto normative trajectories for subcortical regional volumes, including the thalamus, caudate, putamen, pallidum, hippocampus, amygdala, and accumbens. Red curves indicate females and blue curves indicate males; solid lines represent the median normative trajectory, and dashed lines indicate the 99% normative centile range.

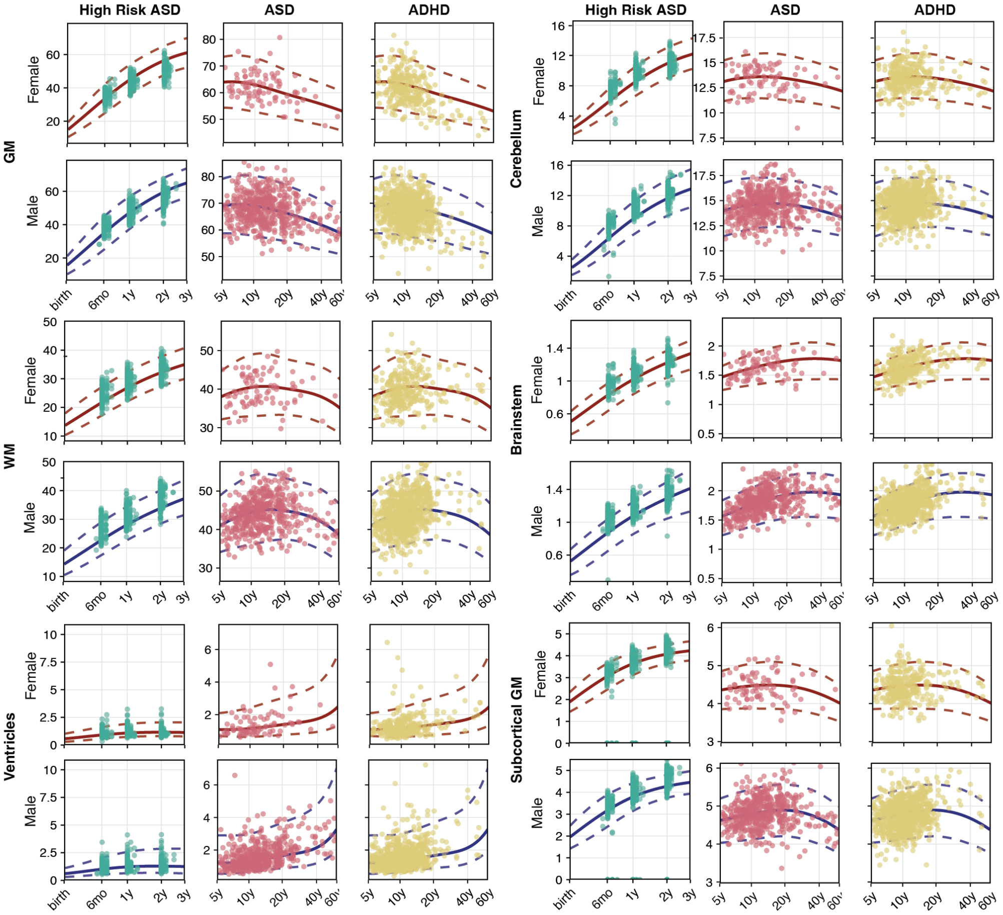



Fig. S13: **Neurodevelopmental, psychiatric, and neurological clinical assessment of global brain structural deviations using sex-specific normative reference trajectories.** Individual clinical scans from High-risk Autism Spectrum Disease (ASD), ASD, and Attention-Deficit/Hyperactivity Disorder (ADHD) cohorts are projected onto normative trajectories for global brain structural measures, including gray matter, white matter, ventricles, cerebellum, brainstem, and total subcortical gray matter. Red curves indicate females and blue curves indicate males; solid lines represent the median normative trajectory, and dashed lines indicate the 99% normative centile range.

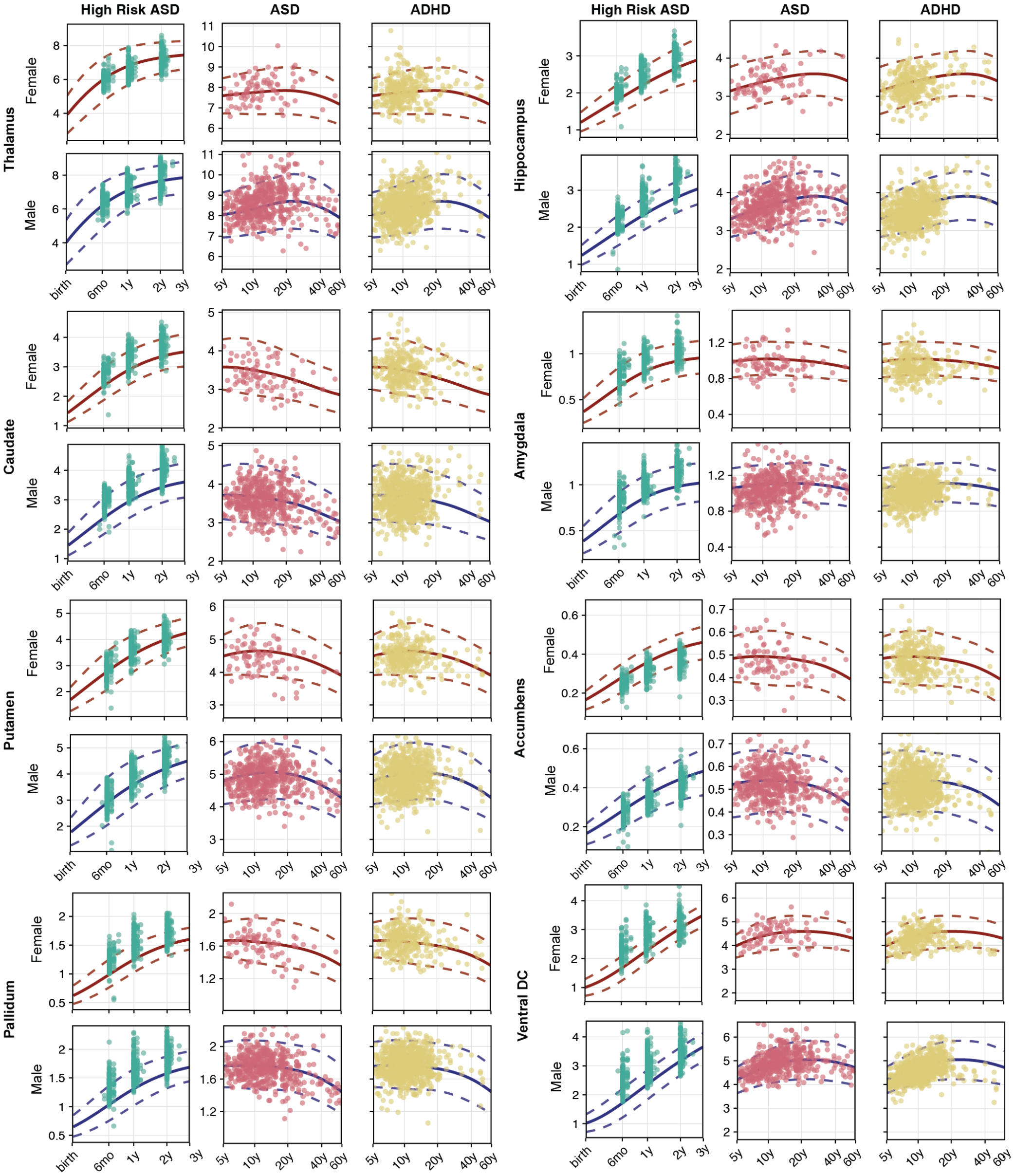



Fig. S14: **Neurodevelopmental, psychiatric, and neurological clinical assessment of subcortical and deep gray matter structural deviations using sex-specific normative reference trajectories.** Individual clinical scans from High-risk Autism Spectrum Disease (ASD), ASD, and Attention-Deficit/Hyperactivity Disorder (ADHD) cohorts are projected onto normative trajectories for subcortical regional volumes, including thalamus, caudate, putamen, pallidum, hippocampus, amygdala, and accumbens, together with ventral diencephalon (ventral DC) as an additional deep gray matter structure. Red curves indicate females and blue curves indicate males; solid lines represent the median normative trajectory, and dashed lines indicate the 99% normative centile range.

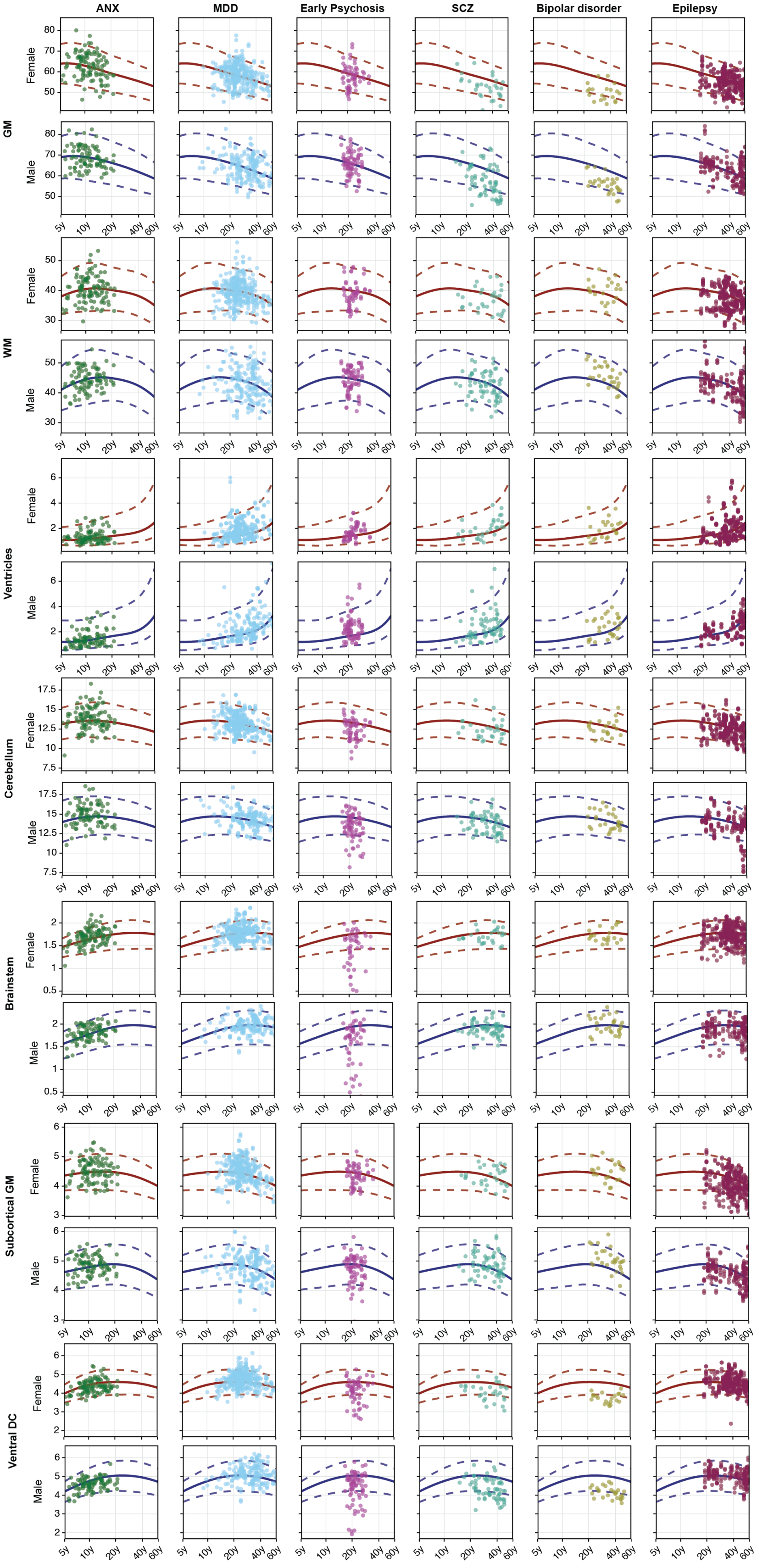

ANX
MDD
Early Psychosis
SCZ
Bipolar disorder
Epilepsy
GM
Female
80
70
60
50
Male
80
70
60
50
5y 10y 20y 40y 60y
WM
Female
50
40
30
Male
50
40
30
5y 10y 20y 40y 60y
Ventricles
Female
6
4
2
Male
6
4
2
5y 10y 20y 40y 60y
Cerebellum
Female
17.5
15
12.5
10
7.5
Male
17.5
15
12.5
10
7.5
5y 10y 20y 40y 60y
Brainstem
Female
2
1.5
1
0.5
Male
2
1.5
1
0.5
5y 10y 20y 40y 60y
Subcortical GM
Female
6
5
4
3
Male
6
5
4
3
5y 10y 20y 40y 60y
Ventral DC
Female
6
5
4
3
2
Male
6
5
4
3
2
5y 10y 20y 40y 60y

Fig. S15: **Neurodevelopmental, psychiatric, and neurological clinical assessment of global brain and deep gray matter structural deviations using sex-specific normative reference trajectories.** Individual clinical scans from anxiety disorder (ANX), major depressive disorder (MDD), early psychosis, schizophrenia, bipolar disorder, and epilepsy cohorts are projected onto normative trajectories for global brain structural measures, including gray matter, white matter, ventricles, cerebellum, brainstem, and subcortical gray matter, together with ventral diencephalon (ventral DC) as an additional deep gray matter structure. Red curves indicate females and blue curves indicate males; solid lines represent the median normative trajectory, and dashed lines indicate the 99% normative centile range.

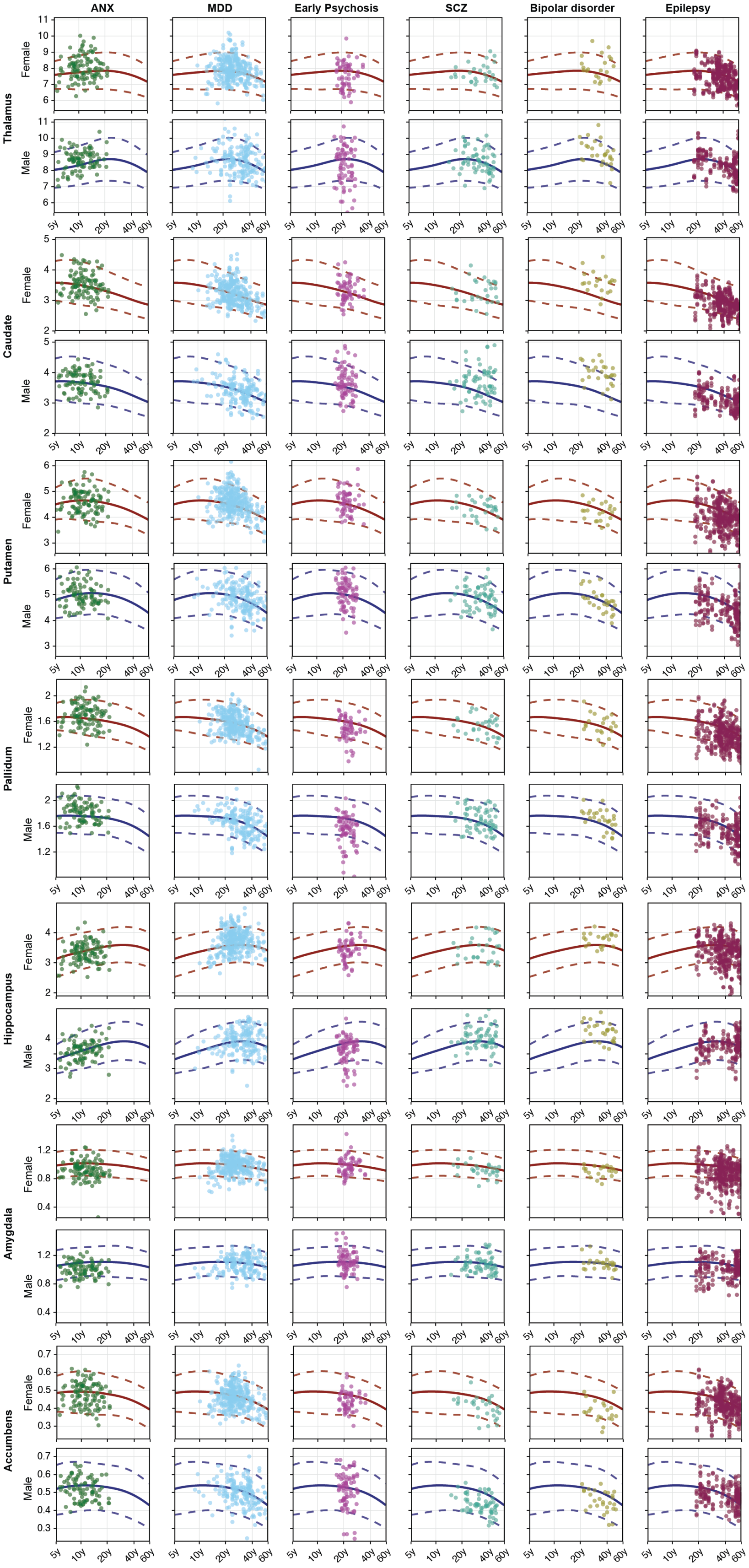


ANX
MDD
Early Psychosis
SCZ
Bipolar disorder
Epilepsy
Thalamus
Female
11
10
9
8
7
6
Male
11
10
9
8
7
6
5y 10y 20y 40y 60y
Caudate
Female
5
4
3
2
Male
5
4
3
2
5y 10y 20y 40y 60y
Putamen
Female
6
5
4
3
Male
6
5
4
3
5y 10y 20y 40y 60y
Pallidum
Female
2
1.6
1.2
Male
2
1.6
1.2
5y 10y 20y 40y 60y
Hippocampus
Female
4
3
2
Male
4
3
2
5y 10y 20y 40y 60y
Amygdala
Female
1.2
0.8
0.4
Male
1.2
0.8
0.4
5y 10y 20y 40y 60y
Accumbens
Female
0.7
0.6
0.5
0.4
0.3
Male
0.7
0.6
0.5
0.4
0.3
5y 10y 20y 40y 60y

Fig. S16: **Neurodevelopmental, psychiatric, and neurological clinical assessment of subcortical deviations using sex-specific normative reference trajectories.** Individual clinical scans from anxiety disorder (ANX), major depressive disorder (MDD), early psychosis, schizophrenia, bipolar disorder, and epilepsy cohorts are projected onto normative trajectories for subcortical regional volumes, including the thalamus, caudate, putamen, pallidum, hippocampus, amygdala, and accumbens. Red curves indicate females and blue curves indicate males; solid lines represent the median normative trajectory, and dashed lines indicate the 99% normative centile range.

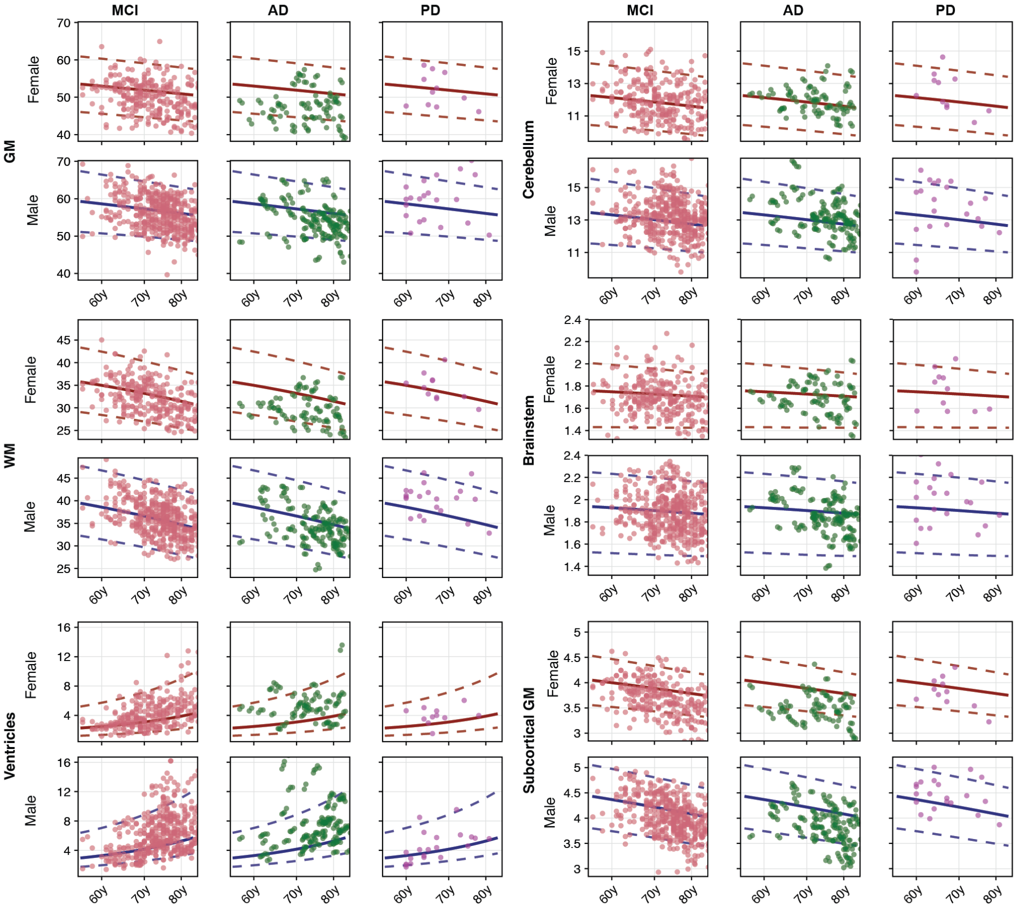


Fig. S17: **Neurodegenerative clinical assessment of global brain structural deviations using sex-specific normative reference trajectories.** Individual clinical scans from Alzheimer’s disease (AD), Mild cognitive impairment (MCI) , and Parkinson’s disease (PD) cohorts are projected onto normative trajectories for global brain structural measures, including gray matter, white matter, ventricles, cerebellum, brainstem, and total subcortical gray matter. Red curves indicate females and blue curves indicate males; solid lines represent the median normative trajectory, and dashed lines indicate the 99% normative centile range.

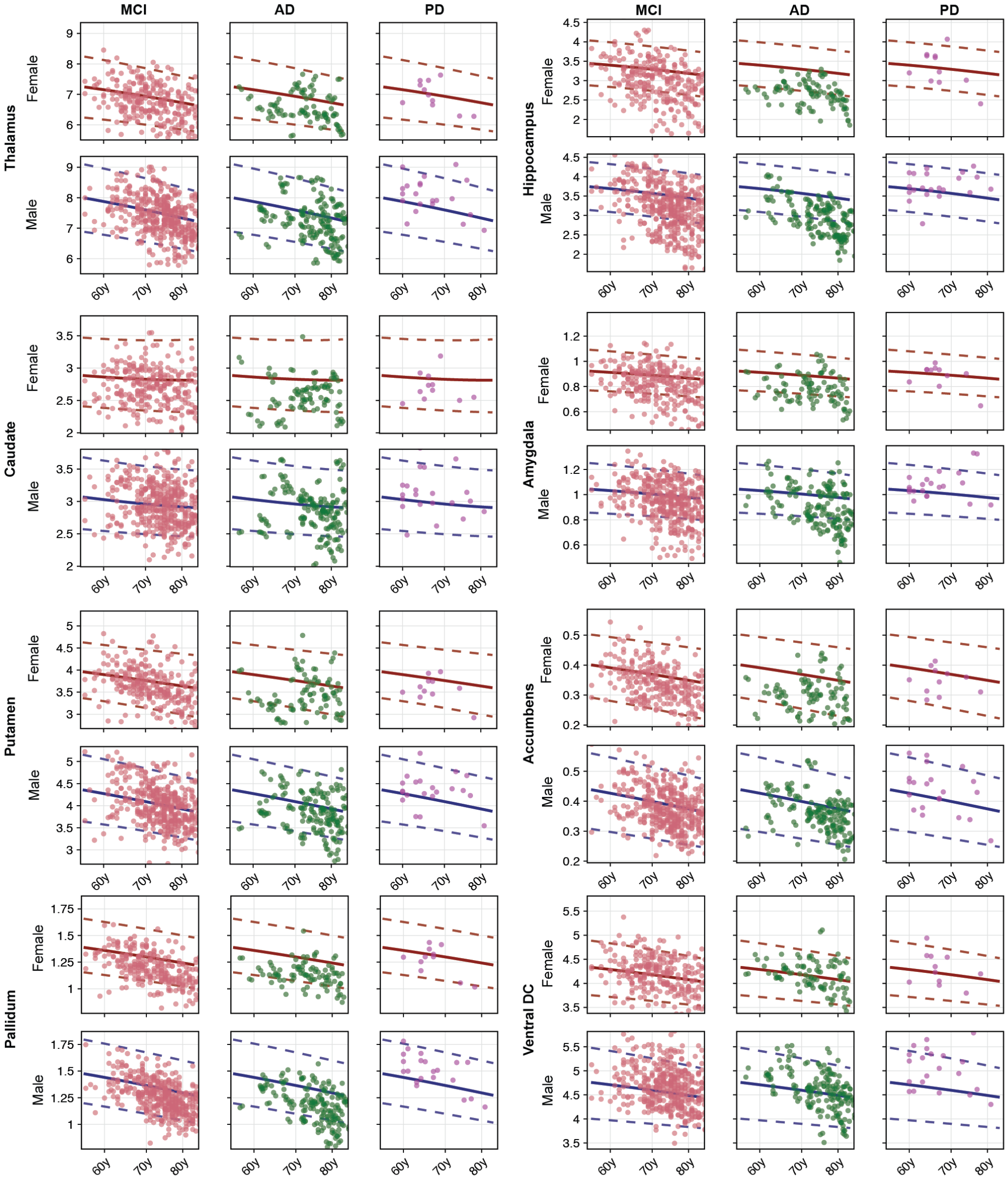


Fig. S18: **Neurodegenerative clinical assessment of subcortical and deep gray matter structural deviations using sex-specific normative reference trajectories.** Individual clinical scans from Alzheimer's disease (AD), Mild cognitive impairment (MCI) , and Parkinson's disease (PD) cohorts are projected onto normative trajectories for subcortical regional volumes, including thalamus, caudate, putamen, pallidum, hippocampus, amygdala, and accumbens, together with ventral diencephalon (ventral DC) as an additional deep gray matter structure. Red curves indicate females and blue curves indicate males; solid lines represent the median normative trajectory, and dashed lines indicate the 99% normative centile range.

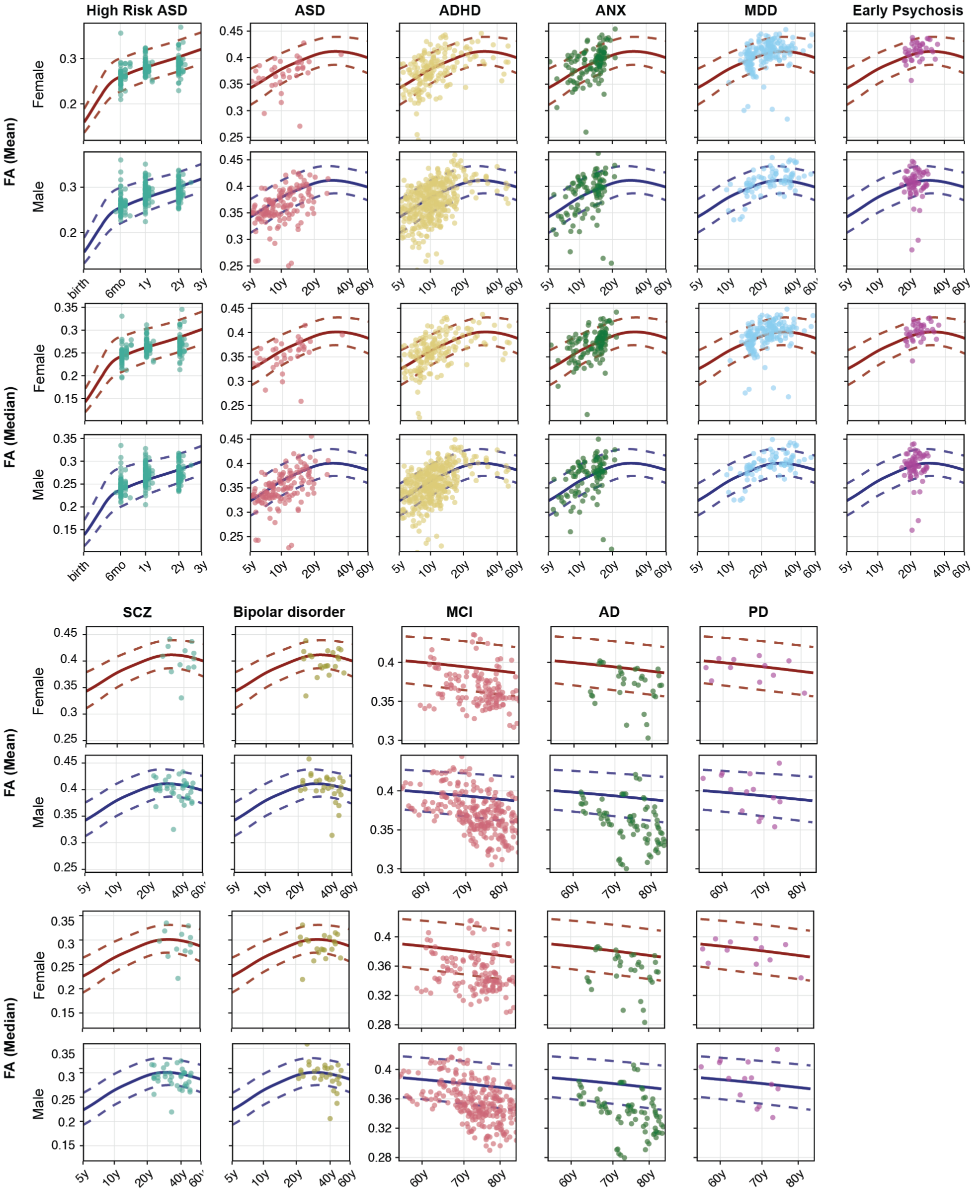


Fig. S19: **Clinical assessment of white-matter microstructural deviations using sex-specific normative reference trajectories.** Individual clinical scans from High-risk Autism Spectrum Disease (ASD), ASD, and Attention-Deficit/Hyperactivity Disorder (ADHD), anxiety disorder (ANX), major depressive disorder (MDD), early psychosis, schizophrenia, bipolar disorder, Alzheimer’s disease (AD), Mild cognitive impairment (MCI) , and Parkinson’s disease (PD) cohorts are projected onto normative trajectories for white-matter fractional anisotropy (FA), using both mean and median summary measures. Red curves indicate females and blue curves indicate males; solid lines represent the median normative trajectory, and dashed lines indicate the 99% normative centile range.

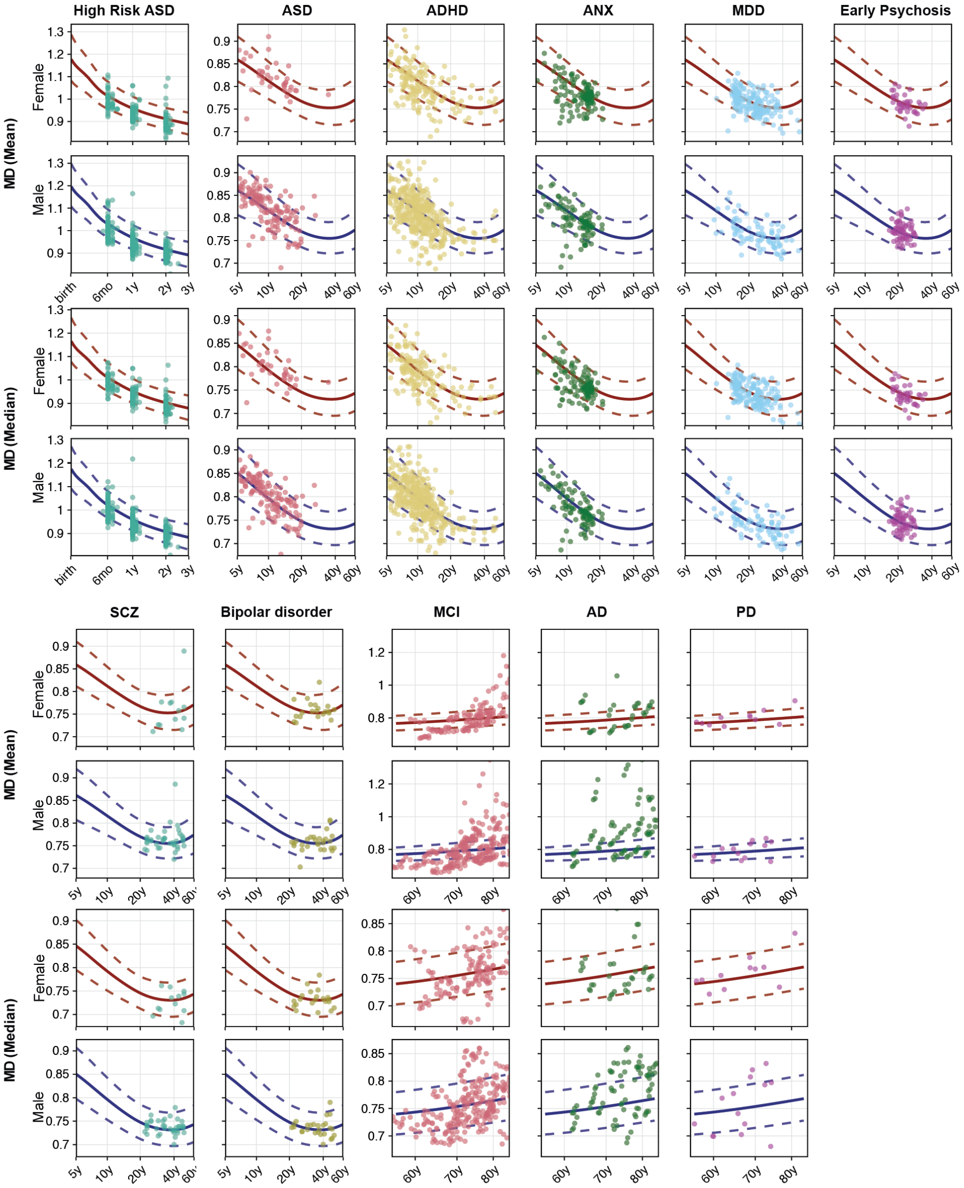


Fig. S20: **Clinical assessment of white-matter microstructural deviations using sex-specific normative reference trajectories.** Individual clinical scans from High-risk Autism Spectrum Disease (ASD), ASD, and Attention-Deficit/Hyperactivity Disorder (ADHD), anxiety disorder (ANX), major depressive disorder (MDD), early psychosis, schizophrenia, bipolar disorder, Alzheimer's disease (AD), Mild cognitive impairment (MCI) , and Parkinson's disease (PD) cohorts are projected onto normative trajectories for white-matter mean diffusivity (MD), using both mean and median summary measures. Red curves indicate females and blue curves indicate males; solid lines represent the median normative trajectory, and dashed lines indicate the 99% normative centile range.

### S7. Additional longitudinal clinical deviation profiles

Additional longitudinal macrostructural profiles in the high-risk ASD cohort are shown for cerebellar and ventricular volumes. For cerebellar volume, pattern I included 108 participants whose measurements remained largely within the 95% normative interval across visits, whereas pattern II included 57 participants with persistently elevated measurements, with at least two visits falling above the upper normative boundary. Both patterns showed age-related increases with slopes broadly similar to the normative trajectory, suggesting a persistent upward shift rather than a clearly different developmental rate.

For ventricular volume, pattern I included 141 participants whose measurements remained largely within the 95% normative interval, whereas pattern II included 24 participants with persistently elevated measurements, including at least two visits above the upper normative boundary. As with cerebellar volume, the longitudinal slopes of the two patterns did not differ visibly from the normative trajectory. These profiles therefore illustrate normative-like and persistently elevated courses without clear evidence of accelerated or decelerated growth. The patterns are descriptive and were not derived using a clustering algorithm or formal subgroup classification. Raw measurementThese patterns are presented as descriptive examples and subject-level longitudinal centile scores are provided in **Supplementary Data V**.

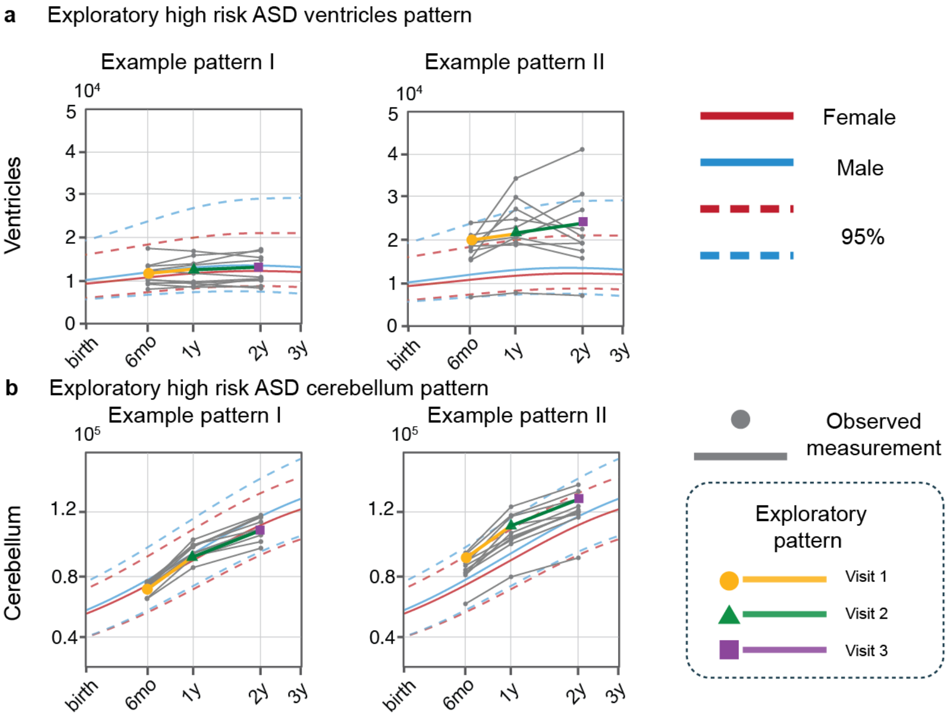


Fig. S21: **Exploratory longitudinal macrostructural and diffusion-derived profiles in high-risk ASD relative to normative lifespan trajectories.** Longitudinal MRI measurements from the high-risk ASD cohort at approximately 6 months, 1 year, and 2 years are shown relative to age- and sex-specific normative trajectories. a), Ventricles b) Cerebellum volume illustrates two example courses: one broadly following the normative trajectory and another following a broadly parallel course at consistently higher values. These profiles are descriptive examples; no clustering algorithm or statistical subgroup classification was applied. Gray points and connecting lines show observed subject-level longitudinal measurements. Colored lines highlight the selected profiles; orange circles, green triangles, and purple squares denote visits 1-–3, respectively. Solid red and blue lines show female and male median normative trajectories, respectively, and dashed lines show the corresponding 95% normative intervals.

### Acknowledgments


Research using Human Connectome Project for Early Psychosis (HCP-EP) data reported in this publication was supported by the National Institute of Mental Health of the National Institutes of Health under Award Number U01MH109977. The HCP-EP 1.1 Release data used in this report came from DOI: 10.15154/1522899.
